# Return On Investment for Immunization Against 17 Antigens in 117 Low- And Middle-Income Countries, 2021 -2030

**DOI:** 10.64898/2026.12.18.26370675

**Authors:** Salin Sriudomporn, Haijun Zhang, Bryan Patenaude

## Abstract

Building on the 94 countries and 10 antigens covered under the original Decade of Vaccines Economics Return-on-Investment (DOVE-ROI) framework, we estimated the return-on-investment, costs, and economic benefits of immunization programs across 117 low-and middle-income countries from 2021 to 2030, covering 17 antigens and including both routine and supplemental immunization activities (SIA). Economic benefits were measured using cost-of-illness (COI) and value of statistical life (VSL) approaches. Total program costs are estimated at $62.73 billion over the decade and are projected to rise with population growth, expanding coverage, and a broader vaccine portfolio, while economic benefits increase steadily as more cases and deaths are averted. Under the COI approach, benefits reach $1,993.44 billion and every dollar invested returns $30.78. Under the VSL approach, benefits reach $7,319.14 billion with an ROI of $115.67. Measles remains the largest single contributor to the economic benefits. The results provide updated and expanded evidence for decision makers and donors to support sustained financing, long-term planning, and resource mobilization for immunization programs and maintaining targeted coverage will be vital to realizing these estimated health and economic benefits.

## Introduction

As we move beyond the “Decade of Vaccines” (2011–2020) and reach the midpoint of the immunization agenda 2030 (IA2030), it’s clear that vaccines continue to play a vital role in improving population health and generating economic value worldwide. Despite this, global vaccination has faced setbacks since the COVID-19 global pandemic in 2020, yet the introduction and scale-up of newer vaccines has continued across many countries, and coverage of these vaccines has continued to expand. The previous Decade of Vaccines Economics - Return on Investment (DOVE-ROI) study by Sim and Watts et al. (2020)^1^, which relied on data from before the COVID-19 pandemic, highlighted the significant economic benefits of immunization programs against 10 antigens, globally. Based on a cost-of-illness methodological approach to valuing economic benefits of vaccination across 94 low- and middle-income countries (LMICs), the study estimated that every dollar invested in immunization generated economic returns of $26.10 between 2011 to 2020 and was forecasted to generate a return of $19.80 from 2021 to 2030 (in 2018 USD).^1^ Under the value-of-statistical-life approach, the prior study estimated substantially higher returns of 51.0 from 2011 to 2020 and 52.2 from 2021 to 2030 (in 2018 USD). ^1^ These findings demonstrated the substantial returns associated with immunization investments and contributed to the broader recognition of vaccines as not only one of the most effective public health interventions but also a driver of economic development and reduced household impoverishment.

Since the publication of the DOVE-ROI study, the global immunization landscape has evolved considerably. Building upon DOVE-ROI methodology, our updated analysis adds 8 additional antigens and covers an additional 23 countries to evaluate the ROI of immunization programs across 17 antigens and 117 low-and-middle income countries, from 2021 to 2030. The updated analysis includes 74 Gavi-eligible (current and former Gavi-eligible) countries (including Syria), of which 56 are currently supported by Gavi as of 2026 (Appendix 1). By expanding both the geographic scope and the set of vaccine portfolio considered in the analysis, this study provides a more comprehensive assessment of the economic value of immunization in these settings. The analysis also incorporates the most up-to-date epidemiological, demographic, coverage, and cost data available, ensuring that all estimates reflect the current state of empirical evidence.

## Study Data and Methods

### Model Scope

The scope of model includes 117 countries (74 Gavi-supported countries, 12 countries eligible for PAHO and 31 non-Gavi and non-PAHO supported) across six WHO regions. (Appendix 1). ROI estimates include 17 antigens - Cholera (OCV), Diphtheria, Tetanus, Pertussis (DTP), Hepatitis B (Hep B), Haemophilus influenzae type B (Hib), Human papillomavirus (HPV), Japanese encephalitis (JE), Malaria, Measles, Meningococcal conjugate serotype A (Men A), Meningitis CWYX conjugate (Men CWYX), Pneumococcal conjugate (PCV), Rotavirus, Rubella, Typhoid conjugate (TCV), Yellow Fever (YF). The antigens, modeling teams, and delivery strategies included in the expanded DOVE models are listed in Appendix 2.

Our economic benefits models estimate the financial impact of vaccines between 2021-2030 using 2 different approaches - a cost-of-illness averted (COI) approach, and value of statistical life (VSL) approach. Our methods and data sources were reviewed and validated by an expert advisory group (Appendix 3). All costs and economic benefits are presented in 2025 US dollars.

### Economic Benefits: COI Approach

Our COI model updates input parameters to utilize the most recent estimates of cases and deaths averted, generated by modeling teams within the Vaccine Impact Modeling Consortium (VIMC) (Appendix 2). ^2^ Four antigens (Hib, JE, PCV and Rotavirus) use model estimates from 2019. Malaria antigens use 2024 model estimates, while the other 11 antigens utilize 2025 estimates. DTP (diphtheria-tetanus-pertussis) impact estimates are drawn from WHO, Department of Immunization, Vaccines and Biologicals (IVB)^3^

The COI approach consists of both direct and indirect costs. Direct costs include medical costs related to treatment and non-medical costs such as transportation to and from a health facility. Indirect costs include short-term opportunity costs for caregiver time spent caring for sick children in the form of foregone caregiver wages as well as long-term indirect costs attributable to the impacted children related to loss of productivity due to premature death or disability. To estimate direct medical treatment costs averted, we calculated costs based on the proportion of cases that would have sought care at health facilities, using recent country-specific care-seeking rates from the Demographic and Health Surveys (DHS)^4^. Outpatient and inpatient services, facility levels, and rural versus urban settings were accounted for using hospital admission rates and WHO-CHOICE country- and level-specific facility costs^5^, with length of stay incorporated for inpatient care^6–11^. Medication and diagnostic costs for inpatient visits were estimated as a proportion of facility fees at 25%^12^, and all treatment costs were discounted at 3% from disease onset to the year of vaccination, assuming constant costs over 2021–2030. A diagrammatic depiction of treatment cost calculation is provided in Appendix 4. Antigen-specific disability and disease pathway can be found in Appendix 5. Transportation costs are the cost of roundtrip transportation to a health facility. We multiplied the country specific average cost per trip to a healthcare facility^13^ by number of care-seeking cases^14–18^. Transportation costs are discounted at a rate of 3% and are assumed to be the same for inpatient and outpatient cases. Caregiver wages lost were calculated by multiplying the country-specific minimum wage^19,20^, a shadow price for potentially unpaid household labor, by the number of estimated days lost due to care seeking, which varies by antigen. For outpatient cases, we estimated that caregivers would lose 50% of one day’s wages. For inpatient cases, caregiver wages lost is estimated by multiplying the daily minimum wage by the antigen and country-specific length of stay. ^2^

Productivity losses averted from disability and premature death were estimated using a human capital approach^21^. Productivity losses due to premature death were calculated for working-age population (age 15–64), discounted at 3%, using 2024 GDP^22^ per capita and adjusted for survival to age 15^23^, with lifetime values discounted back to the year of vaccination. Consistent with our previous estimates, productivity losses due to disability were estimated similarly and adjusted using antigen and syndrome-specific disability weights from the 2021 Global Burden of Disease (GBD) study^24^. To account for the value of labor in the informal sector^25^, as well as unpaid and volunteer work, our models apply a labor force participation rate of 100% for all countries. Applying a 100% labor force participation rate for all countries likely overestimates productivity-based benefits, since actual participation is below this level in most setting.

### Economic Benefits: VSL Approach

We also utilized an alternative VSL approach to estimate the broader economic benefit of mortality reductions attributable to vaccination. VSL is derived from survey-derived estimates of an individuals’ willingness to pay for small reductions in mortality risk, which are averaged over a population and scaled to a 100% reduction to estimate the value of saving one “statistical” life. ^26,27^ We applied the value-transfer method outlined in the *Reference Case Guidelines for Benefit-Cost Analysis in Global Health and Development.* ^26^ This method adjusts a VSL from high-income setting to a lower income setting using the ratio of GDP per capita between the target and reference countries, raised to the income elasticity of the value of reducing mortality risk.

Following the guideline^26^, we used a U.S. VSL equal to 160 times U.S. GDP per capita, based on 2024 GDP per capita of $83,662.60, giving a reference VSL of approximately $13.4 million. Each country’s VSL was then calculated as this reference value multiplied by the ratio of its GDP per capita to U.S. GDP per capita, raised to the income elasticity. To prevent the VSL estimates to fall below the value of a person’s expected future earnings in very low-income settings, we applied a floor of 20 times a country’s own GDP per capita and took each country’s VSL as the higher of the transferred value and this floor. GDP per capita for both the target and reference countries was drawn from long-term growth forecasts modeled by the Institute for Health Metrics and Evaluation (IHME)^28^, so that values reflect projected income growth over time. Total benefits were obtained by multiplying each country-year VSL by the corresponding deaths averted and discounting to the start of the analysis period at 3%.

To assess the sensitivity of the VSL-based estimates to key assumptions, we conducted scenario analyses varying two parameters. First, we varied the income elasticity by applying a low value of 1.0 and a base value of 1.5. A lower elasticity raises the relative VSL in lower-income settings, while a higher elasticity concentrates more of the estimated value in higher-income countries. Second, we specified an alternative baseline VSL-to-income ratio of 100 relative to the average income among OECD countries, in place of the U.S.-based ratio of 160 used in the main analysis. Crossing the two elasticity values with the two baseline ratios yielded four scenarios (base_e1.5_r160, base_e1.5_r100, lowElas_e1.0_r160, and lowElas_e1.0_r100).

### Immunization Program Costing

Immunization program costs for routine immunization and supplementary immunization activities (SIA) are divided into two main components: vaccine costs (procurement, injection supplies, and freight) and immunization delivery costs, which include labor, cold chain and storage, transportation, capital costs, and other recurrent program costs (Appendix 6). Demand forecasts were generated separately for routine immunization vaccine and SIAs based on the size of target population^23^, vaccine coverage rate, recommended doses (Appendix 7), wastage rate^29^, and buffer stock rate^30^. Both routine and campaign vaccination coverage estimates were obtained from Gaythorpe et al. 2026^2^. These estimates align with coverage estimates from WUENIC (2023 release), SAGE recommendations, and stakeholder feedback.^31^ Only 2021-2022 reflects observed coverage and program activity, while 2023-2030 is based on Gaythorpe et al. 2026’s forecast which includes vaccine introductions across all eligible countries with each introduction and its associated catch-up campaign modeled in a single year. ^2^

In this updated model, wastage is now calculated based a proportion of doses that are actually administered^31^. Additionally, we also adjusted the buffer stock calculation. For routine immunization, buffer stock was applied incrementally (25% of total demand in the year of introduction and only to incremental demand in subsequent years) while no buffer stock was applied to SIAs. Vaccine prices were obtained from Gavi V21.1 (weighted-average prices) for 73 countries, PAHO Revolving Fund^32^, and UNICEF vaccine pricing data^33^ for non-Gavi, non-PAHO countries, with future prices assumed constant due to forecasting uncertainty. To estimate total vaccine costs, we multiplied number of doses by vaccine price per dose, including injection supplies and freight, for each vaccine, country and year.

Immunization delivery costs were calculated by multiplying doses administered by delivery cost per dose, separately for routine immunization and SIAs. Routine delivery costs were derived from country-specific data from comprehensive multi-year plans (cMYPs)^34^, the Immunization Delivery Cost Catalogue (IDCC)^35^, and, where unavailable, standardized estimates from Portnoy et al. (2020)^36^ or imputed values from Sim et al. (2020)^37^. (Appendix 8) SIA delivery costs were estimated using data from the IDCC^35^, a systematic review^38^, and budgeted estimates from country proposals submitted to Gavi, with average vaccine-specific delivery costs applied uniformly across countries. (Appendix 9)

### Return-on-Investment (ROI)

We estimated the ROI for both COI and VSL approach. The ROI is calculated by dividing the net benefits (benefits minus costs) by costs for each antigen. Estimates of economic benefits and costs were aligned by country, antigen, delivery strategy, and year.

### Cost-to-Impact Ratio

To evaluate the cost-to-impact ratio of each antigen, we calculated the cost per death averted and cost per DALY averted. We estimate how much was spent to prevent one death due to each vaccine-preventable disease by dividing the total program cost of each vaccine by the estimated number of deaths averted modeled by VIMC. 2, ^39^ We also estimated the cost required to avert one disability-adjusted life year (DALY), by dividing the total program cost of each vaccine by the estimated DALYs averted modeled by VIMC. ^2, 39^ See Appendix 10 for DTP DALY’s calculation.

## Results

The total cost of the immunization programs across the 17 antigens across all 117 countries is estimated at $62.73 billion in 2021-2030. Gavi-supported countries account for 74.61% of all countries. Vaccine costs make up the larger share of the total costs at 53.42% and of those 77.92% are Gavi-supported countries. Delivery is accounted for the remaining at 46.58% (Exhibit 1). At the antigen level, the PCV is estimated to have the highest cost among all antigens at 19.57% of the total, or $12.28 billion, followed by rotavirus at 11.51% or $7.22 billion and measles at 11.24% or $7.05 billion (Exhibit 2). Over 2021–2030, immunization across the 117 LMICs is estimated to cost $1,347.44 per death averted and $23.44 per DALY averted. These figures vary across the country group, ranges from $1,164.46 in Gavi-supported countries to $2,270.72 in non-Gavi and non-PAHO countries and $4,635.21 in PAHO countries. Additionally, cost per DALY follows the same pattern, from $20.28 in Gavi-supported countries to $39.84 and $70.45, respectively (Exhibit 1).

**Exhibit 1.** Economic benefits and immunization program costs (in billion 2025USD), return on investment (ROI) and per-unit cost, across 17 antigens, 2021-2030 [Economic benefits and immunization program costs (in billion 2025USD), return on investment (ROI) and per-unit cost, across 17 antigens, 2021-2030], Source/Notes: SOURCE [Authors’ analysis].

|  |  |  | **Gavi Countries** | **PAHO Countries** | **Non-Gavi and Non-PAHO Countries** | **All Countries** |
|  |  |  | **(n = 74)** | **(n = 12)** | **(n = 31)** | **(n = 117)** |
|  |  |  | **2021-2030** | **2021-2030** | **2021-2030** | **2021-2030** |
|---|---|---|---|---|---|---|
| **Cost** | Vaccine Cost |  | \$26.11B | \$1.71B | \$5.69B | \$33.51B |
|  | Delivery Cost |  | \$20.69B | \$1.17B | \$7.36B | \$29.22B |
|  | **Total Cost of Immunization Program** |  | **\$46.80B** | **\$2.89B** | **\$13.05B** | **\$62.73B** |
|  | Cost per Death |  | \$1,164.46 | \$4,635.21 | \$2,270.72 | \$1,347.44 |
|  | Cost per DALY |  | \$20.28 | \$70.45 | \$39.84 | \$23.44 |
| **Benefits** | **COI** | Treatment costs | \$20.73B | \$1.68B | \$14.38B | \$36.80B |
|  |  | Transportation costs | \$2.00B | \$0.06B | \$0.43B | \$2.49B |
|  |  | Caregiver wages lost | \$3.11B | \$0.47B | \$0.87B | \$4.46B |
|  |  | Productivity loss due to disability | \$371.61B | \$16.85B | \$169.06B | \$557.52B |
|  |  | Productivity loss due to death | \$915.52B | \$64.68B | \$411.97B | \$1392.17B |
|  |  | **Total COI** | **\$1312.97B** | **\$83.75B** | **\$596.71B** | **\$1993.44B** |
|  |  | Net Benefit COI | \$1266.18B | \$80.86B | \$583.66B | \$1930.71B |
|  |  | **ROI COI** | **\$27.06** | **\$28.01** | **\$44.73** | **\$30.78** |
|  |  | COI per Death | \$32,672.03 | \$134,462.51 | \$103,836.08 | \$42,818.01 |
|  |  | COI per DALY | \$569.03 | \$2,043.65 | \$1,821.80 | \$744.96 |
|  | **VSL** | **Total VSL Benefits** | **\$2724.32B** | **\$253.92B** | **\$4340.90B** | **\$7319.14B** |
|  |  | Net Benefit VSL | \$2677.53B | \$251.03B | \$4327.85B | \$7256.40B |
|  |  | **ROI VSL** | **\$57.22** | **\$86.95** | **\$331.66** | **\$115.67** |
|  |  | VSL per Death | \$67,792.02 | \$407,673.91 | \$755,373.81 | \$157,211.31 |
|  |  | VSL per DALY | \$1,180.70 | \$6,196.10 | \$13,253.01 | \$2,735.21 |

**Exhibit 2.**
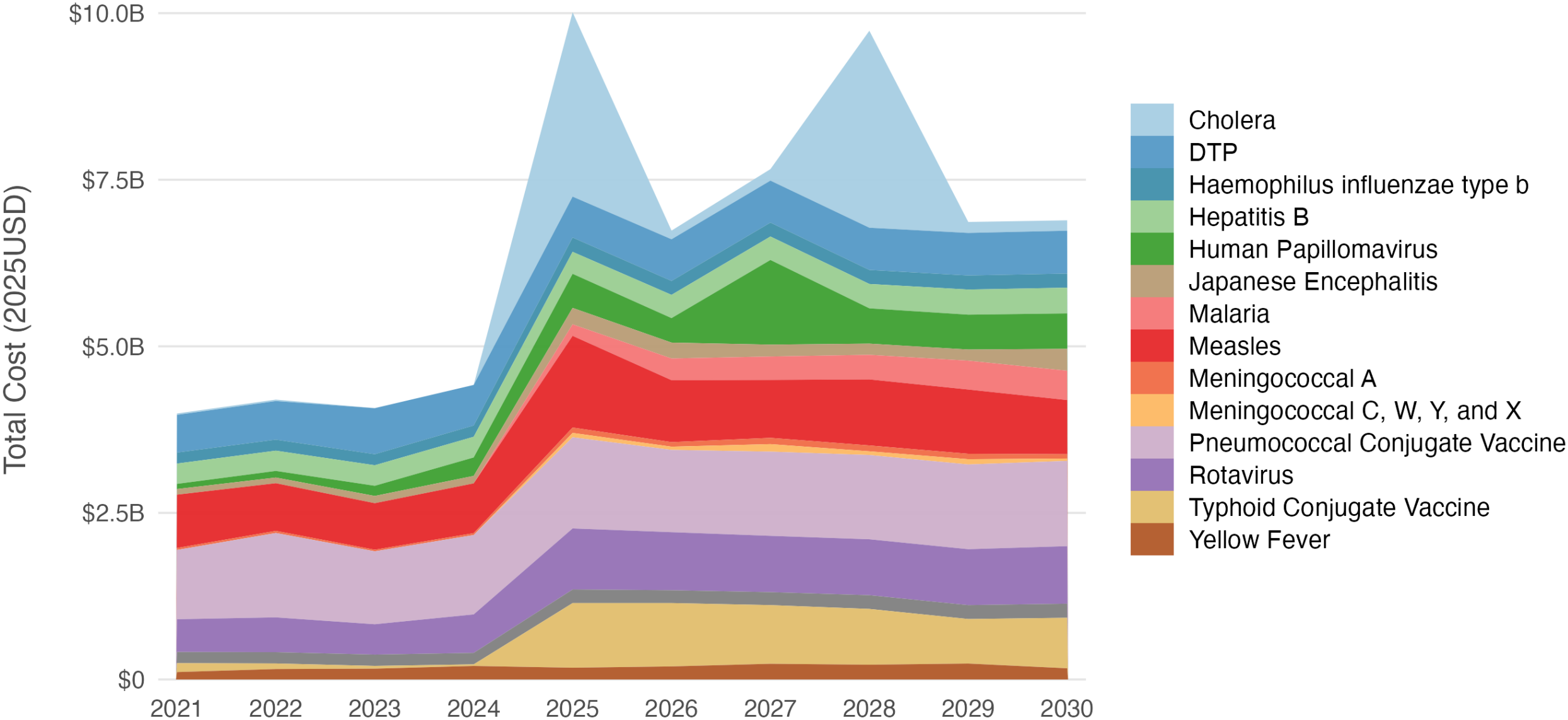
Total immunization program costing by year (in billion USD) among 117 low-and-middle income countries, by antigen, 2021-2030

Under the COI approach, the total economic benefits of all vaccines analyzed in 117 low-and-middle income countries was projected to exceed $1,993.44 billion. The majority of this benefit falls in non-Gavi and non-PAHO countries, at 29.93% or $596.71 billion, followed by Gavi-supported countries at 65.86% ($1,312.97 billion) and PAHO countries at 4.20% ($83.75 billion). Productivity loss due to death and disability are the largest drivers of the economic benefits, comprising 69.84% and 27.97% of total COI averted, respectively. Short-term costs (treatment, transportation, and lost caregiver wages) comprise of the remaining 2.19%. Of the short-term costs, treatment costs are the primary source of costs averted by vaccines, making up approximately 84.11% of short-term costs averted and 1.85% of the total (Exhibit 1).

For ROI, every dollar invested yields an estimated 30.78 under the COI approach across all 117 countries for all 17 antigens, ranging from 27.06 among Gavi-supported countries on average to 28.01 in PAHO countries and 44.73 in non-Gavi and non-PAHO countries (Exhibit 1). The corresponding net benefit is $1,930.71 billion overall and $1,266.18 billion in Gavi-supported countries (Exhibit 1). At the antigen level, the measles is estimated to avert the highest cost of illness, at 48.83% of total COI averted, followed by DTP vaccine at 32.97% and Pneumococcal Conjugate Vaccine at 5.53% (Exhibit 3). Results for current Gavi Eligible countries can be found in Appendix 11

**Exhibit 3.**
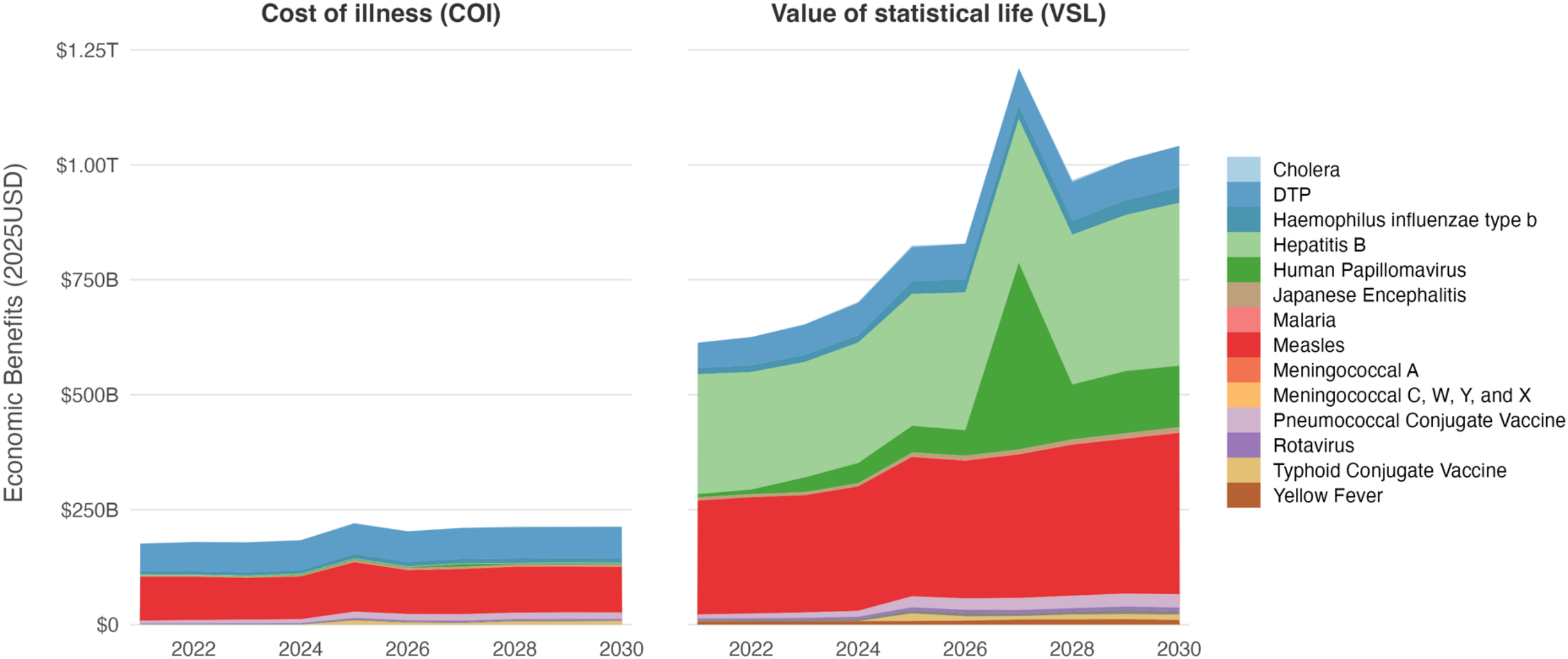
Total cost-of-illness (COI) averted by year (in billion USD) among 117 low-and-middle income countries, by antigen, 2021-2030

Under the VSL approach, the estimated ROI across the 117 countries ranged from 77.35 (base elasticity, 100 times U.S. GDP per capita) to 445.57 (low elasticity, 160 times U.S. GDP per capita), confirming that the economic case for immunization holds across plausible assumptions about how mortality is valued and discounted (Results in Appendix 12). Under the base case scenario (income elasticity is at 1.5- and 160-times U.S. GDP per capita), the total economic benefits is estimated at 3.67 times the COI or $7,319.14 billion over the same period. As VSL calculation scales with income, benefits concentrate even more heavily in non-Gavi and non-PAHO countries, at 59.31% of the total VSL benefit ($4,340.90 billion), compared with 37.22% for Gavi-supported countries ($2,724.32 billion) and 3.47% for PAHO countries ($253.92 billion). The ROI rises also 115.67 per dollar across all 117 countries, 57.22 in Gavi countries, 86.95 in PAHO countries, and 331.66 in non-Gavi and non-PAHO countries. (Exhibit 1).

At the antigen level, the measles vaccine delivers the largest VSL benefit at 35.15% of the total at $2,572.32 billion, followed by Hepatitis B at 35.05% at $2,563.86 billion, and HPV at 11.39% ($833.47 billion). Hepatitis B also shows the highest ROI using VSL method at 755.84 per dollar, followed by measles at 363.91 and followed by HPV at 191.09 per dollar spent.

The OCV and MenC,W,Y, and X are the only antigens with marginally positive VSL returns, at $0.31 and $0.19, respectively (Detailed results for each antigen are reported in Appendix 13). OCV also has the highest cost per death averted at $66,666.12, followed by MenC,W,Y, and X at $20,965.86 and malaria at $11,854.56, while measles is the most efficient at $341.39 per death, with hepatitis B close behind at $409.98. On a per-DALY basis, OCV again ranks highest at $1,607.51, followed by MenC,W,Y, and X at $328.24 and rotavirus at $206.14, while the measles vaccine remains the most cost-effective at approximately $5.15 per DALY (Appendix 13).

Exhibit 4 presents economic benefits, costs, ROI, and cost per DALY over the period 2021–2030.

**Exhibit 4.**
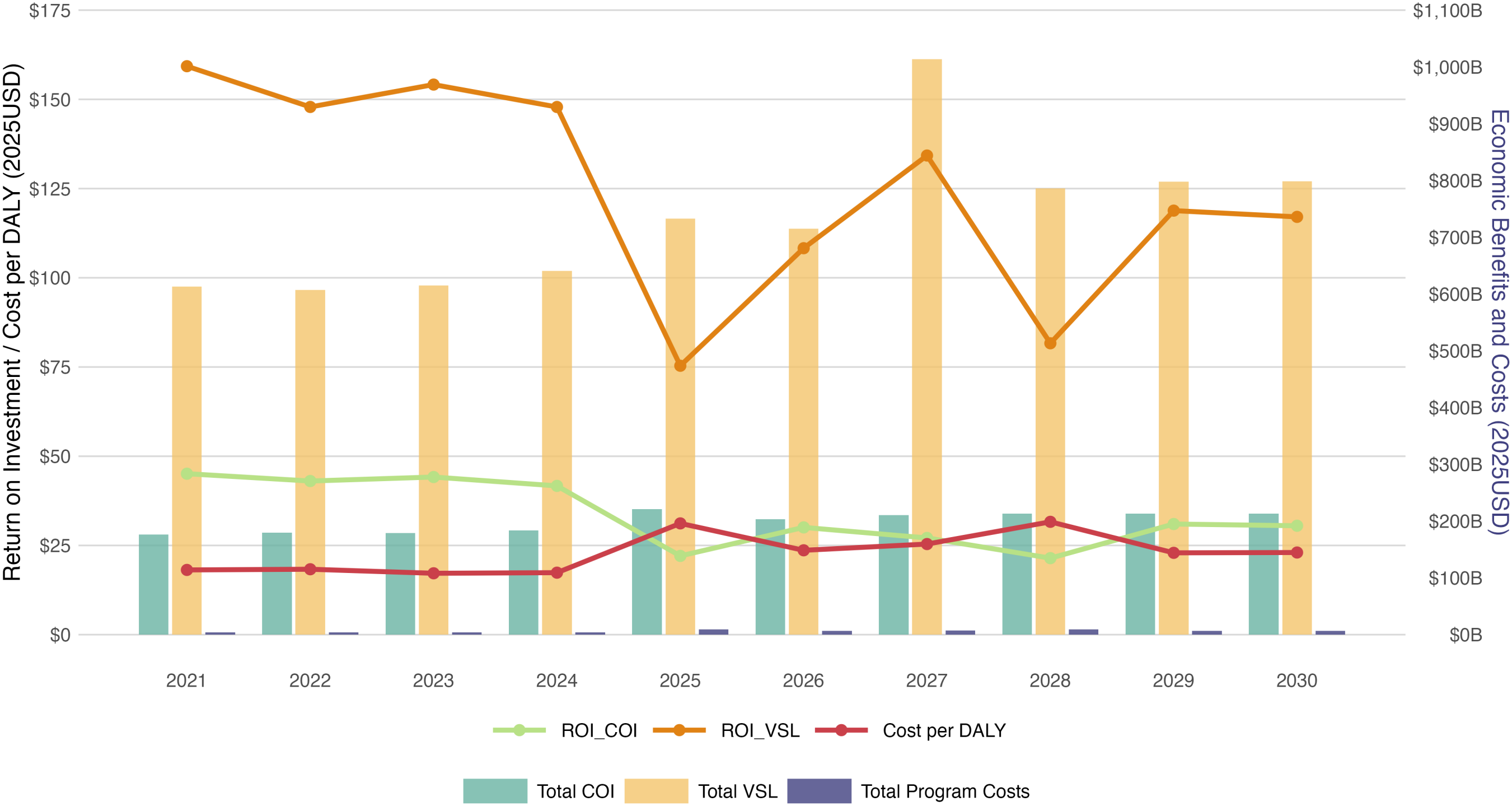
Total Immunization Program Costing, COI, ROI and Cost per DALY across 17 antigens among 117 low-and-middle income countries, by year, 2021-2030

## Discussion

From 2021 to 2030, total immunization program costs in this analysis show a gradual upward trend, driven by growth in routine immunization doses associated with population growth, improvements in vaccine coverage, and the continued introduction of newer vaccines across countries. Furthermore, total cost-of-illness averted from vaccines also increase steadily throughout the decade. As more cases, and deaths are prevented each year, cumulative economic benefits also increase. This overall pattern is consistent with previous study by Sim and Watts et al.^1^ which showed that expanding immunization programs lead to both higher costs and larger economic gains over time.

This updated analysis further demonstrates that immunization programs across LMICs continue to generate substantial economic returns, with the overall ROI for 2021-2030 exceeding the previous study and estimates for Gavi-supported countries remaining about equivalent to previous estimates, despite the expanded antigen portfolio. To compare directly with Sim and Watts et al.^1^, we converted our estimates in the same price year, 2018 USD. In 2018 USD, immunization across the 117 countries yields a return on investment of $24.0 under the cost-of-illness approach and $90.2 under the value-of-statistical-life approach over 2021–2030, both higher than the prior study’s estimates of $19.8 (COI) and $52.2 (VSL) for the same period. These differences reflect the broader country and antigen coverage, updated health-impact and coverage inputs, and methodological refinements. When solely comparing 74 Gavi-supported countries only (Syria added), the ROI across these countries was $21.1 under the COI approach and $44.6 under the VSL approach for 2021–2030, compared with the prior study’s estimates of $20.6 (COI) and $53.7 (VSL). The COI-based return is essentially unchanged, while the VSL-based ROI is lower. This likely reflects the broader antigen portfolio in the present analysis: several of the eight newly added antigens (for example, malaria, oral cholera, and the meningococcal vaccines) carry relatively high costs but avert deaths concentrated in the lowest-income settings, where the income-based VSL assigned to each averted death is small. Therefore, these antigens add more costs to the program than to VSL benefits, resulting in the overall lower in VSL return. However, the COI based approach is less sensitive to income and therefore, less affected.

Several factors likely contribute to this upward trend in the overall results. First, the expansion of geographic scope and inclusion of 8 additional antigens have broadened the portfolio of the health gains captured in the model. Second, the updated VIMC health benefits and coverage forecast as well as demographic projections better reflect the current immunization program performance and expected scale-up. Lastly, the methodological refinements such as buffer stock and wastage calculation and updated delivery costs assumption. This better represents the current state of procurement, particularly impacting the cost estimates.

The ROI was observed the highest in non-Gavi and non-PAHO countries. This is driven by the greater economic value of averted death and disability in these higher-income settings. Since productivity losses are valued using a human-capital approach based on GDP per capita, the COI averted per DALY ($1,821.80) and per death ($103,836) in these countries is roughly three times that in Gavi countries at $569.03 per DALY and $32,672 per death, respectively). This reflects the wide income gap between the groups. For example, 2024 GDP per capita was approximately $13,303 in China (a non-Gavi, non-PAHO country) compared to $693 in the Democratic Republic of the Congo (a Gavi-supported country).^22^The income effect outweighs their the higher per-unit delivery costs, yielding a larger benefit-to-cost ratio.

When comparing only the 74 Gavi-ever-eligible countries results with Sim and Watts et al. (2020)^1^, the VSL approach ROI decreases from $68.87 to $57.22, while the COI approach ROI rises slightly, from $26.42 to $27.06. Because the country set is essentially held constant (with Syria added), the decline in the VSL return may be explained by the eight additional antigens in the expanded portfolio.

The VSL approach values benefit almost entirely through deaths averted, and it weights each death by income. Deaths in higher-income countries are assigned a much larger monetary value than deaths in the poorest countries, subject to a GDP-based floor. The deaths averted by these new antigens occur mostly in the lowest-income settings, so they are assigned low VSL values and add little to total VSL benefits, even though they still add to program costs. On the other hand, the COI approach values a death through lost productivity, which varies far less with income, so the same averted deaths contribute proportionally more under COI.

Additionally, the benefit from these antigens is also captured through disability. The COI approach captures the morbidity through averted treatment, transportation, and disability costs, whereas the VSL approach can only account for mortality. As a result, the added antigens contribute more meaningful benefits under the COI approach than under the VSL approach.

The ROI trend over 2021-2030 reflects both recovery from the COVID-19 pandemic and the expansion of the vaccine portfolio. In the first two years of the decade (2021-2022), ROI remained high as routine coverage recovered from the COVID-19 disruption. However, from 2023 onward, the results are based on the forecast which projected an increase in total immunization program costs sharply and is most pronounced around 2025. This may be driven by the resumption of delayed vaccine introductions. In the forecast, each introduction is accompanied by a catch-up campaign targeting a wide age cohort at the time of rollout, including 1–19 years for meningococcal conjugate and 1–15 years for measles–rubella, linked to rubella introduction. Therefore, when an introduction is delayed, its catch-up campaign and associated costs shift to a later year as well. This pattern applies to TCV, Men A, Men CWYX, JE, and MR vaccines. Additionally, the gradual introduction and scale-up of malaria vaccines across many countries further contribute to the steady increase in costs over the latter half of the decade.

The choice of valuation method affects the magnitude of these returns but not the direction of the conclusion. Under the COI approach, the averted deaths are valued mainly through lost productivity, whereas the VSL approach captures the broader welfare value of mortality risk reduction through willingness-to-pay. The COI estimate is therefore the more conservative of the two, and even at this lower bound immunization remains a high-return investment.

Our study estimates complement recent retrospective evidence. In a 50-year evaluation of the Expanded Program on Immunization against 14 pathogens from 1974 to 2024 among 194 countries ^40^, Lai et al. found vaccination to be highly cost-effective and cost-saving, with an aggregate benefit–cost ratio of 16.1 and an estimated 154 million deaths averted.^40^Although these estimates are not directly comparable with ours, both studies point in the same direction, indicating that immunization delivers economic value well in excess of its costs.

This analysis builds upon the modeling framework used in Sim and Watts et al. and therefore shares several of its limitations. First, health impact estimates are based on models developed by the Vaccine Impact Modelling Consortium, and any uncertainties inherent in those models (such as assumptions of nationally homogeneous disease risk and coverage, uncertainty in demographic projections, and gaps in empirical data) also affect the costing and economic benefit estimates in this study. ^2^ Second, our results rely on aggregated national-level inputs and may not fully capture subnational variation in disease burden, coverage, and implementation costs within countries. In addition, the DTP impact estimates from WHO^3^ follow a calendar-year approach, while antigens from Gaythorpe et al.^2^ use the year of vaccination used. This may introduce minor differences in the timing of DTP related to benefits. Finally, the estimates represent the expected ROI from immunization programs under the assumption that planned funding levels, vaccine introductions, and coverage targets are achieved in line with the Gavi operational forecast. ^2^ ^39^ External factors, such as changes in introduction timelines, the number of doses delivered, implementation strategies, or vaccine prices, could influence model parameters and results. Nevertheless, this study incorporates the most up-to-date data sources, expanded country coverage, and costing methodological assumptions to provide a baseline assessment of the economic returns from immunization programs across117 low- and middle-income countries.

## Conclusions

Across 117 low- and middle-income countries, immunization programs are expected to generate growing economic benefits throughout the 2021–2030 period, alongside increases in immunization program costs and an expanded vaccine portfolio. Despite these high costs, the high ROI highlights the substantial economic value of continued immunization efforts. Strengthening routine immunization systems, supporting timely vaccine introductions, and maintaining high coverage will be essential to achieving the projected returns.

## Data Availability

All data produced in the present study are available upon reasonable request to the authors

## Acknowledgments

This research was funded by the Gates Foundation (Grant No. INV-003813). The authors are grateful for the contributions from the costing subgroup of the Decade of Vaccines Economics Core Advisory Groups for their support in collecting data inputs, technical guidance on methodology and validation of data sources, and review of preliminary results. The DOVE Core Advisory Group includes Anais Colombini, Santiago Cornejo, Dan Hogan, Hope Johnson, and Tewodaj Mengistu (Gavi, the Vaccine Alliance); Lisa Robinson and Stephane Verguet (Harvard T. H. Chan School of Public Health); Joe Dieleman (Institute for Health Metrics and Evaluation); Xiao Xian Huang, Raymond Hutubessy, Jeremy Lauer, Thomas O’Connell, and Claudio Politi (World Health Organization); Ulla Griffiths (United Nations Children’s Fund); Sarah Alkenbrack (World Bank Group); John Fitzsimmons (Pan-American Health Organization); Emily Dansereau (Gates Foundation) and Logan Brenzel (Independent Consultant).. The authors also thank the Vaccine Impact Modelling Consortium (VIMC), an international community of modellers that develops and synthesises estimates of the health impacts of vaccinationThe estimates used in this study are obtained both from the publicly available supplementary material of Gaythorpe et al. Lancet 2026 as well as further unpublished estimates from the same model runs provided by the VIMC secretariat. We also recognize the broader consortium effort that supports the estimate development, validation, and continual improvement. This work builds on prior research at the International Vaccine Access Center by Sachiko Ozawa (University of North Carolina), Samantha Clark (Devoted Health), Allison Portnoy (Boston University School of Public Health), Simrun Grewal (University of Washington), Logan Brenzel (Independent Consultant), Damian G Walker (Management Sciences for Health), So Yoon Sim (World Health Organization), Elizabeth Watts (University of Minnesota School of Public Health), Dagna Constenla (Climate, Water, and Health for International Development), and Bryan N. Patenaude (Johns Hopkins Bloomberg School of Public Health). The views expressed in this publication are those of the authors and do not necessarily reflect those of VIMC or Gates Foundation.

