## Appendix for "Return On Investment for Immunization Against 17 Antigens in 117 Low- And Middle-Income Countries, 2021 -2030"

**Appendix 1**

Table A1. Country List

|  | Index | Country | WHO Region | World Bank Income Group | Gavi 56 (currently eligible) * | 74 Gavi-supported countries  (Current and former) |
| --- | --- | --- | --- | --- | --- | --- |
| 1 | AFG | Afghanistan | EMRO | LIC | Gavi | Gavi |
| 2 | AGO | Angola | AFRO | LMIC | Gavi | Gavi |
| 3 | ALB | Albania | EURO | UMIC | Non | Non |
| 4 | ARM | Armenia | EURO | UMIC | Non | Gavi |
| 5 | AZE | Azerbaijan | EURO | UMIC | Non | Gavi |
| 6 | BDI | Burundi | AFRO | LIC | Gavi | Gavi |
| 7 | BEN | Benin | AFRO | LIC | Gavi | Gavi |
| 8 | BFA | Burkina Faso | AFRO | LIC | Gavi | Gavi |
| 9 | BGD | Bangladesh | SEARO | LMIC | Gavi | Gavi |
| 10 | BIH | Bosnia and Herzegovina | EURO | UMIC | Non | Non |
| 11 | BLR | Belarus | EURO | UMIC | Non | Non |
| 12 | BLZ | Belize | AMRO | UMIC | PAHO | PAHO |
| 13 | BOL | Bolivia | AMRO | LMIC | PAHO | Gavi |
| 14 | BTN | Bhutan | SEARO | LMIC | Non | Gavi |
| 15 | CAF | Central African Republic | AFRO | LIC | Gavi | Gavi |
| 16 | CHN | China | WPRO | UMIC | Non | Non |
| 17 | CIV | Cote d'Ivoire | AFRO | LMIC | Gavi | Gavi |
| 18 | CMR | Cameroon | AFRO | LMIC | Gavi | Gavi |
| 19 | COD | Congo, Dem. Rep. | AFRO | LIC | Gavi | Gavi |
| 20 | COG | Congo | AFRO | LMIC | Gavi | Gavi |
| 21 | COL | Colombia | AMRO | UMIC | PAHO | PAHO |
| 22 | COM | Comoros | AFRO | LIC | Gavi | Gavi |
| 23 | CPV | Cape Verde | AFRO | LMIC | Non | Non |
| 24 | CUB | Cuba | AMRO | UMIC | PAHO | Gavi |
| 25 | DJI | Djibouti | EMRO | LMIC | Gavi | Gavi |
| 26 | DMA | Dominica | AMRO | UMIC | Non | Non |
| 27 | DZA | Algeria | AFRO | LMIC | Non | Non |
| 28 | ECU | Ecuador | AMRO | UMIC | PAHO | PAHO |
| 29 | EGY | Egypt | EMRO | LMIC | Non | Non |
| 30 | ERI | Eritrea | AFRO | LIC | Gavi | Gavi |
| 31 | ETH | Ethiopia | AFRO | LIC | Gavi | Gavi |
| 32 | FJI | Fiji | WPRO | UMIC | Non | Non |
| 33 | FSM | Micronesia | WPRO | LMIC | Non | Non |
| 34 | GEO | Georgia | EURO | LMIC | Non | Gavi |
| 35 | GHA | Ghana | AFRO | LMIC | Gavi | Gavi |
| 36 | GIN | Guinea | AFRO | LIC | Gavi | Gavi |
| 37 | GMB | Gambia | AFRO | LIC | Gavi | Gavi |
| 38 | GNB | Guinea-Bissau | AFRO | LIC | Gavi | Gavi |
| 39 | GRD | Grenada | AMRO | UMIC | PAHO | PAHO |
| 40 | GTM | Guatemala | AMRO | UMIC | PAHO | PAHO |
| 41 | GUY | Guyana | AMRO | UMIC | PAHO | Gavi |
| 42 | HND | Honduras | AMRO | LMIC | PAHO | Gavi |
| 43 | HTI | Haiti | AMRO | LIC | Gavi | Gavi |
| 44 | IDN | Indonesia | SEARO | LMIC | Non | Gavi |
| 45 | IND | India | SEARO | LMIC | Non | Gavi |
| 46 | IRN | Iran | EMRO | UMIC | Non | Non |
| 47 | IRQ | Iraq | EMRO | UMIC | Non | Non |
| 48 | JAM | Jamaica | AMRO | UMIC | PAHO | PAHO |
| 49 | JOR | Jordan | EMRO | UMIC | Non | Non |
| 50 | KEN | Kenya | AFRO | LMIC | Gavi | Gavi |
| 51 | KGZ | Kyrgyzstan | EURO | LMIC | Gavi | Gavi |
| 52 | KHM | Cambodia | WPRO | LMIC | Gavi | Gavi |
| 53 | KIR | Kiribati | WPRO | LMIC | Non | Gavi |
| 54 | LAO | Lao PDR | WPRO | LMIC | Gavi | Gavi |
| 55 | LBR | Liberia | AFRO | LIC | Gavi | Gavi |
| 56 | LCA | Saint Lucia | AMRO | UMIC | PAHO | PAHO |
| 57 | LKA | Sri Lanka | SEARO | LMIC | Non | Gavi |
| 58 | LSO | Lesotho | AFRO | LMIC | Gavi | Gavi |
| 59 | MAR | Morocco | EMRO | LMIC | Non | Non |
| 60 | MDA | Moldova | EURO | LMIC | Non | Gavi |
| 61 | MDG | Madagascar | AFRO | LIC | Gavi | Gavi |
| 62 | MDV | Maldives | SEARO | UMIC | Non | Non |
| 63 | MHL | Marshall Islands | WPRO | UMIC | Non | Non |
| 64 | MKD | North Macedonia | EURO | UMIC | Non | Non |
| 65 | MLI | Mali | AFRO | LIC | Gavi | Gavi |
| 66 | MMR | Myanmar | SEARO | LMIC | Gavi | Gavi |
| 67 | MNG | Mongolia | WPRO | LMIC | Non | Gavi |
| 68 | MOZ | Mozambique | AFRO | LIC | Gavi | Gavi |
| 69 | MRT | Mauritania | AFRO | LMIC | Gavi | Gavi |
| 70 | MWI | Malawi | AFRO | LIC | Gavi | Gavi |
| 71 | NAM | Namibia | AFRO | UMIC | Non | Non |
| 72 | NER | Niger | AFRO | LIC | Gavi | Gavi |
| 73 | NGA | Nigeria | AFRO | LMIC | Gavi | Gavi |
| 74 | NIC | Nicaragua | AMRO | LMIC | PAHO | Gavi |
| 75 | NPL | Nepal | SEARO | LIC | Gavi | Gavi |
| 76 | PAK | Pakistan | EMRO | LMIC | Gavi | Gavi |
| 77 | PER | Peru | AMRO | UMIC | PAHO | PAHO |
| 78 | PHL | Philippines | WPRO | LMIC | Non | Non |
| 79 | PNG | Papua New Guinea | WPRO | LMIC | Gavi | Gavi |
| 80 | PRK | Korea, DPR | SEARO | LIC | Gavi | Gavi |
| 81 | PRY | Paraguay | AMRO | UMIC | PAHO | PAHO |
| 82 | PSE | West Bank and Gaza | EMRO | LMIC | Non | Non |
| 83 | RWA | Rwanda | AFRO | LIC | Gavi | Gavi |
| 84 | SDN | Sudan: North | EMRO | LMIC | Gavi | Gavi |
| 85 | SEN | Senegal | AFRO | LIC | Gavi | Gavi |
| 86 | SLB | Solomon Islands | WPRO | LMIC | Gavi | Gavi |
| 87 | SLE | Sierra Leone | AFRO | LIC | Gavi | Gavi |
| 88 | SLV | El Salvador | AMRO | LMIC | PAHO | PAHO |
| 89 | SOM | Somalia | EMRO | LIC | Gavi | Gavi |
| 90 | SRB | Serbia | EURO | UMIC | Non | Non |
| 91 | SSD | Sudan: South | AFRO | LIC | Gavi | Gavi |
| 92 | STP | Sao Tome and Principe | AFRO | LMIC | Gavi | Gavi |
| 93 | SWZ | Eswatini | AFRO | LMIC | Non | Non |
| 94 | SYR | Syria | EMRO | LIC | Gavi | Gavi |
| 95 | TCD | Chad | AFRO | LIC | Gavi | Gavi |
| 96 | TGO | Togo | AFRO | LIC | Gavi | Gavi |
| 97 | THA | Thailand | SEARO | UMIC | Non | Non |
| 98 | TJK | Tajikistan | EURO | LIC | Gavi | Gavi |
| 99 | TKM | Turkmenistan | EURO | UMIC | Non | Non |
| 100 | TLS | Timor-Leste | SEARO | LMIC | Gavi | Gavi |
| 101 | TON | Tonga | WPRO | UMIC | Non | Non |
| 102 | TUN | Tunisia | EMRO | LMIC | Non | Non |
| 103 | TUV | Tuvalu | WPRO | UMIC | Non | Non |
| 104 | TZA | Tanzania | AFRO | LIC | Gavi | Gavi |
| 105 | UGA | Uganda | AFRO | LIC | Gavi | Gavi |
| 106 | UKR | Ukraine | EURO | LMIC | Non | Gavi |
| 107 | UZB | Uzbekistan | EURO | LMIC | Non | Gavi |
| 108 | VCT | Saint Vincent and the Grenadines | AMRO | UMIC | PAHO | PAHO |
| 109 | VEN | Venezuela | AMRO | UMIC | PAHO | PAHO |
| 110 | VNM | Viet Nam | WPRO | LMIC | Non | Gavi |
| 111 | VUT | Vanuatu | WPRO | LMIC | Non | Non |
| 112 | WSM | Samoa | WPRO | UMIC | Non | Non |
| 113 | XK | Kosovo | EURO | LMIC | Non | Non |
| 114 | YEM | Yemen | EMRO | LIC | Gavi | Gavi |
| 115 | ZAF | South Africa | AFRO | UMIC | Non | Non |
| 116 | ZMB | Zambia | AFRO | LMIC | Gavi | Gavi |
| 117 | ZWE | Zimbabwe | AFRO | LIC | Gavi | Gavi |

* At the beginning of the Gavi 5.0 period there were 57 Gavi-eligible countries. During this period three transitioned out of Gavi support (India, Nicaragua, and Uzbekistan) while two re-entered Gavi eligibility (Angola and Timor-Leste), bringing the total to 56 Gavi-supported countries in 2026.

**Appendix 2**

Table A2. Vaccine-preventable antigens in the Expanded DOVE-COI Models

|  | **Antigen** | **Modeling Team** | **Modeling Year** | **Delivery Strategy** | |
| --- | --- | --- | --- | --- | --- |
|  |  |  |  | **Routine** | **SIA** |
| 1 | Cholera (OCV) | International Vaccine Institute (IVI) / Johns Hopkins University (JHU) | 2023 |  | X |
| 2 | Diphtheria | World Health Organization (WHO) | 2023 | X |  |
| 3 | Tetanus | World Health Organization (WHO) | 2023 | X |  |
| 4 | Pertussis | World Health Organization (WHO) | 2023 | X |  |
| 5 | Hepatitis B (Hep B) | Burnet Institute (BI) / Imperial College/ Goldstein model | 2023 | X |  |
| 6 | Haemophilus influenzae type B (Hib) | London School of Hygiene and Tropical Medicine (LSHTM) / Johns Hopkins Bloomberg School of Public Health (JHSPH) | 2019 | X |  |
| 7 | Human papillomavirus (HPV) | Boston University / London School of Hygiene & Tropical Medicine (LSHTM) | 2023 | X | X |
| 8 | Japanese encephalitis (JE) | National University of Singapore (NUS)/ University of Notre Dame (UND) | 2019 | X | X |
| 9 | Malaria | Universite D'Abomey-Calavi (UAC) and Mountain Top University (UAC-LABEF) / Telethon Kids Institute (TKI) | 2023 | X |  |
| 10 | Measles | London School of Hygiene & Tropical Medicine (LSHTM) / Pennsylvania State University (PSU) | 2023 | X | X |
| 11 | Neisseria Meningitidis serogroup A (Men A) | University of Cambridge | 2023 | X | X |
| 12 | Meningitis CWYX conjugate (MenCWYX) | University of Cambridge | 2023 | X | X |
| 13 | Pneumococcal conjugate vaccine (PCV) | London School of Hygiene and Tropical Medicine (LSHTM) / Johns Hopkins Bloomberg School of Public Health (JHSPH) | 2019 | X |  |
| 14 | Rotavirus | London School of Hygiene and Tropical Medicine (LSHTM) / Johns Hopkins Bloomberg School of Public Health (JHSPH)/ Emory University Rollins School of Public Health (RSPH) | 2019 | X |  |
| 15 | Rubella | UK Health Security Agency (UKHSA) / University of Georgia (UGA) | 2023 | X | X |
| 16 | Typhoid conjugate (TCV) | International Vaccine Institute (IVI)/ Yale University | 2023 | X | X |
| 17 | Yellow Fever (YF) | University of Notre Dame (UND) / Imperial College | 2023 | X | X |

**Appendix 3 List of DOVE Core Advisory Group**

The DOVE Core Advisory Group includes Anais Colombini, Santiago Cornejo, Dan Hogan, Hope Johnson, and Tewodaj Mengistu (Gavi, the Vaccine Alliance); Lisa Robinson and Stephane Verguet (Harvard T. H. Chan School of Public Health); Joe Dieleman (Institute for Health Metrics and Evaluation); Xiao Xian Huang, Raymond Hutubessy, Jeremy Lauer, Thomas O’Connell, and Claudio Politi (World Health Organization); Ulla Griffiths (United Nations Children’s Fund); Sarah Alkenbrack (World Bank Group); John Fitzsimmons (Pan-American Health Organization); Logan Brenzel and Emily Dansereau (Bill & Melinda Gates Foundation).

**Appendix 4 Decision Tree Model for Treatment Costs**

Figure 4.1. Decision Tree Model for Treatment Costs

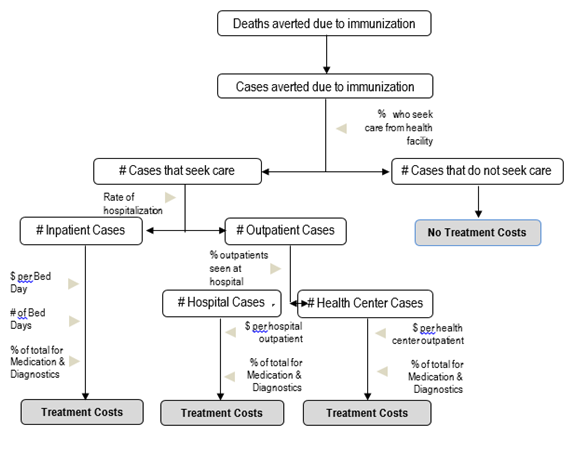

**Appendix 5: Antigen- specific disability and disease pathway**

Appendix 5.1: Diphtheria, Tetanus and Pertussis (DTP)

Total cost of illness averted from DTP consisted of non-severe and severe for all three diseases - Diphtheria, Tetanus and Pertussis. A visual representation of the disease pathways for infected individuals is provided below.

Disease pathways

A. Non-severe Diphtheria, Tetanus, and Pertussis cases that resolves without death :

duration, non-severe

“latent period”

duration, non-severe

B. Severe Diphtheria, Tetanus, and Pertussis cases that resolves without death :

duration, severe

“latent period”

duration, severe

C. Non-severe Diphtheria, Tetanus, and Pertussis cases that results in death:

death

duration, non-severe

“latent period”

duration, non-severe	Premature death

D. Severe Diphtheria, Tetanus, and Pertussis cases that results in death:

death

duration, severe

“latent period”

duration, severe	Premature death

The following probability tree was used to breakdown the cases of Diphtheria, Tetanus and Pertussis respectively.

Figure C1.1 Decision Tree for breaking down total cases of Diphtheria

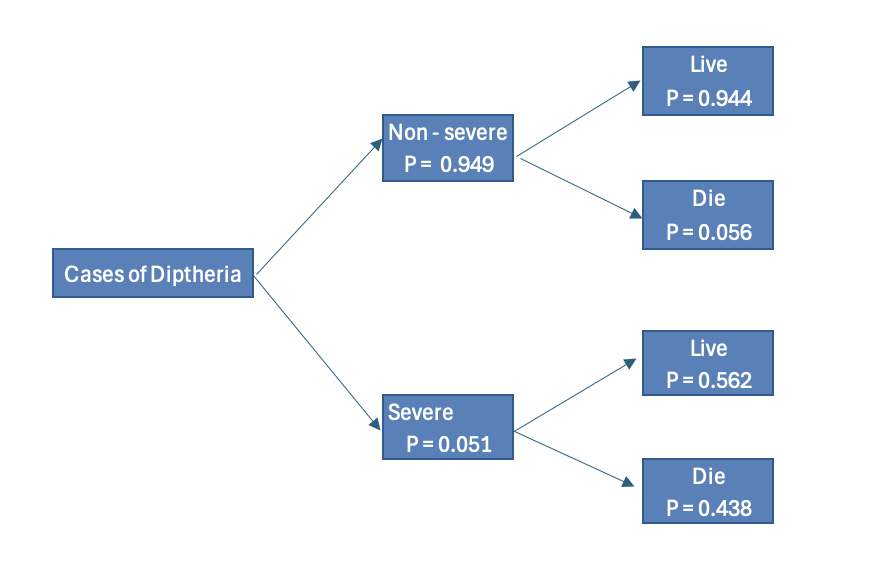

Figure C1.2 Decision Tree for breaking down total cases of Tetanus

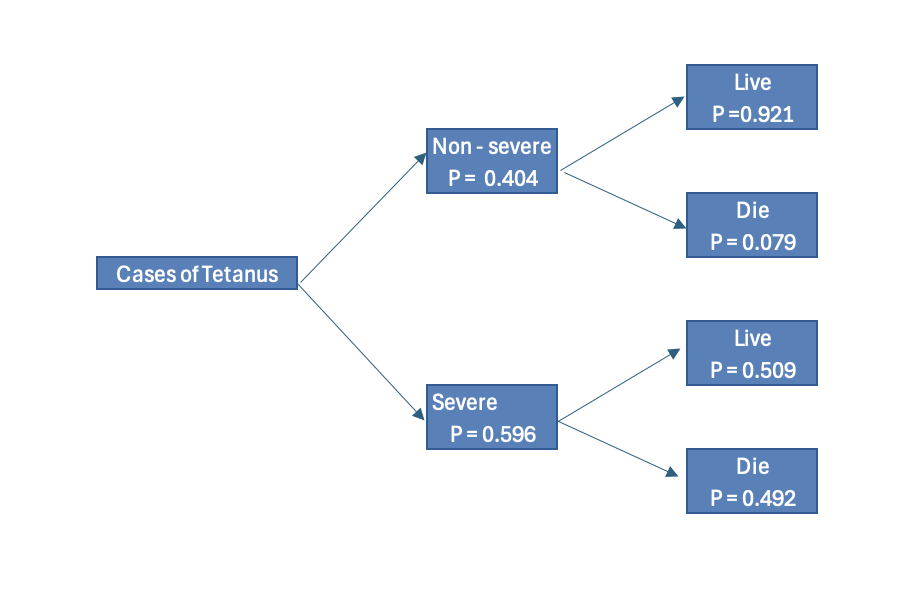

Figure C1.3 Decision Tree for breaking down total cases of Pertussis.

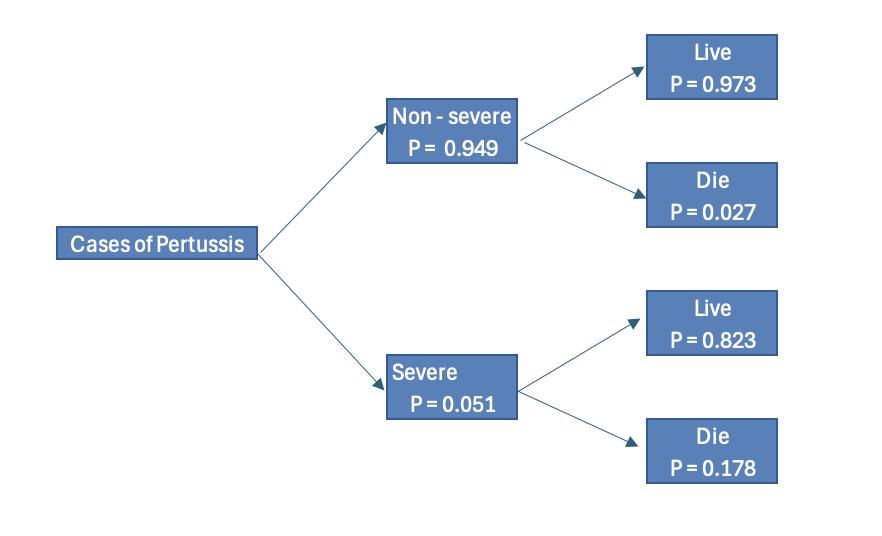

Appendix 5.2: Hepatitis B (including Hepatitis B Birth Dose)

Total Hepatitis B cost of illness averted accrued from several illnesses: acute infection, symptomatic compensated cirrhosis, symptomatic decompensated cirrhosis, and hepatocellular carcinoma (HCC). The disease pathways resulting in death and disability are summarized below.

Cases of cirrhosis were categorized as compensated and decompensated. Only a fraction of cirrhosis cases were assumed to be symptomatic. From cirrhotic deaths, cirrhosis cases were back-calculated by applying case fatality ratios (CFRs) for compensated and decompensated cirrhosis. A visual representation of the disease pathways for infected individuals is provided below.

Disease pathways

Hepatitis B can affect infected individuals in the following ways –

E. Acute hepatitis B infection that resolves without death, symptomatic:

duration, acute	Death at country LE

F. Acute hepatitis infection that resolves without death and is asymptomatic accumulates no **cases or deaths**
G. Acute hepatitis B infection, fulminant, that results in death:

death

duration, acute

H. Acute hepatitis B that progresses to chronic infection and then to compensated cirrhosis (symptomatic), and premature death:

death

duration, compensated

“latent period”

duration, acute	Premature death

I. Acute hepatitis B that progresses to chronic infection and then to decompensated cirrhosis (symptomatic), and premature death:

duration, decompensated

death

“latent period”

duration, acute	Premature death

J. Acute hepatitis B that progresses to chronic infection and then to hepatocellular carcinoma (HCC) and death –assume all HCC results in premature death:

duration, HCC

deaths

“latent period”

duration, acute	Premature death

Estimating cases and deaths resulting from hepatitis B-associated disease pathways

The following probability tree was used to breakdown the cases of cirrhosis into compensated and decompensated. If a case of cirrhosis was decompensated, it was assumed to not experience HCC. Cases of compensated cirrhosis could experience HCC, and the associated case fatality, or not. We made this assumption regarding HCC incidence because we were able to find information for the transition from compensated cirrhosis to HCC and not for decompensated cirrhosis to HCC. Because of this, we assume once cirrhosis was decompensated it would be highly severe.

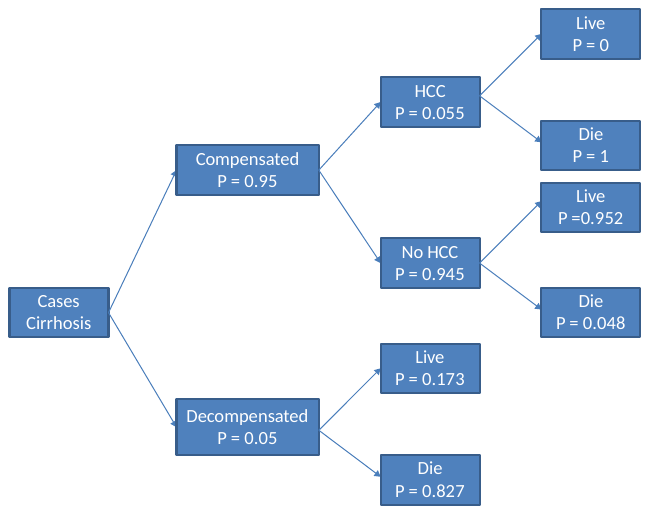

Decision Tree for breaking down total cases of Cirrhosis (provided as inputs) into Compensated and Decompensated versions in order to calculate DALYs and cost of illness.

Because health impact modeling teams did not model all Hepatitis B associated diseases (Cirrhosis (compensated and decompensated) and HCC), it was necessary to estimate the number of cases and deaths occurring for each disease using inputs derived from the published literature.

Appendix 5.3: HPV

Total cost of illness averted only considered cervical cancer resulting from HPV in the model. A visual representation of the disease pathways for infected individuals is provided below.

Disease pathways

A. HPV infection that resolves without death and is asymptomatic accumulates no **cases or deaths**
B. HPV cases that resolve without death:

Cervical cancer duration

“latent period”

duration

C. HPV cases that resolve with death:

death

Cervical cancer duration

“latent period”

duration	Premature death

Appendix 5.4: Japanese encephalitis( JE)

Estimates of the proportion of cases experiencing long term disability were derived directly from the published literature and incorporated into the models. The estimated percentage of non-fatal cases which developed into sequelae (35%) was based on a review of four Japanese Encephalitis studies ^[1],^ ^[2],^ ^[3],^ ^[4]^

Appendix 5.5: Measles

A small but significant proportion of children who survive acute measles illness will go on to experience long-term disability associated with one of four central nervous system sequelae, including: primary measles encephalitis (PME), acute post infectious measles encephalomyelitis (APME), measles inclusion body encephalitis (MIBE), and sub-acute sclerosing pan-encephalitis (SSB). These diseases differ in their pathogenesis and pathologic effects, however, all involve complex brain-virus-immune system interactions and all can lead to severe and permanent brain injury or death. The probability of long term sequelae in the measles model is the sum of the individual probabilities of incurring any one of these sequelae.

P(CNS sequelae|measles)= P(PME|measles) + P(APME|measles) + P(MIBE|measles) MIBE + P(SSB|measles)

P(PME|measles) = Proportion_PME_ * ProportionPermDis_PME_

P(APME|measles) = Proportion_APME_ * ProportionPermDis_APME_

P(MIBE|measles) = Proportion_MIBE_ * ProportionPermDis_MIBE_

P(SSB|measles) = Proportion_SSB_ * ProportionPermDis_SSB_

|  | **Mortality ratio** | **Permanent disability ratio** | **Time (years) to sequelae** | **Duration (years)** | **Proportion** | **Source** |
| --- | --- | --- | --- | --- | --- | --- |
| PME | 0.125 | 0.25 | 0 | 0.038461538 | 0.002 | ^[5]^ |
| APME | 0 | 0.5 | 0.083 | 0.038461538 | 0.001 | Ibid |
| MIBE (country level) | 0.75 | 0.25 | 1 | 0.038461538 | 0.00016875 | Ibid |
| SSPE | 1 | 0 | 10 | 2 | 0.0001 | Ibid |

A visual representation of the Measle pathways for infected individuals is provided below:

A. Measle cases that resolve without death :

duration

“latent period”

duration

B. Measle cases that result in death:

death

duration

“latent period”

duration	Premature death

Appendix 5.6: Meningococcal serotype A (Men A)/ Men ACYWX

Estimates of the proportion of cases experiencing long term disability were derived directly from the published literature and incorporated into the models. These estimates are provided below.

| Disability | Proportion of meningitis cases experiencing disability | Source |
| --- | --- | --- |
| Deafness | 0.06 | ^[6]^ |
| Vision impairment | 0.03 | Ibid |
| Motor impairment | 0.02 | Ibid |
| Seizure disorder | 0.01 | Ibid |

A visual representation of the Meningitis pathways for infected individuals is provided below:

A. Meningitis cases that resolve without death :

duration

“latent period”

duration

B. Meningitis cases that result in death:

death

duration

“latent period”

duration	Premature death

Appendix 5.7: Oral Cholera Vaccine (OCV)

A visual representation of the Cholera pathways for infected individuals is provided below:

A. Cholera cases that resolve without death :

duration

“latent period”

duration

B. Cholera cases that result in death:

death

duration

“latent period”

duration	Premature death

Appendix 5.8: PCV/Hib

In order to calculate the number of pneumonia and meningitis cases caused by Hib and PCV vaccine antigens which would go on to suffer long term disability, the following proportions were applied to the number of non-fatal cases of each disease.

| PCV long term disability | | | | | |
| --- | --- | --- | --- | --- | --- |
| Proportion of pneumonia cases with restrictive lung disease | Proportion of meningitis cases with cognitive impairment | Proportion of meningitis cases with deafness | Proportion of meningitis cases with seizure disorder | Proportion of meningitis cases with motor deficit disorder | Source |
| 0.06 | 0.045 | 0.099 | 0.037 | 0.048 | ^[7],^ ^[8]^ |

| Hib long term disability | | | | |
| --- | --- | --- | --- | --- |
| Proportion of meningitis cases with cognitive impairment | Proportion of meningitis cases with deafness | Proportion of meningitis cases with seizure disorder | Proportion of meningitis cases with motor deficit disorder | Source |
| 0.014 | 0.045 | 0.021 | 0.017 | ^46 ,47^ |

A visual representation of the Pneumonia and Meningitis pathways for infected individuals is provided below:

A. Pneumonia and Meningitis cases that resolve without death :

duration

“latent period”

duration

B. Pneumonia and Meningitis cases that result in death:

death

duration

“latent period”

duration	Premature death

Appendix 5.9: Typhoid Conjugate Vaccine (TCV)

A visual representation of the Typhoid pathways for infected individuals is provided below:

A. Typhoid cases that resolve without death :

duration

“latent period”

duration

B. Typhoid cases that result in death:

death

duration

“latent period”

duration	Premature death

Appendix 5.10: Malaria Vaccine

Total cost of illness averted from Malaria consisted of uncomplicated and severe for malaria. A visual representation of the disease pathways for infected individuals is provided below.

Disease pathways

C. Uncomplicated malaria cases that resolves without death :

duration, uncomplicated

“latent period”

duration, uncomplicated

D. Severe malaria cases that resolves without death :

duration, severe

“latent period”

duration, severe

E. Uncomplicated malaria cases that result in death:

death

duration, non-severe

“latent period”

duration, uncomplicated	Premature death

F. Severe malaria cases that result in death:

death

duration, severe

“latent period”

duration, severe	Premature death

**Appendix 6. Immunization delivery cost components**

Immunization delivery cost which includes non-vaccine commodity costs to deliver immunizations to target populations. Immunization delivery costs usually include all or any of the following components:

- Labor function: personnel costs (salaries, per diem and travel allowances)
- Storage function: cold chain equipment, maintenance and overhead
- Transportation function: vehicles, transport and fuel
- Other capital cost: buildings, utilities and other overheads, building construction, capital equipment
- Other recurrent cost: program management, short-term training, Information, Education and Communication (IEC)/social mobilization, disease surveillance, wastage management and other recurrent costs.

**Appendix 7 Immunization Strategies**

Table 7.1.

|  | **Antigen** | **Vaccine** | **Doses (FIP)** | **Wastage rate per dose** | **Buffer rate per dose** |
| --- | --- | --- | --- | --- | --- |
| 1 | Cholera Vaccine (OCV) | OCV - Campaign | 2 | 0 | 0 |
| 2 | Dipteria | Pentavalent - routine | 3 | 0.1 | 0.25 |
| 3 | Tetanus | Pentavalent - routine | 3 | 0.1 | 0.25 |
| 4 | Pertussis | Pentavalent - routine | 3 | 0.1 | 0.25 |
| 5 | Hepatitis B (Hep B) | Pentavalent - routine | 3 | 0.1 | 0.25 |
|  | Hepatitis B Birth Dose (Hep BBD) | Hepatitis B Birth Dose - routine | 1 | 0.05 | 0.25 |
| 6 | Hib | Pentavalent - routine | 3 | 0.1 | 0.25 |
| 7 | Human papillomavirus (HPV) | HPV -routine | 1 or 2 doses depending on country and year^*^ | 0.075 | 0.25 |
|  |  | HPV - campaign (MAC, Demonstration projects) | 1 or 2 doses depending on country and year^*^ | 0.075 | 0 |
| 8 | Japanese encephalitis (JE) | JE - routine | 1 | 0.1 | 0.25 |
|  |  | JE - campaign | 1 | 0.1 | 0 |
| 9 | Malaria | R21_Routine | 4 | 0 | 0 |
|  |  | RTS4_Routine | 4 | 0 | 0 |
| 10 | Measles | M1 - routine | 1 | 0.4 | 0.25 |
|  |  | M1 - campaign | 1 | 0.1 | 0 |
|  |  | M2 - routine | 1 | 0.4 | 0.25 |
| 11 | Meningococcal conjugate serotype A (Men A) | MenA - routine | 1 | 0.4 | 0.25 |
|  |  | MenA - campaign | 1 | 0.1 | 0 |
| 12 | Meningitis CWYX conjugate (MenCWYX) | MenCWYX_Routine | 1 | 0.4 | 0.25 |
|  |  | MenCWYX_Campaign | 1 | 0.1 | 0 |
| 13 | PCV | PCV - Routine | 2 or 3 doses depending on country and year ^**^ | 0.1 | 0.25 |
| 14 | Rota | Rotavirus - routine | 2 or 3 doses depending on country | 0.05 | 0.25 |
| 15 | Rubella | Rubella_Routine | 1 | 0.1 | 0 |
|  |  | Rubella_Campaign | 1 | 0.4 | 0.25 |
| 16 | TCV | TCV - routine | 1 | 0.15 | 0.25 |
|  |  | TCV - Campaign | 1 | 0.1 | 0 |
| 17 | Yellow fever (YF) | YF - routine | 1 | 0.2 | 0.25 |
|  |  | YF - Campaign | 1 | 0.1 | 0 |

**Appendix 8 Immunization Delivery Costs**

Estimates of routine delivery cost per dose were derived from a few sources. We extracted the baseline year data from 89 comprehensive multi-year plan (cMYPs) costing tools from 65 countries and 135 cost estimates for routine immunization in 19 countries from the Immunization Delivery Cost Catalogue (IDCC)^[9]^ (ICAN, 2018). We matched the cost components from IDCC that are comparable with those from the cMYP costing tools and prepared a combined dataset that includes the detailed breakdown of immunization program costs as well as cost per dose estimates. For 63 countries with data from either source, we used a simple average of all available cost per dose estimates for the specific country.

The most recent empirical results estimated by Portnoy et al., 2020, which generated standardized delivery costs for 134 LMICs through a Bayesian meta-regression model, was be used for 52 countries with no IDCC or CMYP data.

The remaining 2 countries (Kosovo, West Bank, and Gaza) where estimates aren’t available through either cMYP or IDCC, or the Portnoy et al., 2020 ^[10]^, we utilized the estimates from the immunization costing study conducted by Sim et al., 2020 ^[11]^ where multi-linear regression was used to impute the estimates.

The initial list of predictors and sources used for MLR can be found in the Table A1. Detailed on the deliver cost methodology can be found in *“Costs of Immunization Programs for 10 Vaccines in 94 Low- and Middle-Income Countries From 2011 to 2030*”. ^[12]^

Table 8.1. List of predictors and sources used for MLR

| **No** | **Indicators** | **Source** |
| --- | --- | --- |
| **1** | Land area (sq. km)* | World Bank Open Data |
| **2** | Maternal mortality ratio (per 100,000 live births) | World Bank Open Data |
| **3** | Under 5 mortality rate (per 1000 live births) | UN World Population Prospects (VIMC) |
| **4** | Total number of births | UN World Population Prospects (VIMC) |
| **5** | Pregnant women receiving prenatal care* | World Bank Open Data |
| **6** | Population growth (annual %) | UN World Population Prospects (VIMC) |
| **7** | Total population | World Bank Open Data |
| **8** | Population density (people per sq.km of land area) | World Bank Open Data |
| **9** | Poverty headcount ratio at $1.90 a day (2011 PPP) (%)* | World Bank Open Data |
| **10** | Urban population (% of total population)* | World Bank Open Data |
| **11** | GDP growth (annual %) | World Bank Open Data |
| **12** | Access to electricity (% of population) | World Bank Open Data |
| **13** | Investment in transport with private participation (current US$) | World Bank Open Data |
| **14** | Electric power consumption (kWh per capita) | World Bank Open Data |
| **15** | GDP per capita* | World Bank Open Data |
| **16** | Domestic general government health expenditure as % GDP | WHO NHA database |
| **17** | DTP3 coverage rate (%) | UN World Population Prospects (VIMC) |
| **18** | Total number of DTP3 doses delivered* | DOVE team calculation based on VIMC data |
| **19** | Total number of doses* | DOVE team calculation based on VIMC data |

**Appendix 9** **Summary table for immunization delivery cost per dose estimates**

We collected 52 estimates from these sources and calculated the average cost per dose for each vaccine type. These estimates were then applied uniformly across all countries as a constant campaign delivery cost.

Immunization delivery costs for supplemental immunization activities (SIA), often referred to as “operational costs” ^[13]^, consist of non-vaccine costs to deliver vaccines to the target population and manage SIA efforts that are targeted and time-limited. SIAs were conduct for 10 of the 14 vaccines included in this analysis. Catch-up, follow-up or pass preventive campaigns were conducted for HPV, Measles, Rubella, MenA, MenCWYX, JE, OCV, PCV, TCV and YF vaccine. Multi-age cohort (girls of age 10-14) for HPV is optional for countries that choose to immunize additional girls beyond the routine cohort and such efforts are also categorized as SIA.

To quantify the delivery cost per dose for SIAs, we utilized information from the IDCC, a systematic review by Gandhi et al., 2013^18^, and budgeted amount per dose estimates from country proposals submitted to Gavi. We collected 52 estimates from these sources and calculated the average cost per dose for each vaccine type. These estimates were then applied uniformly across all countries as a constant campaign delivery cost.

**Appendix 10** **Per Unit cost**

1. Cost per Death Averted

We estimate how much was spent to prevent one death due to each vaccine-preventable disease by dividing the total program cost of each vaccine by the estimated number of deaths averted modeled by VIMC.

2. Cost per DALY Averted

We also estimated the cost required to avert one disability-adjusted life year (DALY), by dividing the total program cost of each vaccine by the estimated DALYs averted modeled by VIMC. For DTP, we calculated DALYs using

For Diphtheria, Tetanus, and Pertussis (DTP), we calculated Disability-Adjusted Life Years (DALYs) as the sum of Years of Life Lost (YLL) and Years Lived with Disability (YLD) across the three antigens.

YLL was estimated by multiplying the number of deaths averted for each antigen by the difference between country-specific life expectancy sourced from WHO life tables^[14]^ and the average age of death assumption:

$$YLL=Number of deaths averted \times(Life expectancy - Age at death)$$

YLD was calculated by multiplying the number of cases averted by the corresponding disability weight^[15]^ (which reflects the severity of each disease) and the average duration of illness derived from GBD2021^[16]^ and literature^[17]^:

$$YLD=Number of cases averted \times Disability weight \times Disease Duration$$

The total DALYs averted were derived by summing the YLL and YLD components for each antigen.

$$DALYS=YLL+ YLD$$

**Appendix 11.** Economic benefits and immunization program costs (in billion USD), return on investment (ROI) and per-unit cost across 17 antigens among 56 current Gavi Eligible Countries^*^**,** 74 Gavi-supported Countries^*^, and Non Gavi Eligible Countries, 2021-2030

* Country List in Appendix 1.

|  |  | | **Current Gavi Countries** † | **Gavi-supported Countries** | **Non Gavi Eligible Countries** | **All Countries** |
| --- | --- | --- | --- | --- | --- | --- |
|  |  |  | **(n = 56)** | **(n = 74)** | **(n = 43)** | **(n = 117)** |
|  |  |  | **2021-2030** | **2021-2030** | **2021-2030** | **2021-2030** |
| **Cost** | Vaccine Cost | | $16.82 | $26.11 | $7.40 | $33.51 |
|  | Delivery Cost | | $14.66 | $20.69 | $8.53 | $29.22 |
|  | **Total Cost of Immunization Program** | | **$31.48** | **$46.80** | **$15.93** | **$62.73** |
|  | Cost per Death | | $1,043.29 | $1,164.46 | $342.30 | $1,347.44 |
|  | Cost per DALY | | $18.81 | $20.28 | $5.96 | $23.44 |
| **Benefits** | **COI** | Treatment costs | $10.44 | $20.73 | $16.06 | $36.80 |
|  |  | Transportation costs | $1.18 | $2.00 | $0.49 | $2.49 |
|  |  | Caregiver wages lost | $2.05 | $3.11 | $1.35 | $4.46 |
|  |  | Productivity loss due to disability | $162.75 | $371.61 | $185.90 | $557.52 |
|  |  | Productivity loss due to death | $542.91 | $915.52 | $476.65 | $1392.17 |
|  |  | **Total COI** | **$719.33** | **$1312.97** | **$680.46** | **$1993.44** |
|  |  | Net Benefit COI | $687.86 | $1266.18 | $664.53 | $1930.71 |
|  |  | **ROI COI** | **$21.85** | **$27.06** | **$41.70** | **$30.78** |
|  |  | COI per Death | $23,841.57 | $32,672.03 | $14,615.98 | $42,818.01 |
|  |  | COI per DALY | $429.78 | $569.03 | $254.29 | $744.96 |
|  | **VSL** | **Total VSL Benefits** | **$1246.02** | **$2724.32** | **$4594.81** | **$7319.14** |
|  |  | Net Benefit VSL | $1214.54 | $2677.53 | $4578.87 | $7256.40 |
|  |  | **ROI VSL** | **$38.58** | **$57.22** | **$287.33** | **$115.67** |
|  |  | VSL per Death | $41,297.99 | $67,792.02 | $98,694.20 | $157,211.31 |
|  |  | VSL per DALY | $744.46 | $1,180.70 | $1,717.11 | $2,735.21 |

† At the beginning of the Gavi 5.0 period there were 57 Gavi-eligible countries. During this period three transitioned out of Gavi support (India, Nicaragua, and Uzbekistan) while two re-entered Gavi eligibility (Angola and Timor-Leste), bringing the total to 56 Gavi-supported countries in 2026.

**Appendix 12. VSL and ROI using VSL approach at different scenarios**

| **Scenario** | **Elasticity** | **Multiplier** | **Total cost** | **Total VSL** | **ROI VSL** |
| --- | --- | --- | --- | --- | --- |
| **base_e1.5_r100** | 1.5 | 100 | $62,731,606,536.70 | $4,915,037,088,481.37 | $77.35 |
| **base_e1.5_r160** | 1.5 | 160 | $62,731,606,536.70 | $7,319,135,736,275.06 | $115.67 |
| **lowElas_e1.0_r100** | 1 | 100 | $62,731,606,536.70 | $17,508,928,395,631.10 | $278.11 |
| **lowElas_e1.0_r160** | 1 | 160 | $62,731,606,536.70 | $28,014,285,433,009.70 | $445.57 |

Notes:

- The base case applies a VSL income elasticity of 1.5; the low-elasticity (lowElas) variant applies 1.0.
- Each elasticity assumption is paired with discount rates of 1.0% and 1.6%.
- A lower income elasticity reduces the estimated VSL in lower-income settings, and a higher discount rate reduces the present value of benefits accruing in later years; both lower the estimated ROI.

**Appendix 13. Detailed results by vaccine for all 117 LMICs from 2021 to 2030**

**Table 13.1 Total Cost, COI, VSL, ROI, and Unit Costs among 117 LMICs from 2021 to 2030 by Vaccine**

| **Antigen** | **Total_Cost** | **Total_COI** | **ROI_COI** | **Total_VSL** | **ROI_VSL** | **CostperDeath** | **CostperDALY** |
| --- | --- | --- | --- | --- | --- | --- | --- |
| Cholera | $6,388,362,168.54 | $4,536,971,471.02 | -$0.29 | $8,349,358,128.67 | $0.31 | $66,666.12 | $1,607.51 |
| DTP | $6,228,634,733.51 | $657,191,912,187.81 | $104.51 | $647,821,027,561.59 | $103.01 | $1,160.46 | $17.14 |
| Haemophilus influenzae type b | $1,932,550,210.24 | $89,577,942,749.12 | $45.35 | $205,649,742,577.51 | $105.41 | $878.19 | $12.99 |
| Hepatitis B | $2,051,923,888.47 | $1,267,958,335.40 | -$0.38 | $2,200,333,586,778.08 | $1,071.33 | $279.28 | $8.30 |
| Hepatitis B Birth Dose | $1,335,665,983.72 | $11,914,827,514.47 | $7.92 | $363,526,604,061.96 | $271.17 | $1,458.97 | $55.25 |
| Human Papillomavirus | $4,339,033,511.47 | $21,086,583,256.82 | $3.86 | $833,472,513,258.12 | $191.09 | $1,075.82 | $23.30 |
| Japanese Encephalitis | $1,716,613,455.76 | $32,702,237,299.59 | $18.05 | $75,659,264,113.45 | $43.07 | $10,149.10 | $96.72 |
| Malaria | $2,094,301,270.98 | $7,291,203,768.90 | $2.48 | $5,997,112,192.61 | $1.86 | $11,854.56 | $150.04 |
| Measles | $7,049,280,480.28 | $973,367,941,752.60 | $137.08 | $2,572,319,584,592.10 | $363.91 | $341.39 | $5.15 |
| Meningococcal A | $589,715,764.94 | $1,684,401,859.97 | $1.86 | $2,649,103,696.26 | $3.49 | $7,603.09 | $121.59 |
| Meningococcal C, W, Y, and X | $396,127,838.13 | $257,096,562.57 | -$0.35 | $472,507,870.24 | $0.19 | $20,965.86 | $328.24 |
| Pneumococcal Conjugate Vaccine | $12,276,852,369.41 | $110,147,301,799.61 | $7.97 | $169,054,880,828.82 | $12.77 | $6,942.29 | $101.56 |
| Rotavirus | $7,220,193,378.89 | $24,054,575,192.41 | $2.33 | $44,359,085,340.06 | $5.14 | $11,119.54 | $206.14 |
| Rubella | $1,897,028,385.38 | $19,091,117,320.42 | $9.06 | $56,402,228,282.50 | $28.73 | $3,237.14 | $41.53 |
| Typhoid Conjugate Vaccine | $5,348,987,456.07 | $38,843,325,423.42 | $6.26 | $55,468,619,315.99 | $9.37 | $5,223.62 | $142.87 |
| Yellow Fever | $1,866,335,640.91 | $421,417,473.12 | -$0.77 | $77,600,517,677.11 | $40.58 | $1,263.40 | $32.91 |

**Table 13.2 Total Cost, COI, VSL, ROI, and Unit Costs among 117 LMICs from 2021 to 2030 by Vaccine by Country (Excluding Malaria)**

| Country | Antigen | Total_Cost | Total_COI | ROI_COI | Total_VSL | ROI_VSL | CostperDeath | CostperDALY |
| --- | --- | --- | --- | --- | --- | --- | --- | --- |
| Afghanistan | Cholera | $254,240,457.41 | $13,498,666.87 | -$0.95 | $16,941,354.32 | -$0.93 | $146,469.99 | $3,588.62 |
| Afghanistan | DTP | $49,435,382.61 | $1,391,417,396.53 | $27.15 | $789,144,016.54 | $14.96 | $633.63 | $9.65 |
| Afghanistan | Haemophilus influenzae type b | $14,500,938.95 | $327,479,377.26 | $21.58 | $438,932,516.39 | $29.27 | $332.03 | $4.88 |
| Afghanistan | Hepatitis B | $14,500,938.95 | $1,720,360.60 | -$0.88 | $874,363,571.58 | $59.30 | $166.68 | $6.86 |
| Afghanistan | Hepatitis B Birth Dose | $10,774,967.31 | $17,106,982.87 | $0.59 | $206,287,638.67 | $18.15 | $527.87 | $26.08 |
| Afghanistan | Measles | $116,282,196.14 | $3,634,912,450.12 | $30.26 | $5,214,702,827.62 | $43.85 | $223.37 | $3.36 |
| Afghanistan | Pneumococcal Conjugate Vaccine | $106,710,693.20 | $310,588,893.36 | $1.91 | $344,974,327.19 | $2.23 | $3,136.82 | $45.45 |
| Afghanistan | Rotavirus | $40,580,377.77 | $61,179,774.97 | $0.51 | $74,621,211.31 | $0.84 | $5,496.46 | $89.90 |
| Afghanistan | Rubella | $5,141,271.27 | $27,966,804.94 | $4.44 | $51,884,383.75 | $9.09 | $898.05 | $10.13 |
| Afghanistan | Typhoid Conjugate Vaccine | $74,004,190.64 | $96,871,774.33 | $0.31 | $77,757,750.67 | $0.05 | $8,962.67 | $197.53 |
| Albania | DTP | $5,218,648.69 | $78,494,281.79 | $14.04 | $140,363,819.10 | $25.90 | $21,857.77 | $275.91 |
| Albania | Haemophilus influenzae type b | $1,755,657.55 | $21,788,068.56 | $11.41 | $96,709,495.70 | $54.08 | $10,663.00 | $128.93 |
| Albania | Hepatitis B | $1,739,261.63 | $885,568.46 | -$0.49 | $920,149,069.77 | $528.05 | $1,109.97 | $27.50 |
| Albania | Hepatitis B Birth Dose | $1,770,225.69 | $2,870,550.53 | $0.62 | $89,170,347.35 | $49.37 | $11,658.71 | $347.91 |
| Albania | Human Papillomavirus | $1,123,303.26 | $1,334,054.31 | $0.19 | $117,373,714.72 | $103.49 | $5,608.37 | $104.30 |
| Albania | Measles | $4,349,679.10 | $296,683,229.08 | $67.21 | $1,239,884,298.96 | $284.05 | $2,061.94 | $26.21 |
| Albania | Pneumococcal Conjugate Vaccine | $8,831,299.72 | $50,457,021.26 | $4.71 | $89,753,110.79 | $9.16 | $57,850.83 | $700.68 |
| Albania | Rotavirus | $5,925,446.40 | $2,712,142.83 | -$0.54 | $2,817,163.01 | -$0.52 | $1,235,469.56 | $11,148.41 |
| Albania | Rubella | $1,162,339.87 | $9,229,029.09 | $6.94 | $40,152,589.08 | $33.54 | $17,130.43 | $240.89 |
| Albania | Typhoid Conjugate Vaccine | $2,900,111.71 | $1,867,950.92 | -$0.36 | $6,001,229.50 | $1.07 | $285,951.92 | $3,676.10 |
| Algeria | Cholera | $31,738,369.84 | $239,541.75 | -$0.99 | $863,501.47 | -$0.97 | $10,594,606.75 | $241,694.93 |
| Algeria | DTP | $65,832,069.32 | $2,903,713,796.94 | $43.11 | $3,999,803,995.90 | $59.76 | $4,743.23 | $62.61 |
| Algeria | Haemophilus influenzae type b | $24,789,438.63 | $537,403,345.04 | $20.68 | $1,552,330,126.61 | $61.62 | $4,601.56 | $57.88 |
| Algeria | Hepatitis B | $22,957,580.73 | $15,204,785.86 | -$0.34 | $12,450,725,208.01 | $541.34 | $531.98 | $16.64 |
| Algeria | Hepatitis B Birth Dose | $27,331,197.30 | $183,020,905.29 | $5.70 | $4,160,894,847.59 | $151.24 | $1,893.11 | $63.66 |
| Algeria | Human Papillomavirus | $38,638,265.65 | $86,531,562.60 | $1.24 | $2,415,312,666.63 | $61.51 | $4,452.14 | $88.71 |
| Algeria | Measles | $63,246,988.71 | $11,849,725,061.83 | $186.36 | $41,321,141,451.79 | $652.33 | $441.42 | $5.84 |
| Algeria | Pneumococcal Conjugate Vaccine | $163,664,904.43 | $1,026,431,901.19 | $5.27 | $1,346,064,555.70 | $7.22 | $35,025.72 | $436.85 |
| Algeria | Rotavirus | $53,891,942.46 | $48,591,479.35 | -$0.10 | $79,767,665.56 | $0.48 | $191,650.21 | $2,357.99 |
| Algeria | Rubella | $20,221,661.45 | $536,035,859.79 | $25.51 | $2,411,716,961.51 | $118.26 | $2,396.35 | $28.30 |
| Angola | Cholera | $9,961,360.42 | $5,123,649.16 | -$0.49 | $8,375,230.19 | -$0.16 | $117,697.47 | $3,369.36 |
| Angola | DTP | $26,181,852.74 | $10,810,328,397.37 | $411.89 | $7,451,934,082.89 | $283.62 | $357.99 | $5.56 |
| Angola | Haemophilus influenzae type b | $10,297,575.42 | $3,975,339,897.15 | $385.05 | $7,334,594,019.96 | $711.26 | $143.09 | $2.27 |
| Angola | Hepatitis B | $10,297,575.42 | $18,097,016.75 | $0.76 | $9,627,315,721.92 | $933.91 | $109.01 | $3.48 |
| Angola | Hepatitis B Birth Dose | $8,921,758.05 | $180,128,943.74 | $19.19 | $1,887,720,157.45 | $210.59 | $463.65 | $20.10 |
| Angola | Human Papillomavirus | $21,112,717.05 | $151,885,960.45 | $6.19 | $2,217,052,987.51 | $104.01 | $934.13 | $37.64 |
| Angola | Measles | $22,318,309.06 | $21,963,946,933.35 | $983.12 | $40,240,524,638.14 | $1,802.03 | $56.51 | $0.91 |
| Angola | Pneumococcal Conjugate Vaccine | $93,518,265.29 | $3,161,217,747.18 | $32.80 | $5,065,822,582.90 | $53.17 | $1,887.62 | $29.22 |
| Angola | Rotavirus | $27,259,073.38 | $907,644,743.56 | $32.30 | $1,663,172,993.89 | $60.01 | $1,667.84 | $29.88 |
| Angola | Rubella | $11,210,641.71 | $165,575,700.00 | $13.77 | $432,443,937.97 | $37.57 | $2,633.11 | $39.01 |
| Angola | Typhoid Conjugate Vaccine | $69,294,081.41 | $3,791,411,871.46 | $53.71 | $6,282,185,699.04 | $89.66 | $1,100.13 | $39.18 |
| Angola | Yellow Fever | $100,104,060.59 | $9,316,000.09 | -$0.91 | $1,489,026,317.71 | $13.87 | $6,683.42 | $186.49 |
| Armenia | DTP | $2,314,182.33 | $143,329,585.97 | $60.94 | $252,625,363.12 | $108.16 | $5,542.65 | $74.27 |
| Armenia | Haemophilus influenzae type b | $767,629.93 | $27,116,110.73 | $34.32 | $123,924,434.75 | $160.44 | $3,760.10 | $48.95 |
| Armenia | Hepatitis B | $767,629.93 | $435,342.55 | -$0.43 | $962,037,867.33 | $1,252.26 | $484.35 | $13.54 |
| Armenia | Hepatitis B Birth Dose | $761,427.15 | $5,848,771.88 | $6.68 | $187,675,375.00 | $245.48 | $2,463.99 | $95.80 |
| Armenia | Human Papillomavirus | $1,211,178.74 | $7,257,019.33 | $4.99 | $1,203,344,261.88 | $992.53 | $634.95 | $9.79 |
| Armenia | Measles | $1,801,618.81 | $300,273,178.74 | $165.67 | $1,207,705,449.11 | $669.34 | $906.03 | $12.25 |
| Armenia | Pneumococcal Conjugate Vaccine | $4,853,183.63 | $47,051,659.52 | $8.70 | $106,763,717.37 | $21.00 | $27,603.20 | $357.21 |
| Armenia | Rotavirus | $2,499,898.94 | $3,135,877.37 | $0.25 | $3,698,426.59 | $0.48 | $410,459.70 | $3,910.89 |
| Armenia | Rubella | $724,514.03 | $15,893,108.79 | $20.94 | $71,048,043.43 | $97.06 | $6,202.71 | $108.16 |
| Armenia | Typhoid Conjugate Vaccine | $2,822,158.17 | $422,678.81 | -$0.85 | $1,318,828.68 | -$0.53 | $1,379,880.75 | $14,313.38 |
| Azerbaijan | DTP | $5,011,437.23 | $1,420,742,668.10 | $282.50 | $1,733,682,922.21 | $344.95 | $1,333.82 | $18.12 |
| Azerbaijan | Haemophilus influenzae type b | $1,289,944.67 | $192,263,092.35 | $148.05 | $625,361,771.32 | $483.80 | $951.34 | $12.83 |
| Azerbaijan | Hepatitis B | $1,289,944.67 | $1,319,114.40 | $0.02 | $1,933,556,294.79 | $1,497.95 | $307.69 | $9.20 |
| Azerbaijan | Hepatitis B Birth Dose | $1,644,533.42 | $42,763,283.89 | $25.00 | $949,528,393.42 | $576.38 | $799.10 | $30.51 |
| Azerbaijan | Human Papillomavirus | $4,066,304.19 | $8,053,988.02 | $0.98 | $391,035,297.13 | $95.16 | $4,755.88 | $109.31 |
| Azerbaijan | Measles | $4,798,564.91 | $1,164,480,502.41 | $241.67 | $3,256,480,057.62 | $677.64 | $679.89 | $9.58 |
| Azerbaijan | Pneumococcal Conjugate Vaccine | $11,034,806.04 | $273,827,291.14 | $23.81 | $598,526,524.89 | $53.24 | $8,502.49 | $114.56 |
| Azerbaijan | Rotavirus | $4,930,436.38 | $11,085,357.83 | $1.25 | $28,896,200.20 | $4.86 | $78,606.55 | $1,047.12 |
| Azerbaijan | Rubella | $1,896,888.10 | $38,969,021.48 | $19.54 | $118,977,137.64 | $61.72 | $7,355.62 | $112.49 |
| Azerbaijan | Typhoid Conjugate Vaccine | $10,109,993.76 | $7,187,956.25 | -$0.29 | $10,024,956.25 | -$0.01 | $457,665.65 | $6,634.01 |
| Bangladesh | Cholera | $276,979,925.49 | $1,095,926,982.95 | $2.96 | $1,820,368,611.90 | $5.57 | $14,864.53 | $444.45 |
| Bangladesh | DTP | $141,673,253.92 | $16,393,709,751.18 | $114.71 | $12,077,571,111.73 | $84.25 | $1,118.59 | $15.05 |
| Bangladesh | Haemophilus influenzae type b | $45,961,803.25 | $4,283,963,444.49 | $92.21 | $7,734,424,791.34 | $167.28 | $566.98 | $7.50 |
| Bangladesh | Hepatitis B | $45,961,803.25 | $12,932,304.58 | -$0.72 | $19,458,649,621.00 | $422.37 | $225.36 | $6.02 |
| Bangladesh | Hepatitis B Birth Dose | $2,223,605.88 | $8,955,518.94 | $3.03 | $125,034,688.23 | $55.23 | $1,748.41 | $59.75 |
| Bangladesh | Human Papillomavirus | $95,992,831.87 | $629,288,247.11 | $5.56 | $12,172,452,651.93 | $125.81 | $763.59 | $13.08 |
| Bangladesh | Japanese Encephalitis | $164,805,534.35 | $1,504,990,369.87 | $8.13 | $1,566,955,240.12 | $8.51 | $10,285.05 | $111.31 |
| Bangladesh | Measles | $124,290,669.41 | $24,909,167,267.25 | $199.41 | $45,196,882,317.45 | $362.64 | $262.42 | $3.63 |
| Bangladesh | Pneumococcal Conjugate Vaccine | $340,605,797.93 | $4,682,345,158.74 | $12.75 | $6,927,226,743.87 | $19.34 | $4,690.96 | $61.57 |
| Bangladesh | Rotavirus | $135,505,893.21 | $243,607,252.85 | $0.80 | $426,952,805.16 | $2.15 | $31,083.35 | $476.35 |
| Bangladesh | Rubella | $54,218,916.78 | $721,687,726.43 | $12.31 | $1,527,406,014.12 | $27.17 | $3,393.36 | $41.93 |
| Bangladesh | Typhoid Conjugate Vaccine | $271,076,929.06 | $1,318,824,800.06 | $3.87 | $1,515,740,935.25 | $4.59 | $17,477.42 | $583.95 |
| Belarus | DTP | $12,470,567.88 | $229,628,157.31 | $17.41 | $333,624,154.10 | $25.75 | $20,790.89 | $281.35 |
| Belarus | Haemophilus influenzae type b | $4,148,901.75 | $15,968,033.51 | $2.85 | $33,886,043.83 | $7.17 | $68,055.98 | $811.23 |
| Belarus | Hepatitis B | $4,152,452.47 | $1,403,866.01 | -$0.66 | $1,069,502,508.17 | $256.56 | $2,158.24 | $63.93 |
| Belarus | Hepatitis B Birth Dose | $4,156,855.96 | $7,473,587.61 | $0.80 | $200,944,906.99 | $47.34 | $11,498.84 | $416.96 |
| Belarus | Human Papillomavirus | $11,196,419.13 | $19,108,629.46 | $0.71 | $1,276,339,491.40 | $113.00 | $4,906.96 | $81.65 |
| Belarus | Measles | $10,040,887.41 | $694,748,227.86 | $68.19 | $2,290,792,083.79 | $227.15 | $2,436.49 | $33.65 |
| Belarus | Pneumococcal Conjugate Vaccine | $11,976,063.00 | $60,603,016.68 | $4.06 | $17,219,017.37 | $0.44 | $390,056.41 | $4,596.24 |
| Belarus | Rotavirus | $8,610,940.37 | $4,066,348.89 | -$0.53 | $728,522.01 | -$0.92 | $6,628,719.03 | $24,368.87 |
| Belarus | Rubella | $3,096,545.28 | $23,061,258.62 | $6.45 | $88,512,592.28 | $27.58 | $19,444.39 | $308.84 |
| Belize | DTP | $1,950,187.28 | $55,477,000.88 | $27.45 | $82,599,241.99 | $41.35 | $12,037.17 | $164.79 |
| Belize | Haemophilus influenzae type b | $701,985.37 | $6,047,135.52 | $7.61 | $18,628,356.97 | $25.54 | $19,226.90 | $247.29 |
| Belize | Hepatitis B | $653,869.48 | $6,463.87 | -$0.99 | $16,548,089.47 | $24.31 | $20,150.38 | $358.81 |
| Belize | Hepatitis B Birth Dose | $648,036.54 | $1,945.48 | -$1.00 | $2,930,460.53 | $3.52 | $112,826.44 | $1,024.27 |
| Belize | Human Papillomavirus | $412,782.71 | $21,183.31 | -$0.95 | $151,360,327.11 | $365.68 | $1,397.14 | $28.25 |
| Belize | Measles | $1,811,958.10 | $90,766,732.40 | $49.09 | $323,390,681.05 | $177.48 | $2,857.26 | $38.45 |
| Belize | Pneumococcal Conjugate Vaccine | $2,866,984.59 | $22,377,491.85 | $6.81 | $11,102,928.79 | $2.87 | $132,729.45 | $1,656.60 |
| Belize | Rotavirus | $2,316,428.94 | $1,068,728.69 | -$0.54 | $1,894,677.37 | -$0.18 | $628,352.67 | $7,998.64 |
| Belize | Rubella | $506,129.34 | $4,353,262.32 | $7.60 | $14,289,671.51 | $27.23 | $18,150.65 | $266.33 |
| Belize | Typhoid Conjugate Vaccine | $1,334,790.88 | $3,942,317.18 | $1.95 | $8,663,296.32 | $5.49 | $79,473.59 | $1,743.54 |
| Benin | Cholera | $3,966,505.80 | $350,307.06 | -$0.91 | $556,004.62 | -$0.86 | $299,968.78 | $8,728.43 |
| Benin | DTP | $13,882,731.57 | $1,180,264,410.69 | $84.02 | $763,240,198.00 | $53.98 | $747.82 | $12.34 |
| Benin | Haemophilus influenzae type b | $4,238,674.10 | $368,171,935.52 | $85.86 | $636,188,267.58 | $149.09 | $273.97 | $4.29 |
| Benin | Hepatitis B | $4,238,674.10 | $3,466,344.32 | -$0.18 | $2,391,956,542.88 | $563.32 | $72.87 | $2.24 |
| Benin | Hepatitis B Birth Dose | $4,964,919.34 | $33,074,159.52 | $5.66 | $356,411,193.45 | $70.79 | $573.02 | $25.74 |
| Benin | Human Papillomavirus | $16,345,073.92 | $24,838,397.51 | $0.52 | $426,934,406.60 | $25.12 | $1,615.46 | $38.38 |
| Benin | Measles | $11,686,565.59 | $3,877,378,389.22 | $330.78 | $6,671,292,223.86 | $569.85 | $72.19 | $1.16 |
| Benin | Meningococcal A | $13,463,136.86 | $81,547,011.90 | $5.06 | $148,834,454.65 | $10.05 | $3,718.02 | $57.95 |
| Benin | Meningococcal C, W, Y, and X | $20,341,213.61 | $22,282,383.59 | $0.10 | $40,521,779.61 | $0.99 | $20,681.52 | $323.31 |
| Benin | Pneumococcal Conjugate Vaccine | $41,834,592.23 | $355,556,679.09 | $7.50 | $561,701,512.42 | $12.43 | $3,060.82 | $47.32 |
| Benin | Rotavirus | $14,253,066.49 | $151,027,092.70 | $9.60 | $266,664,037.08 | $17.71 | $2,198.08 | $43.80 |
| Benin | Rubella | $4,702,797.02 | $58,351,616.19 | $11.41 | $133,890,305.11 | $27.47 | $1,446.10 | $17.18 |
| Benin | Typhoid Conjugate Vaccine | $29,379,502.42 | $602,546,827.96 | $19.51 | $943,975,594.57 | $31.13 | $1,295.40 | $34.24 |
| Benin | Yellow Fever | $6,443,972.63 | $2,362,449.19 | -$0.63 | $647,343,033.12 | $99.46 | $409.36 | $10.26 |
| Bhutan | DTP | $1,268,441.93 | $44,831,565.34 | $34.34 | $57,848,660.30 | $44.61 | $4,440.59 | $60.88 |
| Bhutan | Haemophilus influenzae type b | $422,387.64 | $9,026,890.29 | $20.37 | $26,144,584.38 | $60.90 | $3,268.78 | $43.48 |
| Bhutan | Hepatitis B | $411,916.77 | $90,352.89 | -$0.78 | $111,295,981.03 | $269.19 | $748.84 | $19.28 |
| Bhutan | Hepatitis B Birth Dose | $387,773.34 | $329,902.60 | -$0.15 | $13,205,869.18 | $33.06 | $5,950.09 | $179.26 |
| Bhutan | Human Papillomavirus | $1,006,969.74 | $6,860,054.25 | $5.81 | $300,369,832.65 | $297.29 | $673.19 | $10.19 |
| Bhutan | Japanese Encephalitis | $503,466.45 | $1,445,570.59 | $1.87 | $2,798,084.50 | $4.56 | $39,018.09 | $347.67 |
| Bhutan | Measles | $975,359.01 | $142,661,642.33 | $145.27 | $464,764,442.87 | $475.51 | $424.79 | $6.00 |
| Bhutan | Pneumococcal Conjugate Vaccine | $2,463,476.44 | $12,652,314.87 | $4.14 | $20,741,655.14 | $7.42 | $24,044.71 | $315.04 |
| Bhutan | Rotavirus | $1,170,745.51 | $593,477.23 | -$0.49 | $1,167,236.66 | $0.00 | $217,500.32 | $3,012.35 |
| Bhutan | Rubella | $363,528.52 | $1,275,070.46 | $2.51 | $4,094,611.26 | $10.26 | $17,997.48 | $227.64 |
| Bhutan | Typhoid Conjugate Vaccine | $1,153,698.87 | $2,983,963.35 | $1.59 | $4,115,788.77 | $2.57 | $58,755.09 | $998.94 |
| Bolivia | DTP | $17,886,215.22 | $2,153,209,641.17 | $119.38 | $2,018,382,796.08 | $111.85 | $1,462.43 | $21.59 |
| Bolivia | Haemophilus influenzae type b | $5,227,076.00 | $295,950,521.51 | $55.62 | $739,164,697.44 | $140.41 | $1,168.41 | $16.29 |
| Bolivia | Hepatitis B | $5,227,076.00 | $322,994.04 | -$0.94 | $356,823,786.05 | $67.26 | $2,420.37 | $78.17 |
| Bolivia | Hepatitis B Birth Dose | $2,211,382.25 | $2,153,901.32 | -$0.03 | $53,677,118.18 | $23.27 | $6,513.84 | $275.81 |
| Bolivia | Human Papillomavirus | $8,198,071.61 | $57,221,327.77 | $5.98 | $1,562,011,802.56 | $189.53 | $863.93 | $21.88 |
| Bolivia | Measles | $14,300,096.76 | $2,275,704,866.93 | $158.14 | $5,291,917,266.88 | $369.06 | $446.12 | $6.59 |
| Bolivia | Pneumococcal Conjugate Vaccine | $41,257,026.39 | $444,942,930.28 | $9.78 | $853,909,948.41 | $19.70 | $7,970.06 | $107.77 |
| Bolivia | Rotavirus | $19,080,461.69 | $48,914,639.90 | $1.56 | $96,438,174.46 | $4.05 | $32,640.26 | $502.63 |
| Bolivia | Rubella | $4,482,915.17 | $18,312,184.09 | $3.08 | $51,034,299.20 | $10.38 | $14,515.83 | $212.23 |
| Bolivia | Typhoid Conjugate Vaccine | $18,254,108.24 | $158,482,089.80 | $7.68 | $242,724,621.75 | $12.30 | $12,052.21 | $366.95 |
| Bosnia and Herzegovina | DTP | $2,131,088.30 | $54,963,728.85 | $24.79 | $89,288,910.10 | $40.90 | $14,194.00 | $183.53 |
| Bosnia and Herzegovina | Haemophilus influenzae type b | $672,838.17 | $3,909,944.27 | $4.81 | $10,015,708.53 | $13.89 | $39,922.94 | $484.00 |
| Bosnia and Herzegovina | Hepatitis B | $721,847.96 | $259,749.43 | -$0.64 | $465,846,040.19 | $644.35 | $921.48 | $23.91 |
| Bosnia and Herzegovina | Hepatitis B Birth Dose | $627,002.33 | $1,058,354.49 | $0.69 | $52,616,576.30 | $82.92 | $7,023.73 | $193.68 |
| Bosnia and Herzegovina | Human Papillomavirus | $1,758,634.54 | $5,401,937.00 | $2.07 | $470,167,692.84 | $266.35 | $2,270.11 | $35.12 |
| Bosnia and Herzegovina | Measles | $1,679,507.29 | $209,931,651.26 | $124.00 | $746,703,931.36 | $443.60 | $1,342.17 | $16.79 |
| Bosnia and Herzegovina | Pneumococcal Conjugate Vaccine | $2,929,971.51 | $16,131,301.61 | $4.51 | $3,761,463.66 | $0.28 | $473,338.43 | $5,477.46 |
| Bosnia and Herzegovina | Rotavirus | $1,268,223.64 | $1,101,734.92 | -$0.13 | $709,413.49 | -$0.44 | $1,086,329.66 | $7,846.44 |
| Bosnia and Herzegovina | Rubella | $561,955.44 | $4,693,425.03 | $7.35 | $19,567,529.28 | $33.82 | $17,141.39 | $231.21 |
| Burkina Faso | Cholera | $5,960,848.56 | $257.90 | -$1.00 | $6,159.59 | -$1.00 | $22,691,649.00 | $1,151,459.73 |
| Burkina Faso | DTP | $30,217,113.05 | $974,350,670.07 | $31.24 | $576,855,185.56 | $18.09 | $1,249.85 | $20.53 |
| Burkina Faso | Haemophilus influenzae type b | $9,800,861.19 | $361,392,537.78 | $35.87 | $545,219,335.20 | $54.63 | $429.05 | $6.68 |
| Burkina Faso | Hepatitis B | $9,800,861.19 | $2,024,013.93 | -$0.79 | $1,350,942,460.78 | $136.84 | $173.16 | $5.35 |
| Burkina Faso | Hepatitis B Birth Dose | $8,178,276.25 | $23,836,457.19 | $1.91 | $225,366,145.57 | $26.56 | $855.01 | $38.05 |
| Burkina Faso | Human Papillomavirus | $28,451,578.92 | $64,460,885.33 | $1.27 | $799,279,370.20 | $27.09 | $842.95 | $23.83 |
| Burkina Faso | Measles | $22,995,740.93 | $4,052,829,685.32 | $175.24 | $6,322,817,025.68 | $273.96 | $86.75 | $1.43 |
| Burkina Faso | Meningococcal A | $40,264,744.86 | $123,571,548.19 | $2.07 | $217,926,426.37 | $4.41 | $4,330.14 | $66.49 |
| Burkina Faso | Meningococcal C, W, Y, and X | $77,437,305.05 | $47,969,505.02 | -$0.38 | $84,894,763.67 | $0.10 | $21,233.19 | $329.31 |
| Burkina Faso | Pneumococcal Conjugate Vaccine | $77,623,353.45 | $370,607,112.40 | $3.77 | $469,241,301.38 | $5.05 | $3,939.63 | $59.85 |
| Burkina Faso | Rotavirus | $48,473,831.28 | $222,576,017.89 | $3.59 | $352,990,175.64 | $6.28 | $3,275.91 | $65.24 |
| Burkina Faso | Rubella | $11,273,635.45 | $22,111,929.24 | $0.96 | $49,573,001.89 | $3.40 | $5,439.55 | $76.41 |
| Burkina Faso | Typhoid Conjugate Vaccine | $56,915,570.80 | $410,164,142.72 | $6.21 | $555,658,875.13 | $8.76 | $2,414.17 | $68.59 |
| Burkina Faso | Yellow Fever | $18,970,028.38 | $3,415,697.99 | -$0.82 | $620,850,253.53 | $31.73 | $728.62 | $19.54 |
| Burundi | Cholera | $8,057,804.77 | $222,184.18 | -$0.97 | $362,691.43 | -$0.95 | $193,269.49 | $5,266.57 |
| Burundi | DTP | $18,764,143.25 | $295,285,148.80 | $14.74 | $221,006,493.73 | $10.78 | $757.38 | $11.97 |
| Burundi | Haemophilus influenzae type b | $6,031,815.74 | $82,849,563.07 | $12.74 | $157,453,522.18 | $25.10 | $341.80 | $5.41 |
| Burundi | Hepatitis B | $6,031,815.74 | $524,028.84 | -$0.91 | $216,904,087.83 | $34.96 | $248.12 | $8.04 |
| Burundi | Hepatitis B Birth Dose | $390,560.57 | $210,252.36 | -$0.46 | $2,362,250.46 | $5.05 | $1,369.64 | $57.76 |
| Burundi | Human Papillomavirus | $20,726,504.41 | $13,279,077.36 | -$0.36 | $248,382,842.67 | $10.98 | $728.55 | $31.59 |
| Burundi | Measles | $19,325,047.63 | $466,924,695.16 | $23.16 | $911,692,053.30 | $46.18 | $188.98 | $3.03 |
| Burundi | Pneumococcal Conjugate Vaccine | $48,337,612.77 | $94,272,847.84 | $0.95 | $132,065,117.02 | $1.73 | $3,266.23 | $50.36 |
| Burundi | Rotavirus | $20,411,637.67 | $25,005,247.15 | $0.23 | $42,726,403.31 | $1.09 | $4,262.63 | $78.38 |
| Burundi | Rubella | $7,498,918.99 | $6,424,629.87 | -$0.14 | $19,524,739.64 | $1.60 | $3,415.93 | $45.81 |
| Burundi | Typhoid Conjugate Vaccine | $33,150,240.76 | $116,896,956.97 | $2.53 | $195,868,007.56 | $4.91 | $1,463.40 | $34.95 |
| Burundi | Yellow Fever | $4,623,300.23 | $47,518.05 | -$0.99 | $9,860,276.03 | $1.13 | $3,963.85 | $115.78 |
| Cabo Verde | DTP | $2,394,031.69 | $36,251,919.73 | $14.14 | $54,179,017.37 | $21.63 | $12,367.07 | $163.75 |
| Cabo Verde | Haemophilus influenzae type b | $823,210.87 | $4,723,830.50 | $4.74 | $16,081,242.36 | $18.53 | $14,291.53 | $187.37 |
| Cabo Verde | Hepatitis B | $803,155.90 | $125,756.66 | -$0.84 | $254,135,374.58 | $315.42 | $881.03 | $22.42 |
| Cabo Verde | Hepatitis B Birth Dose | $823,752.84 | $2,315,777.74 | $1.81 | $60,877,650.61 | $72.90 | $3,770.71 | $133.76 |
| Cabo Verde | Human Papillomavirus | $868,343.83 | $6,659,859.29 | $6.67 | $249,445,458.95 | $286.27 | $1,006.81 | $16.95 |
| Cabo Verde | Measles | $1,902,150.20 | $106,611,849.18 | $55.05 | $399,918,744.40 | $209.25 | $1,324.63 | $17.62 |
| Cabo Verde | Pneumococcal Conjugate Vaccine | $2,170,878.98 | $10,628,531.32 | $3.90 | $10,009,950.04 | $3.61 | $64,237.09 | $837.41 |
| Cabo Verde | Rotavirus | $1,704,159.71 | $586,659.90 | -$0.66 | $1,600,194.49 | -$0.06 | $315,442.14 | $4,326.80 |
| Cabo Verde | Rubella | $557,641.59 | $1,252,786.46 | $1.25 | $4,770,386.07 | $7.55 | $32,594.28 | $453.63 |
| Cabo Verde | Typhoid Conjugate Vaccine | $1,284,663.04 | $9,969,933.87 | $6.76 | $30,636,396.87 | $22.85 | $12,341.60 | $260.76 |
| Cambodia | DTP | $11,939,299.01 | $1,109,404,891.06 | $91.92 | $1,276,068,378.13 | $105.88 | $933.31 | $13.25 |
| Cambodia | Haemophilus influenzae type b | $3,845,013.12 | $242,741,899.12 | $62.13 | $664,055,346.27 | $171.71 | $577.71 | $8.02 |
| Cambodia | Hepatitis B | $3,845,013.12 | $1,845,819.78 | -$0.52 | $2,505,496,730.56 | $650.62 | $153.11 | $5.21 |
| Cambodia | Hepatitis B Birth Dose | $3,569,785.04 | $42,787,906.05 | $10.99 | $967,756,169.73 | $270.10 | $367.84 | $13.47 |
| Cambodia | Human Papillomavirus | $10,225,212.28 | $86,091,744.32 | $7.42 | $3,028,624,089.66 | $295.19 | $343.74 | $5.59 |
| Cambodia | Japanese Encephalitis | $10,284,147.14 | $133,073,997.26 | $11.94 | $221,364,337.11 | $20.52 | $4,627.06 | $46.14 |
| Cambodia | Measles | $10,668,131.77 | $1,671,996,645.82 | $155.73 | $4,719,965,357.03 | $441.44 | $225.68 | $3.24 |
| Cambodia | Pneumococcal Conjugate Vaccine | $31,894,834.09 | $293,563,744.92 | $8.20 | $573,697,226.92 | $16.99 | $5,545.52 | $76.47 |
| Cambodia | Rotavirus | $13,003,100.48 | $17,739,605.28 | $0.36 | $38,955,860.17 | $2.00 | $34,135.66 | $522.25 |
| Cambodia | Rubella | $4,447,278.32 | $31,212,472.86 | $6.02 | $128,758,037.47 | $27.95 | $3,467.48 | $52.73 |
| Cambodia | Typhoid Conjugate Vaccine | $26,793,566.21 | $94,225,665.20 | $2.52 | $179,858,955.80 | $5.71 | $15,286.63 | $335.69 |
| Cameroon | Cholera | $17,763,724.65 | $9,685,321.89 | -$0.45 | $15,807,497.89 | -$0.11 | $60,547.52 | $2,909.41 |
| Cameroon | DTP | $26,924,875.46 | $4,190,319,942.36 | $154.63 | $2,921,144,566.17 | $107.49 | $505.05 | $7.95 |
| Cameroon | Haemophilus influenzae type b | $9,100,305.83 | $850,792,211.65 | $92.49 | $1,589,384,588.68 | $173.65 | $313.79 | $5.12 |
| Cameroon | Hepatitis B | $9,100,305.83 | $6,824,652.18 | -$0.25 | $2,943,881,104.86 | $322.49 | $169.41 | $5.91 |
| Cameroon | Hepatitis B Birth Dose | $4,251,862.30 | $32,523,699.94 | $6.65 | $359,223,574.61 | $83.49 | $636.71 | $29.54 |
| Cameroon | Human Papillomavirus | $27,570,743.66 | $287,869,519.77 | $9.44 | $4,678,054,876.09 | $168.67 | $319.99 | $6.44 |
| Cameroon | Measles | $30,176,873.00 | $6,274,411,334.30 | $206.92 | $11,364,033,137.65 | $375.58 | $145.37 | $2.35 |
| Cameroon | Meningococcal A | $18,406,893.04 | $119,588,292.39 | $5.50 | $233,266,541.44 | $11.67 | $4,247.63 | $66.21 |
| Cameroon | Meningococcal C, W, Y, and X | $10,551,362.87 | $18,938,182.09 | $0.79 | $29,883,409.19 | $1.83 | $18,938.75 | $347.63 |
| Cameroon | Pneumococcal Conjugate Vaccine | $90,894,257.38 | $902,160,509.65 | $8.93 | $1,501,317,395.25 | $15.52 | $3,319.08 | $53.74 |
| Cameroon | Rotavirus | $28,971,943.76 | $339,362,500.13 | $10.71 | $648,673,177.07 | $21.39 | $2,448.27 | $46.16 |
| Cameroon | Rubella | $10,284,523.37 | $50,744,529.59 | $3.93 | $133,220,538.89 | $11.95 | $4,229.62 | $67.71 |
| Cameroon | Typhoid Conjugate Vaccine | $54,296,873.47 | $1,476,118,642.63 | $26.19 | $2,571,230,077.95 | $46.36 | $1,148.27 | $39.52 |
| Cameroon | Yellow Fever | $33,173,245.80 | $26,285,907.60 | -$0.21 | $6,523,226,344.83 | $195.64 | $278.11 | $6.57 |
| Central African Republic | Cholera | $816,326.01 | $17,128.56 | -$0.98 | $22,339.71 | -$0.97 | $450,915.61 | $22,003.08 |
| Central African Republic | DTP | $5,044,150.47 | $189,546,602.45 | $36.58 | $117,090,299.41 | $22.21 | $553.33 | $10.37 |
| Central African Republic | Haemophilus influenzae type b | $1,572,179.73 | $38,944,973.87 | $23.77 | $64,304,338.40 | $39.90 | $312.17 | $5.60 |
| Central African Republic | Hepatitis B | $1,572,179.73 | $384,581.18 | -$0.76 | $162,034,818.25 | $102.06 | $123.88 | $3.93 |
| Central African Republic | Hepatitis B Birth Dose | $207,460.53 | $366,148.73 | $0.76 | $2,857,930.43 | $12.78 | $802.61 | $36.50 |
| Central African Republic | Human Papillomavirus | $7,159,134.40 | $9,610,330.10 | $0.34 | $121,373,914.34 | $15.95 | $687.16 | $11.50 |
| Central African Republic | Measles | $17,123,048.89 | $688,198,640.07 | $39.19 | $1,076,371,840.20 | $61.86 | $197.68 | $3.45 |
| Central African Republic | Meningococcal A | $3,548,496.19 | $3,076,776.10 | -$0.13 | $4,070,476.40 | $0.15 | $10,459.54 | $188.90 |
| Central African Republic | Pneumococcal Conjugate Vaccine | $14,473,193.51 | $45,293,455.64 | $2.13 | $65,870,429.58 | $3.55 | $2,777.59 | $49.05 |
| Central African Republic | Rotavirus | $3,100,293.57 | $19,910,942.08 | $5.42 | $30,151,805.63 | $8.73 | $1,188.69 | $25.77 |
| Central African Republic | Rubella | $673,926.74 | $3,898,119.59 | $4.78 | $7,445,172.92 | $10.05 | $1,009.90 | $11.49 |
| Central African Republic | Typhoid Conjugate Vaccine | $7,447,201.18 | $66,268,675.90 | $7.90 | $99,573,437.85 | $12.37 | $941.93 | $32.52 |
| Central African Republic | Yellow Fever | $9,157,414.37 | $616,498.37 | -$0.93 | $106,790,588.60 | $10.66 | $1,052.87 | $28.72 |
| Chad | Cholera | $59,699,649.42 | $21,010,612.02 | -$0.65 | $31,257,126.74 | -$0.48 | $41,575.33 | $2,381.83 |
| Chad | DTP | $15,014,593.57 | $593,232,046.70 | $38.51 | $383,046,647.09 | $24.51 | $882.11 | $16.15 |
| Chad | Haemophilus influenzae type b | $5,179,978.56 | $587,608,526.44 | $112.44 | $1,042,239,988.25 | $200.21 | $111.99 | $1.95 |
| Chad | Hepatitis B | $5,179,978.56 | $2,212,596.06 | -$0.57 | $1,612,484,413.74 | $310.29 | $72.38 | $2.48 |
| Chad | Hepatitis B Birth Dose | $1,428,394.08 | $13,046,579.08 | $8.13 | $124,168,032.18 | $85.93 | $240.44 | $12.43 |
| Chad | Human Papillomavirus | $20,014,920.84 | $16,212,285.41 | -$0.19 | $219,118,219.85 | $9.95 | $1,947.84 | $64.47 |
| Chad | Measles | $45,199,089.77 | $4,603,278,709.77 | $100.84 | $7,864,491,321.13 | $173.00 | $128.58 | $2.29 |
| Chad | Meningococcal A | $33,747,114.78 | $107,666,154.05 | $2.19 | $205,732,766.35 | $5.10 | $3,497.01 | $58.38 |
| Chad | Meningococcal C, W, Y, and X | $65,774,399.55 | $36,629,155.61 | -$0.44 | $68,729,223.15 | $0.04 | $19,899.62 | $331.56 |
| Chad | Pneumococcal Conjugate Vaccine | $36,793,211.04 | $391,839,060.85 | $9.65 | $608,391,562.45 | $15.54 | $1,290.90 | $22.05 |
| Chad | Rotavirus | $11,481,589.93 | $245,452,629.29 | $20.38 | $420,979,409.74 | $35.67 | $582.17 | $14.92 |
| Chad | Rubella | $2,766,048.98 | $26,234,331.37 | $8.48 | $55,383,526.80 | $19.02 | $1,035.74 | $11.99 |
| Chad | Typhoid Conjugate Vaccine | $30,290,101.65 | $597,353,691.44 | $18.72 | $937,453,165.37 | $29.95 | $701.75 | $27.03 |
| Chad | Yellow Fever | $47,569,256.11 | $1,997,401.72 | -$0.96 | $468,635,903.49 | $8.85 | $2,290.85 | $65.80 |
| China | DTP | $844,581,510.62 | $61,030,485,018.42 | $71.26 | $118,545,799,857.86 | $139.36 | $8,548.96 | $109.72 |
| China | Haemophilus influenzae type b | $170,503,225.57 | $10,530,122,072.50 | $60.76 | $52,348,364,067.87 | $306.02 | $4,169.77 | $50.56 |
| China | Hepatitis B | $279,969,775.79 | $481,867,966.56 | $0.72 | $1,609,335,221,819.77 | $5,747.25 | $208.02 | $5.44 |
| China | Hepatitis B Birth Dose | $268,322,556.86 | $7,207,730,552.52 | $25.86 | $282,459,392,048.47 | $1,051.69 | $1,136.02 | $36.81 |
| China | Human Papillomavirus | $1,219,481,949.84 | $7,023,753,166.26 | $4.76 | $472,251,540,142.76 | $386.26 | $3,327.71 | $58.88 |
| China | Japanese Encephalitis | $401,211,658.55 | $21,300,253,576.89 | $52.09 | $59,192,403,616.37 | $146.53 | $8,101.12 | $70.18 |
| China | Measles | $656,661,320.68 | $209,389,630,749.51 | $317.87 | $961,465,842,812.54 | $1,463.17 | $816.13 | $10.69 |
| China | Pneumococcal Conjugate Vaccine | $1,028,662,717.90 | $23,227,140,507.50 | $21.58 | $50,584,496,992.17 | $48.18 | $26,033.82 | $318.76 |
| China | Rotavirus | $625,323,769.22 | $1,241,559,086.02 | $0.99 | $2,766,826,107.28 | $3.42 | $289,337.97 | $3,165.31 |
| China | Rubella | $260,032,533.67 | $1,029,411,292.29 | $2.96 | $7,085,008,281.59 | $26.25 | $43,889.66 | $1,007.40 |
| Colombia | DTP | $64,465,099.15 | $2,439,896,842.36 | $36.85 | $3,295,926,863.08 | $50.13 | $8,453.00 | $109.49 |
| Colombia | Haemophilus influenzae type b | $22,216,328.67 | $446,188,206.48 | $19.08 | $1,275,195,992.20 | $56.40 | $7,525.51 | $94.34 |
| Colombia | Hepatitis B | $21,651,109.15 | $5,816,357.65 | -$0.73 | $3,129,965,452.18 | $143.56 | $2,989.18 | $99.80 |
| Colombia | Hepatitis B Birth Dose | $20,686,344.09 | $19,439,478.03 | -$0.06 | $738,477,846.73 | $34.70 | $12,096.98 | $422.48 |
| Colombia | Human Papillomavirus | $38,211,598.05 | $106,689,404.49 | $1.79 | $4,680,585,966.82 | $121.49 | $3,477.88 | $85.57 |
| Colombia | Measles | $94,532,527.09 | $12,399,832,071.87 | $130.17 | $40,975,784,688.87 | $432.46 | $996.82 | $13.29 |
| Colombia | Pneumococcal Conjugate Vaccine | $282,831,143.30 | $1,305,688,443.91 | $3.62 | $1,309,723,738.44 | $3.63 | $93,265.87 | $1,162.55 |
| Colombia | Rotavirus | $162,258,804.33 | $133,575,518.00 | -$0.18 | $216,840,545.64 | $0.34 | $323,110.63 | $3,999.07 |
| Colombia | Rubella | $22,976,953.68 | $256,853,414.46 | $10.18 | $943,197,263.84 | $40.05 | $10,418.40 | $155.70 |
| Colombia | Yellow Fever | $39,455,526.38 | $37,971,432.69 | -$0.04 | $6,790,087,350.88 | $171.09 | $2,509.58 | $55.95 |
| Comoros | DTP | $2,410,906.32 | $137,000,464.88 | $55.83 | $101,801,234.23 | $41.23 | $1,273.12 | $19.10 |
| Comoros | Haemophilus influenzae type b | $697,432.59 | $23,478,149.99 | $32.66 | $45,422,481.78 | $64.13 | $824.45 | $12.37 |
| Comoros | Hepatitis B | $697,432.59 | $106,945.40 | -$0.85 | $74,542,265.25 | $105.88 | $502.38 | $14.94 |
| Comoros | Human Papillomavirus | $1,646,680.64 | $4,178,230.38 | $1.54 | $89,668,850.51 | $53.45 | $990.84 | $35.49 |
| Comoros | Measles | $2,158,198.56 | $101,366,130.65 | $45.97 | $186,278,523.57 | $85.31 | $622.43 | $9.45 |
| Comoros | Pneumococcal Conjugate Vaccine | $3,412,120.35 | $14,440,782.90 | $3.23 | $24,662,601.15 | $6.23 | $7,366.81 | $108.86 |
| Comoros | Rotavirus | $1,513,895.29 | $2,202,165.01 | $0.45 | $3,979,813.81 | $1.63 | $20,254.77 | $343.34 |
| Comoros | Rubella | $629,036.69 | $942,177.77 | $0.50 | -$2,763,283.98 | -$5.39 | -$12,579.59 | $519.64 |
| Congo, DR | Cholera | $109,855,907.42 | $49,179,688.83 | -$0.55 | $70,672,217.00 | -$0.36 | $26,888.05 | $863.99 |
| Congo, DR | DTP | $92,843,739.91 | $6,842,931,914.36 | $72.70 | $4,037,462,458.14 | $42.49 | $391.55 | $6.37 |
| Congo, DR | Haemophilus influenzae type b | $29,228,803.06 | $1,539,657,710.48 | $51.68 | $2,428,634,481.88 | $82.09 | $204.70 | $3.23 |
| Congo, DR | Hepatitis B | $29,228,803.06 | $6,277,071.20 | -$0.79 | $3,714,165,115.08 | $126.07 | $133.85 | $4.66 |
| Congo, DR | Hepatitis B Birth Dose | $4,841,244.01 | $16,832,372.64 | $2.48 | $150,425,890.74 | $30.07 | $512.21 | $23.89 |
| Congo, DR | Human Papillomavirus | $87,094,513.19 | $186,466,162.35 | $1.14 | $2,198,525,420.05 | $24.24 | $660.17 | $16.73 |
| Congo, DR | Measles | $240,055,372.51 | $11,886,140,801.05 | $48.51 | $18,267,522,851.11 | $75.10 | $223.71 | $3.57 |
| Congo, DR | Pneumococcal Conjugate Vaccine | $316,572,401.22 | $1,457,129,054.00 | $3.60 | $2,052,702,132.58 | $5.48 | $2,625.27 | $41.04 |
| Congo, DR | Rotavirus | $143,752,413.40 | $602,767,088.37 | $3.19 | $967,681,689.76 | $5.73 | $2,525.38 | $48.90 |
| Congo, DR | Rubella | $20,387,781.66 | $318,387,261.69 | $14.62 | $680,694,621.89 | $32.39 | $501.15 | $5.85 |
| Congo, DR | Typhoid Conjugate Vaccine | $54,765,928.18 | $161,010,016.63 | $1.94 | $200,320,889.61 | $2.66 | $4,344.19 | $71.07 |
| Congo, DR | Yellow Fever | $228,478,563.29 | $17,764,968.37 | -$0.92 | $4,078,071,391.97 | $16.85 | $955.81 | $23.69 |
| Congo, Rep. | Cholera | $11,898,401.03 | $4,986,426.06 | -$0.58 | $7,956,506.38 | -$0.33 | $119,775.15 | $5,091.86 |
| Congo, Rep. | DTP | $12,295,809.01 | $2,614,796,278.45 | $211.66 | $1,798,707,227.65 | $145.29 | $560.40 | $8.57 |
| Congo, Rep. | Haemophilus influenzae type b | $4,042,932.99 | $167,293,810.37 | $40.38 | $305,316,870.82 | $74.52 | $1,084.91 | $16.47 |
| Congo, Rep. | Hepatitis B | $4,038,748.95 | $1,410,886.32 | -$0.65 | $1,374,759,600.73 | $339.39 | $240.66 | $8.40 |
| Congo, Rep. | Hepatitis B Birth Dose | $2,491,892.29 | $14,401,470.14 | $4.78 | $153,018,224.79 | $60.41 | $1,290.61 | $58.44 |
| Congo, Rep. | Human Papillomavirus | $9,279,846.17 | $38,102,822.88 | $3.11 | $585,564,811.73 | $62.10 | $1,257.75 | $27.15 |
| Congo, Rep. | Measles | $9,644,449.31 | $1,753,842,828.75 | $180.85 | $3,054,555,556.57 | $315.72 | $257.27 | $4.01 |
| Congo, Rep. | Pneumococcal Conjugate Vaccine | $29,153,255.87 | $161,696,973.84 | $4.55 | $266,743,453.83 | $8.15 | $8,977.02 | $135.14 |
| Congo, Rep. | Rotavirus | $9,659,542.62 | $49,570,785.00 | $4.13 | $90,256,135.22 | $8.34 | $8,681.99 | $159.65 |
| Congo, Rep. | Rubella | $3,427,385.39 | $41,792,952.70 | $11.19 | $99,568,697.93 | $28.05 | $2,781.72 | $35.53 |
| Congo, Rep. | Typhoid Conjugate Vaccine | $13,633,257.48 | $79,494,058.70 | $4.83 | $125,936,510.33 | $8.24 | $8,615.14 | $172.74 |
| Congo, Rep. | Yellow Fever | $16,509,360.28 | $759,147.70 | -$0.95 | $405,751,954.01 | $23.58 | $3,404.28 | $95.32 |
| Cote d'Ivoire | Cholera | $15,312,059.29 | $506,369.20 | -$0.97 | $1,017,479.90 | -$0.93 | $1,526,926.97 | $87,160.81 |
| Cote d'Ivoire | DTP | $58,376,117.12 | $6,680,987,774.37 | $113.45 | $5,424,448,352.63 | $91.92 | $1,066.60 | $17.34 |
| Cote d'Ivoire | Haemophilus influenzae type b | $18,692,919.70 | $855,494,100.60 | $44.77 | $1,857,410,216.59 | $98.36 | $997.37 | $16.60 |
| Cote d'Ivoire | Hepatitis B | $18,692,919.70 | $6,768,077.95 | -$0.64 | $5,663,470,465.66 | $301.97 | $327.10 | $11.23 |
| Cote d'Ivoire | Hepatitis B Birth Dose | $18,754,362.99 | $126,977,596.57 | $5.77 | $1,545,652,171.13 | $81.42 | $1,203.78 | $53.40 |
| Cote d'Ivoire | Human Papillomavirus | $46,585,184.29 | $425,225,512.19 | $8.13 | $9,119,476,600.95 | $194.76 | $519.19 | $11.46 |
| Cote d'Ivoire | Measles | $54,320,391.41 | $16,279,576,674.23 | $298.70 | $34,916,827,750.32 | $641.79 | $154.14 | $2.59 |
| Cote d'Ivoire | Meningococcal A | $26,461,038.62 | $78,937,633.39 | $1.98 | $148,373,247.07 | $4.61 | $17,780.80 | $319.39 |
| Cote d'Ivoire | Pneumococcal Conjugate Vaccine | $110,007,565.88 | $838,401,221.11 | $6.62 | $1,540,126,605.53 | $13.00 | $7,082.91 | $115.90 |
| Cote d'Ivoire | Rotavirus | $85,080,311.17 | $459,730,155.31 | $4.40 | $1,016,528,005.06 | $10.95 | $8,299.34 | $171.25 |
| Cote d'Ivoire | Rubella | $16,642,784.10 | $72,316,256.91 | $3.35 | $232,398,442.01 | $12.96 | $7,083.00 | $113.62 |
| Cote d'Ivoire | Typhoid Conjugate Vaccine | $77,507,388.86 | $1,136,763,138.82 | $13.67 | $2,302,564,169.98 | $28.71 | $3,397.58 | $92.30 |
| Cote d'Ivoire | Yellow Fever | $63,124,598.06 | $33,859,084.13 | -$0.46 | $10,120,350,337.13 | $159.32 | $619.33 | $15.64 |
| Cuba | DTP | $18,809,857.22 | $256,917,156.17 | $12.66 | $2,714,220,415.39 | $143.30 | $32,857.59 | $423.34 |
| Cuba | Haemophilus influenzae type b | $6,125,596.41 | $32,497,103.42 | $4.31 | $637,137,694.35 | $103.01 | $45,616.00 | $508.78 |
| Cuba | Hepatitis B | $6,125,596.41 | $197,059.26 | -$0.97 | $3,512,377,791.72 | $572.39 | $8,274.64 | $271.96 |
| Cuba | Hepatitis B Birth Dose | $6,125,594.76 | $4,652,766.30 | -$0.24 | $1,186,683,400.64 | $192.73 | $24,491.51 | $914.36 |
| Cuba | Human Papillomavirus | $9,113,822.68 | $113,963.90 | -$0.99 | $11,679,754,850.29 | $1,280.54 | $3,564.85 | $60.48 |
| Cuba | Measles | $14,951,112.31 | $1,587,554,735.76 | $105.18 | $38,827,772,272.28 | $2,595.98 | $1,827.09 | $23.70 |
| Cuba | Pneumococcal Conjugate Vaccine | $17,601,909.68 | $93,481,775.72 | $4.31 | $415,061,299.05 | $22.58 | $193,338.11 | $2,281.65 |
| Cuba | Rotavirus | $17,808,703.75 | $7,915,622.74 | -$0.56 | $40,240,553.97 | $1.26 | $2,017,915.78 | $16,382.65 |
| Cuba | Rubella | $4,794,686.28 | $36,805,700.83 | $6.68 | $890,359,335.10 | $184.70 | $25,550.36 | $376.80 |
| Djibouti | DTP | $2,059,618.32 | $200,192,518.87 | $96.20 | $225,556,491.29 | $108.51 | $1,585.72 | $24.15 |
| Djibouti | Haemophilus influenzae type b | $656,847.85 | $35,394,095.30 | $52.88 | $101,625,111.33 | $153.72 | $1,122.48 | $16.32 |
| Djibouti | Hepatitis B | $656,847.85 | $249,041.60 | -$0.62 | $262,218,446.64 | $398.21 | $435.03 | $12.67 |
| Djibouti | Hepatitis B Birth Dose | $686,237.24 | $2,228,566.63 | $2.25 | $49,152,308.88 | $70.63 | $2,425.70 | $103.62 |
| Djibouti | Human Papillomavirus | $2,169,238.30 | $8,170,440.52 | $2.77 | $247,341,448.10 | $113.02 | $1,580.46 | $28.95 |
| Djibouti | Measles | $3,171,548.89 | $618,021,668.65 | $193.86 | $1,867,900,168.11 | $587.96 | $295.67 | $4.64 |
| Djibouti | Pneumococcal Conjugate Vaccine | $3,375,373.42 | $40,901,568.08 | $11.12 | $90,739,011.54 | $25.88 | $6,458.59 | $92.20 |
| Djibouti | Rotavirus | $2,189,746.59 | $7,912,084.51 | $2.61 | $23,098,218.17 | $9.55 | $16,449.31 | $282.52 |
| Djibouti | Rubella | $296,642.46 | $6,210,114.40 | $19.93 | $14,527,123.02 | $47.97 | $3,387.69 | $30.19 |
| Djibouti | Typhoid Conjugate Vaccine | $1,732,523.58 | $10,340,342.56 | $4.97 | $26,281,162.57 | $14.17 | $11,713.77 | $246.54 |
| Dominica | DTP | $345,474.14 | $0.00 | -$1.00 | $0.00 | -$1.00 | . | . |
| Dominica | Hepatitis B | $110,176.89 | $1,295.72 | -$0.99 | $793,866.36 | $6.21 | $101,725.74 | $1,694.25 |
| Dominica | Hepatitis B Birth Dose | $121,358.27 | $549.23 | -$1.00 | $642,573.29 | $4.29 | $138,298.62 | $1,999.66 |
| Dominica | Human Papillomavirus | $109,266.05 | $633,467.14 | $4.80 | $43,542,426.70 | $397.50 | $1,827.43 | $32.57 |
| Dominica | Measles | $270,269.18 | $5,688,578.08 | $20.05 | $22,831,934.16 | $83.48 | $8,655.29 | $94.46 |
| Dominica | Rubella | $72,608.95 | $105,760.58 | $0.46 | $977,386.20 | $12.46 | $55,652.00 | $690.76 |
| Ecuador | DTP | $23,776,564.98 | $1,906,744,545.11 | $79.19 | $2,381,186,542.48 | $99.15 | $3,866.14 | $50.42 |
| Ecuador | Haemophilus influenzae type b | $8,351,766.15 | $215,233,653.28 | $24.77 | $607,008,796.80 | $71.68 | $5,318.90 | $64.90 |
| Ecuador | Hepatitis B | $7,832,677.09 | $1,265,196.08 | -$0.84 | $981,909,561.35 | $124.36 | $3,088.29 | $99.86 |
| Ecuador | Hepatitis B Birth Dose | $7,451,202.32 | $10,748,972.30 | $0.44 | $393,164,332.57 | $51.77 | $7,325.15 | $238.52 |
| Ecuador | Human Papillomavirus | $38,415,143.69 | $81,797,002.39 | $1.13 | $3,796,121,932.30 | $97.82 | $3,894.72 | $84.18 |
| Ecuador | Measles | $31,754,960.66 | $2,904,181,153.69 | $90.46 | $8,556,048,564.34 | $268.44 | $1,436.44 | $18.97 |
| Ecuador | Pneumococcal Conjugate Vaccine | $102,012,266.25 | $520,651,906.36 | $4.10 | $673,773,709.08 | $5.60 | $58,532.71 | $720.62 |
| Ecuador | Rotavirus | $62,226,445.38 | $56,141,244.62 | -$0.10 | $100,369,517.22 | $0.61 | $239,746.51 | $3,104.56 |
| Ecuador | Rubella | $8,967,555.16 | $77,435,066.98 | $7.64 | $260,586,166.08 | $28.06 | $13,109.88 | $194.79 |
| Ecuador | Yellow Fever | $15,132,666.32 | $3,342,065.48 | -$0.78 | $636,068,765.30 | $41.03 | $9,211.34 | $204.93 |
| Egypt | DTP | $190,120,056.49 | $19,444,906,512.05 | $101.28 | $13,706,165,572.18 | $71.09 | $2,060.64 | $28.92 |
| Egypt | Haemophilus influenzae type b | $62,710,352.55 | $1,512,223,660.44 | $23.11 | $2,633,632,072.95 | $41.00 | $3,537.21 | $48.04 |
| Egypt | Hepatitis B | $63,316,955.36 | $16,310,716.53 | -$0.74 | $18,847,853,978.91 | $296.67 | $499.02 | $16.82 |
| Egypt | Hepatitis B Birth Dose | $61,087,992.90 | $199,864,048.65 | $2.27 | $2,784,890,707.01 | $44.59 | $3,258.60 | $139.21 |
| Egypt | Human Papillomavirus | $93,834,690.18 | $177,792,492.51 | $0.89 | $2,933,728,465.16 | $30.26 | $4,736.67 | $75.01 |
| Egypt | Measles | $147,854,720.96 | $15,262,226,986.21 | $102.22 | $24,988,808,488.38 | $168.01 | $878.92 | $12.39 |
| Egypt | Pneumococcal Conjugate Vaccine | $231,155,916.08 | $4,184,383,404.35 | $17.10 | $1,444,075,044.59 | $5.25 | $23,709.66 | $319.13 |
| Egypt | Rotavirus | $142,007,119.76 | $445,285,157.53 | $2.14 | $742,357,871.50 | $4.23 | $28,333.94 | $438.65 |
| Egypt | Rubella | $54,209,751.22 | $385,177,603.16 | $6.11 | $847,475,494.64 | $14.63 | $9,501.97 | $117.48 |
| El Salvador | DTP | $8,523,968.15 | $285,398,118.41 | $32.48 | $348,591,062.08 | $39.90 | $7,308.43 | $101.91 |
| El Salvador | Haemophilus influenzae type b | $3,356,301.02 | $57,023,747.44 | $15.99 | $160,192,783.87 | $46.73 | $6,263.84 | $84.36 |
| El Salvador | Hepatitis B | $3,151,415.74 | $106,027.57 | -$0.97 | $149,095,341.01 | $46.31 | $6,322.31 | $176.66 |
| El Salvador | Hepatitis B Birth Dose | $3,241,736.34 | $2,283,461.21 | -$0.30 | $52,031,061.91 | $15.05 | $18,627.76 | $627.37 |
| El Salvador | Human Papillomavirus | $8,337,349.81 | $21,514,431.82 | $1.58 | $706,604,968.42 | $83.75 | $3,532.15 | $77.43 |
| El Salvador | Measles | $10,025,467.76 | $1,734,604,099.94 | $172.02 | $5,246,484,633.04 | $522.32 | $571.60 | $7.88 |
| El Salvador | Pneumococcal Conjugate Vaccine | $44,765,086.38 | $92,020,964.50 | $1.06 | $143,012,185.90 | $2.19 | $93,592.94 | $1,242.24 |
| El Salvador | Rotavirus | $25,628,772.68 | $23,417,564.40 | -$0.09 | $53,584,475.95 | $1.09 | $143,006.82 | $1,900.11 |
| El Salvador | Rubella | $3,525,803.28 | $24,341,180.14 | $5.90 | $71,046,972.32 | $19.15 | $14,884.77 | $219.41 |
| El Salvador | Typhoid Conjugate Vaccine | $15,885,312.45 | $8,031,681.91 | -$0.49 | $14,808,920.25 | -$0.07 | $319,656.96 | $8,683.96 |
| Eritrea | DTP | $30,339,465.59 | $505,753,840.97 | $15.67 | $195,002,158.70 | $5.43 | $2,846.72 | $41.63 |
| Eritrea | Haemophilus influenzae type b | $9,808,909.61 | $61,247,559.89 | $5.24 | $57,980,484.59 | $4.91 | $3,093.77 | $45.11 |
| Eritrea | Hepatitis B | $9,808,909.61 | $795,544.62 | -$0.92 | $161,767,197.62 | $15.49 | $1,108.87 | $29.80 |
| Eritrea | Hepatitis B Birth Dose | $3,712,135.10 | $1,727,520.67 | -$0.53 | $9,898,380.77 | $1.67 | $6,635.01 | $246.83 |
| Eritrea | Human Papillomavirus | $11,595,978.94 | $6,830,190.96 | -$0.41 | $65,390,681.90 | $4.64 | $3,273.85 | $73.19 |
| Eritrea | Measles | $23,504,947.76 | $500,546,453.74 | $20.30 | $498,814,590.69 | $20.22 | $861.57 | $12.78 |
| Eritrea | Meningococcal A | $16,309,037.20 | $4,410,178.44 | -$0.73 | $3,675,706.59 | -$0.77 | $79,149.68 | $1,288.69 |
| Eritrea | Pneumococcal Conjugate Vaccine | $47,097,491.48 | $76,119,491.49 | $0.62 | $55,875,234.16 | $0.19 | $15,423.88 | $220.79 |
| Eritrea | Rotavirus | $31,189,080.17 | $22,497,677.50 | -$0.28 | $21,999,071.18 | -$0.29 | $25,942.60 | $519.05 |
| Eritrea | Rubella | $7,035,545.84 | $7,048,458.67 | $0.00 | $10,296,864.54 | $0.46 | $12,468.31 | $162.29 |
| Eritrea | Typhoid Conjugate Vaccine | $15,701,307.92 | $38,398,446.53 | $1.45 | $33,208,337.53 | $1.12 | $8,459.81 | $196.49 |
| Eritrea | Yellow Fever | $5,407,305.35 | $144,787.14 | -$0.97 | $10,252,615.46 | $0.90 | $9,219.62 | $264.18 |
| Eswatini | DTP | $6,041,066.28 | $591,817,647.70 | $96.97 | $579,859,411.14 | $94.99 | $2,014.89 | $31.82 |
| Eswatini | Haemophilus influenzae type b | $1,881,531.89 | $49,195,137.57 | $25.15 | $123,166,353.48 | $64.46 | $2,951.84 | $49.75 |
| Eswatini | Hepatitis B | $1,967,400.94 | $466,372.90 | -$0.76 | $448,302,926.84 | $226.87 | $849.01 | $24.33 |
| Eswatini | Hepatitis B Birth Dose | $549,122.90 | $1,337,525.50 | $1.44 | $19,178,438.04 | $33.93 | $5,835.69 | $254.97 |
| Eswatini | Human Papillomavirus | $1,746,363.89 | $25,248,371.32 | $13.46 | $611,365,483.23 | $349.08 | $547.26 | $14.56 |
| Eswatini | Measles | $4,616,480.80 | $169,784,260.30 | $35.78 | $393,819,317.53 | $84.31 | $2,264.08 | $40.58 |
| Eswatini | Pneumococcal Conjugate Vaccine | $9,807,092.36 | $57,524,316.81 | $4.87 | $107,795,706.09 | $9.99 | $17,611.31 | $282.44 |
| Eswatini | Rotavirus | $9,588,809.59 | $26,596,664.53 | $1.77 | $68,288,759.04 | $6.12 | $27,153.40 | $523.06 |
| Eswatini | Rubella | $1,343,427.47 | $2,551,233.70 | $0.90 | $3,359,217.17 | $1.50 | $76,391.62 | $412.60 |
| Eswatini | Typhoid Conjugate Vaccine | $3,835,536.25 | $18,159,425.05 | $3.73 | $41,138,299.21 | $9.73 | $18,317.32 | $461.38 |
| Ethiopia | Cholera | $83,057,441.14 | $20,474,300.25 | -$0.75 | $37,148,914.69 | -$0.55 | $90,620.97 | $2,113.41 |
| Ethiopia | DTP | $97,182,442.73 | $7,925,796,701.71 | $80.56 | $6,270,132,469.22 | $63.52 | $610.58 | $9.08 |
| Ethiopia | Haemophilus influenzae type b | $31,716,034.84 | $2,530,032,466.32 | $78.77 | $5,151,091,375.82 | $161.41 | $242.66 | $3.52 |
| Ethiopia | Hepatitis B | $31,716,034.84 | $16,076,082.28 | -$0.49 | $16,888,594,984.19 | $531.49 | $74.01 | $2.22 |
| Ethiopia | Hepatitis B Birth Dose | $15,604,826.95 | $126,092,884.11 | $7.08 | $1,670,548,716.45 | $106.05 | $380.92 | $17.43 |
| Ethiopia | Human Papillomavirus | $77,194,470.08 | $251,065,843.16 | $2.25 | $4,420,100,766.21 | $56.26 | $685.83 | $23.13 |
| Ethiopia | Measles | $258,224,620.44 | $24,674,161,982.35 | $94.55 | $49,842,577,942.88 | $192.02 | $204.59 | $3.11 |
| Ethiopia | Pneumococcal Conjugate Vaccine | $308,319,498.85 | $2,523,763,657.56 | $7.19 | $4,381,233,917.94 | $13.21 | $2,767.02 | $39.63 |
| Ethiopia | Rotavirus | $102,077,657.14 | $462,606,363.13 | $3.53 | $966,721,429.25 | $8.47 | $4,155.33 | $70.87 |
| Ethiopia | Rubella | $13,321,210.32 | $273,217,906.98 | $19.51 | $803,950,716.35 | $59.35 | $681.19 | $7.60 |
| Ethiopia | Typhoid Conjugate Vaccine | $236,155,410.25 | $1,306,663,827.40 | $4.53 | $2,572,875,150.13 | $9.89 | $3,711.85 | $75.92 |
| Ethiopia | Yellow Fever | $310,092,916.53 | $6,020,703.92 | -$0.98 | $3,093,840,466.91 | $8.98 | $4,089.47 | $112.49 |
| Fiji | DTP | $4,066,718.15 | $390,317,751.30 | $94.98 | $468,203,709.87 | $114.13 | $2,714.68 | $40.56 |
| Fiji | Haemophilus influenzae type b | $1,327,485.01 | $26,801,774.99 | $19.19 | $48,727,407.58 | $35.71 | $8,506.89 | $94.90 |
| Fiji | Hepatitis B | $1,343,579.30 | $395,385.51 | -$0.71 | $312,395,305.87 | $231.51 | $1,343.63 | $48.93 |
| Fiji | Hepatitis B Birth Dose | $1,338,959.49 | $4,686,338.41 | $2.50 | $98,824,043.67 | $72.81 | $4,230.91 | $173.76 |
| Fiji | Human Papillomavirus | $2,490,965.46 | $8,030,247.37 | $2.22 | $333,337,189.85 | $132.82 | $2,406.32 | $77.99 |
| Fiji | Measles | $3,089,345.49 | $132,746,444.01 | $41.97 | $372,613,024.64 | $119.61 | $2,590.08 | $38.10 |
| Fiji | Pneumococcal Conjugate Vaccine | $6,624,402.23 | $47,213,357.78 | $6.13 | $56,692,603.60 | $7.56 | $36,501.55 | $487.01 |
| Fiji | Rotavirus | $4,391,334.50 | $5,435,306.53 | $0.24 | $11,217,575.65 | $1.55 | $122,297.75 | $1,989.68 |
| Fiji | Rubella | $913,664.39 | $4,431,081.77 | $3.85 | $16,737,507.64 | $17.32 | $17,051.79 | $245.20 |
| Fiji | Typhoid Conjugate Vaccine | $1,529,834.01 | $1,060,864.09 | -$0.31 | $2,534,865.66 | $0.66 | $195,201.93 | $3,749.28 |
| Gambia | DTP | $2,901,416.32 | $196,467,578.42 | $66.71 | $115,067,154.27 | $38.66 | $609.41 | $9.30 |
| Gambia | Haemophilus influenzae type b | $930,814.42 | $31,555,791.92 | $32.90 | $47,835,141.77 | $50.39 | $470.32 | $7.27 |
| Gambia | Hepatitis B | $930,814.42 | $223,768.17 | -$0.76 | $168,609,017.35 | $180.14 | $133.43 | $3.84 |
| Gambia | Hepatitis B Birth Dose | $742,764.42 | $1,853,480.37 | $1.50 | $18,250,066.97 | $23.57 | $978.16 | $37.81 |
| Gambia | Human Papillomavirus | $2,948,188.14 | $8,600,763.75 | $1.92 | $116,773,399.00 | $38.61 | $610.30 | $29.91 |
| Gambia | Measles | $2,989,457.22 | $451,227,199.46 | $149.94 | $702,475,587.54 | $233.98 | $102.86 | $1.62 |
| Gambia | Meningococcal A | $1,862,214.45 | $5,127,906.15 | $1.75 | $6,908,930.16 | $2.71 | $6,514.70 | $106.87 |
| Gambia | Pneumococcal Conjugate Vaccine | $7,612,220.96 | $37,480,684.82 | $3.92 | $48,447,799.79 | $5.36 | $3,797.81 | $58.26 |
| Gambia | Rotavirus | $3,142,244.62 | $5,115,322.84 | $0.63 | $7,165,400.65 | $1.28 | $10,600.03 | $176.17 |
| Gambia | Rubella | $1,288,552.85 | $3,866,870.16 | $2.00 | $7,837,369.15 | $5.08 | $3,975.22 | $42.20 |
| Gambia | Typhoid Conjugate Vaccine | $5,912,780.68 | $19,448,201.93 | $2.29 | $26,723,558.16 | $3.52 | $5,387.36 | $150.07 |
| Gambia | Yellow Fever | $1,800,012.77 | $340,175.96 | -$0.81 | $49,264,095.59 | $26.37 | $883.04 | $22.49 |
| Georgia | DTP | $3,199,957.96 | $216,933,489.80 | $66.79 | $415,645,062.77 | $128.89 | $4,715.77 | $63.53 |
| Georgia | Haemophilus influenzae type b | $1,015,095.08 | $16,253,388.27 | $15.01 | $68,908,118.61 | $66.88 | $8,990.52 | $116.30 |
| Georgia | Hepatitis B | $1,001,257.68 | $511,495.72 | -$0.49 | $1,137,081,192.37 | $1,134.65 | $537.28 | $15.49 |
| Georgia | Hepatitis B Birth Dose | $1,069,521.63 | $10,273,718.47 | $8.61 | $345,110,139.36 | $321.68 | $1,888.41 | $70.81 |
| Georgia | Human Papillomavirus | $2,320,708.35 | $4,911,717.86 | $1.12 | $890,432,916.45 | $382.69 | $1,639.45 | $28.21 |
| Georgia | Measles | $2,651,473.16 | $304,153,964.77 | $113.71 | $1,260,499,758.32 | $474.40 | $1,284.33 | $17.47 |
| Georgia | Pneumococcal Conjugate Vaccine | $6,158,746.57 | $62,449,594.05 | $9.14 | $64,934,475.00 | $9.54 | $57,960.99 | $748.80 |
| Georgia | Rotavirus | $2,996,618.23 | $2,784,795.18 | -$0.07 | $3,591,950.68 | $0.20 | $510,363.64 | $4,452.58 |
| Georgia | Rubella | $978,263.92 | $16,996,327.16 | $16.37 | $82,050,740.10 | $82.87 | $7,294.65 | $116.97 |
| Georgia | Typhoid Conjugate Vaccine | $3,602,726.85 | $349,443.79 | -$0.90 | $595,195.94 | -$0.83 | $3,954,909.38 | $27,154.00 |
| Ghana | Cholera | $123,165,977.69 | $31,075,307.50 | -$0.75 | $42,883,116.57 | -$0.65 | $204,357.03 | $11,565.18 |
| Ghana | DTP | $71,026,587.54 | $8,673,987,655.22 | $121.12 | $5,702,769,326.50 | $79.29 | $885.38 | $13.57 |
| Ghana | Haemophilus influenzae type b | $22,784,030.78 | $557,797,807.14 | $23.48 | $933,413,010.71 | $39.97 | $1,735.12 | $26.72 |
| Ghana | Hepatitis B | $22,784,030.78 | $9,787,292.82 | -$0.57 | $8,623,866,056.88 | $377.50 | $187.80 | $5.29 |
| Ghana | Hepatitis B Birth Dose | $9,903,572.36 | $58,272,689.10 | $4.88 | $633,615,545.06 | $62.98 | $1,094.94 | $47.08 |
| Ghana | Human Papillomavirus | $62,457,293.79 | $208,151,507.87 | $2.33 | $3,510,610,694.59 | $55.21 | $1,268.32 | $30.97 |
| Ghana | Measles | $59,328,435.22 | $6,919,658,996.61 | $115.63 | $11,854,874,383.05 | $198.82 | $355.70 | $5.51 |
| Ghana | Meningococcal A | $31,057,438.68 | $59,684,071.79 | $0.92 | $90,236,063.69 | $1.91 | $24,321.27 | $404.62 |
| Ghana | Pneumococcal Conjugate Vaccine | $140,399,373.59 | $726,747,838.78 | $4.18 | $869,395,003.63 | $5.19 | $11,479.41 | $172.20 |
| Ghana | Rotavirus | $69,641,520.19 | $276,959,734.62 | $2.98 | $481,612,075.37 | $5.92 | $10,277.27 | $187.20 |
| Ghana | Rubella | $20,702,940.04 | $181,473,652.19 | $7.77 | $421,873,722.88 | $19.38 | $3,487.68 | $41.67 |
| Ghana | Typhoid Conjugate Vaccine | $75,279,328.87 | $603,621,258.39 | $7.02 | $925,067,276.82 | $11.29 | $5,815.50 | $162.60 |
| Ghana | Yellow Fever | $42,143,456.02 | $31,651,141.22 | -$0.25 | $4,816,163,062.54 | $113.28 | $621.86 | $14.49 |
| Grenada | DTP | $630,475.35 | $15,609,795.88 | $23.76 | $31,715,131.73 | $49.30 | $18,732.11 | $250.35 |
| Grenada | Hepatitis B | $216,098.38 | $9,501.13 | -$0.96 | $1,881,473.08 | $7.71 | $108,217.60 | $907.12 |
| Grenada | Hepatitis B Birth Dose | $242,666.07 | $1,765.61 | -$0.99 | $1,523,308.67 | $5.28 | $150,009.10 | $2,562.46 |
| Grenada | Human Papillomavirus | $15,736.91 | $18,636.40 | $0.18 | $2,271,479.58 | $143.34 | $6,582.99 | $151.44 |
| Grenada | Measles | $554,631.30 | $15,036,769.81 | $26.11 | $66,032,267.68 | $118.06 | $7,917.78 | $88.10 |
| Grenada | Rubella | $158,320.02 | $761,194.84 | $3.81 | $3,708,522.43 | $22.42 | $40,985.54 | $497.52 |
| Guatemala | DTP | $34,120,875.79 | $2,434,506,398.69 | $70.35 | $3,106,137,706.19 | $90.03 | $3,685.84 | $51.23 |
| Guatemala | Haemophilus influenzae type b | $12,311,371.77 | $407,624,892.03 | $32.11 | $1,247,628,559.87 | $100.34 | $3,310.85 | $43.67 |
| Guatemala | Hepatitis B | $11,595,299.94 | $1,334,722.42 | -$0.88 | $1,886,928,636.73 | $161.73 | $2,062.13 | $65.43 |
| Guatemala | Hepatitis B Birth Dose | $9,153,028.26 | $7,529,231.97 | -$0.18 | $274,460,091.72 | $28.99 | $11,172.69 | $397.26 |
| Guatemala | Human Papillomavirus | $22,094,519.13 | $123,946,360.01 | $4.61 | $4,486,273,223.14 | $202.05 | $1,648.86 | $36.66 |
| Guatemala | Measles | $45,864,213.43 | $7,134,581,892.78 | $154.56 | $22,629,109,721.51 | $492.39 | $680.22 | $9.43 |
| Guatemala | Pneumococcal Conjugate Vaccine | $162,763,482.63 | $582,612,972.39 | $2.58 | $1,132,679,937.20 | $5.96 | $48,218.50 | $623.90 |
| Guatemala | Rotavirus | $92,824,898.47 | $191,830,169.89 | $1.07 | $590,849,982.90 | $5.37 | $52,713.88 | $905.18 |
| Guatemala | Rubella | $12,172,571.57 | $95,122,086.45 | $6.81 | $340,178,543.40 | $26.95 | $12,044.90 | $178.14 |
| Guatemala | Typhoid Conjugate Vaccine | $59,350,569.76 | $214,471,755.19 | $2.61 | $468,402,187.15 | $6.89 | $42,407.46 | $1,244.37 |
| Guinea | Cholera | $33,876,143.10 | $6,125,210.32 | -$0.82 | $9,929,135.83 | -$0.71 | $172,039.26 | $10,042.12 |
| Guinea | DTP | $12,638,103.92 | $958,213,904.56 | $74.82 | $640,911,051.43 | $49.71 | $978.27 | $16.23 |
| Guinea | Haemophilus influenzae type b | $4,525,998.72 | $287,719,382.00 | $62.57 | $504,929,093.61 | $110.56 | $443.61 | $6.96 |
| Guinea | Hepatitis B | $4,525,998.72 | $1,675,195.51 | -$0.63 | $1,914,113,198.92 | $421.92 | $117.02 | $3.53 |
| Guinea | Hepatitis B Birth Dose | $1,614,290.25 | $14,557,067.06 | $8.02 | $160,002,674.04 | $98.12 | $510.93 | $23.13 |
| Guinea | Human Papillomavirus | $14,171,474.87 | $63,980,853.52 | $3.51 | $1,147,175,850.51 | $79.95 | $624.16 | $16.34 |
| Guinea | Measles | $33,774,693.79 | $4,687,030,984.96 | $137.77 | $8,107,298,784.35 | $239.04 | $207.22 | $3.38 |
| Guinea | Meningococcal A | $8,697,056.57 | $29,961,321.87 | $2.44 | $53,398,732.08 | $5.14 | $7,920.41 | $125.75 |
| Guinea | Pneumococcal Conjugate Vaccine | $13,443,789.80 | $89,337,840.15 | $5.65 | $140,653,662.53 | $9.46 | $4,836.70 | $73.62 |
| Guinea | Rotavirus | $6,063,532.52 | $32,298,561.16 | $4.33 | $59,051,761.05 | $8.74 | $5,192.06 | $103.98 |
| Guinea | Rubella | $1,074,349.60 | $7,796,048.38 | $6.26 | $19,974,195.71 | $17.59 | $2,729.66 | $36.38 |
| Guinea | Yellow Fever | $21,871,432.91 | $7,287,450.35 | -$0.67 | $1,967,641,892.39 | $88.96 | $552.98 | $14.33 |
| Guinea-Bissau | Cholera | $8,658,603.88 | $999,357.30 | -$0.88 | $1,559,288.20 | -$0.82 | $144,542.88 | $8,467.82 |
| Guinea-Bissau | DTP | $3,504,965.71 | $164,168,465.86 | $45.84 | $112,285,993.63 | $31.04 | $814.82 | $12.82 |
| Guinea-Bissau | Haemophilus influenzae type b | $1,119,244.25 | $21,907,750.31 | $18.57 | $37,943,975.16 | $32.90 | $769.74 | $12.47 |
| Guinea-Bissau | Hepatitis B | $1,119,244.25 | $172,540.44 | -$0.85 | $162,324,540.66 | $144.03 | $179.93 | $5.20 |
| Guinea-Bissau | Hepatitis B Birth Dose | $262,970.97 | $766,515.68 | $1.91 | $8,492,748.03 | $31.30 | $783.77 | $35.55 |
| Guinea-Bissau | Human Papillomavirus | $2,684,449.16 | $5,745,899.85 | $1.14 | $91,745,585.88 | $33.18 | $751.45 | $21.02 |
| Guinea-Bissau | Measles | $4,983,405.28 | $331,979,863.16 | $65.62 | $602,454,638.29 | $119.89 | $215.52 | $3.56 |
| Guinea-Bissau | Meningococcal A | $1,751,352.03 | $3,656,500.96 | $1.09 | $5,668,406.40 | $2.24 | $7,966.52 | $141.31 |
| Guinea-Bissau | Pneumococcal Conjugate Vaccine | $7,193,476.31 | $25,082,364.67 | $2.49 | $35,284,433.51 | $3.91 | $5,322.82 | $84.98 |
| Guinea-Bissau | Rotavirus | $3,696,843.22 | $13,497,184.81 | $2.65 | $24,928,876.46 | $5.74 | $3,871.87 | $83.59 |
| Guinea-Bissau | Rubella | $761,052.21 | $5,904,594.11 | $6.76 | $14,728,785.80 | $18.35 | $1,333.59 | $15.47 |
| Guinea-Bissau | Typhoid Conjugate Vaccine | $3,320,221.50 | $8,863,605.42 | $1.67 | $14,257,458.65 | $3.29 | $5,994.29 | $184.36 |
| Guinea-Bissau | Yellow Fever | $6,684,287.85 | $535,093.23 | -$0.92 | $89,020,717.01 | $12.32 | $1,969.22 | $53.72 |
| Guyana | DTP | $3,159,224.44 | $977,579,533.44 | $308.44 | $4,346,322,156.21 | $1,374.76 | $2,974.52 | $42.79 |
| Guyana | Haemophilus influenzae type b | $1,018,712.73 | $44,929,029.08 | $43.10 | $448,885,869.36 | $439.64 | $9,272.15 | $128.52 |
| Guyana | Hepatitis B | $1,018,712.73 | $69,523.34 | -$0.93 | $954,889,201.74 | $936.35 | $4,358.76 | $89.26 |
| Guyana | Hepatitis B Birth Dose | $879,622.98 | $205,499.36 | -$0.77 | $79,525,942.53 | $89.41 | $47,831.22 | $666.97 |
| Guyana | Human Papillomavirus | $557,788.78 | $20,705,401.05 | $36.12 | $2,434,399,552.29 | $4,363.38 | $933.36 | $20.87 |
| Guyana | Measles | $2,438,738.71 | $368,713,526.20 | $150.19 | $3,713,099,629.74 | $1,521.55 | $2,679.48 | $38.75 |
| Guyana | Pneumococcal Conjugate Vaccine | $5,075,447.90 | $63,407,855.90 | $11.49 | $454,074,812.37 | $88.46 | $45,712.44 | $624.74 |
| Guyana | Rotavirus | $3,328,962.27 | $14,770,728.03 | $3.44 | $172,689,195.66 | $50.87 | $78,988.27 | $1,145.01 |
| Guyana | Rubella | $744,549.45 | $10,702,516.45 | $13.37 | $131,779,848.48 | $175.99 | $23,037.34 | $367.77 |
| Guyana | Typhoid Conjugate Vaccine | $1,537,807.75 | $14,704,002.12 | $8.56 | $192,070,781.46 | $123.90 | $42,143.03 | $1,066.37 |
| Haiti | Cholera | $13,250,395.77 | $39,351,167.12 | $1.97 | $38,939,227.13 | $1.94 | $13,906.29 | $660.39 |
| Haiti | DTP | $8,048,968.47 | $1,062,861,679.55 | $131.05 | $579,464,793.62 | $70.99 | $654.36 | $10.14 |
| Haiti | Haemophilus influenzae type b | $2,663,429.16 | $175,353,515.83 | $64.84 | $251,248,345.39 | $93.33 | $498.28 | $7.43 |
| Haiti | Hepatitis B | $2,663,429.16 | $141,736.39 | -$0.95 | $147,196,131.93 | $54.27 | $850.52 | $30.09 |
| Haiti | Hepatitis B Birth Dose | $27,257.04 | $78,481.13 | $1.88 | $756,874.22 | $26.77 | $1,445.30 | $73.20 |
| Haiti | Human Papillomavirus | $12,341,637.75 | $27,661,633.46 | $1.24 | $363,079,121.82 | $28.42 | $1,442.93 | $29.89 |
| Haiti | Measles | $9,010,224.15 | $1,624,715,157.55 | $179.32 | $2,311,731,568.70 | $255.57 | $184.26 | $2.95 |
| Haiti | Pneumococcal Conjugate Vaccine | $21,888,690.67 | $198,916,626.08 | $8.09 | $242,135,649.61 | $10.06 | $4,217.90 | $61.60 |
| Haiti | Rotavirus | $7,984,030.87 | $30,233,702.70 | $2.79 | $41,533,513.76 | $4.20 | $8,922.76 | $142.37 |
| Haiti | Rubella | $3,648,955.87 | $4,449,365.71 | $0.22 | $9,764,012.85 | $1.68 | $17,960.93 | $347.71 |
| Haiti | Typhoid Conjugate Vaccine | $14,757,992.70 | $39,592,462.17 | $1.68 | $42,508,235.48 | $1.88 | $14,221.49 | $545.82 |
| Honduras | DTP | $31,922,281.81 | $1,026,593,031.15 | $31.16 | $980,096,740.77 | $29.70 | $4,593.16 | $63.37 |
| Honduras | Haemophilus influenzae type b | $8,971,599.92 | $77,903,625.24 | $7.68 | $187,017,094.23 | $19.85 | $6,767.19 | $89.57 |
| Honduras | Hepatitis B | $8,971,599.92 | $199,417.40 | -$0.98 | $257,749,214.33 | $27.73 | $4,910.12 | $161.37 |
| Honduras | Hepatitis B Birth Dose | $8,819,346.14 | $5,680,950.58 | -$0.36 | $146,820,441.88 | $15.65 | $8,469.13 | $326.18 |
| Honduras | Human Papillomavirus | $12,816,694.17 | $68,977,995.14 | $4.38 | $2,436,950,947.26 | $189.14 | $740.96 | $12.52 |
| Honduras | Measles | $24,968,007.57 | $2,068,917,680.35 | $81.86 | $4,869,669,705.97 | $194.04 | $723.04 | $10.06 |
| Honduras | Pneumococcal Conjugate Vaccine | $49,680,247.73 | $131,486,507.64 | $1.65 | $219,641,512.82 | $3.42 | $31,887.06 | $414.92 |
| Honduras | Rotavirus | $33,029,580.14 | $30,923,905.28 | -$0.06 | $57,532,862.97 | $0.74 | $80,942.17 | $1,092.38 |
| Honduras | Rubella | $7,141,901.29 | $8,630,184.38 | $0.21 | $24,559,178.26 | $2.44 | $41,016.28 | $662.53 |
| Honduras | Typhoid Conjugate Vaccine | $20,485,308.79 | $40,443,226.46 | $0.97 | $70,326,580.47 | $2.43 | $40,857.60 | $1,245.95 |
| India | Cholera | $3,257,327,703.81 | $2,761,774,758.59 | -$0.15 | $5,791,545,289.32 | $0.78 | $62,909.99 | $1,280.34 |
| India | DTP | $982,767,352.15 | $186,800,614,790.01 | $189.08 | $169,804,519,421.02 | $171.78 | $613.57 | $8.55 |
| India | Haemophilus influenzae type b | $326,738,214.47 | $20,505,086,596.54 | $61.76 | $43,621,438,132.40 | $132.51 | $794.02 | $10.87 |
| India | Hepatitis B | $326,738,214.47 | $103,836,720.56 | -$0.68 | $99,584,684,005.01 | $303.78 | $347.81 | $9.87 |
| India | Hepatitis B Birth Dose | $215,430,456.28 | $755,929,315.05 | $2.51 | $12,238,297,764.97 | $55.81 | $1,865.23 | $63.05 |
| India | Human Papillomavirus | $509,035,344.95 | $1,719,995,502.88 | $2.38 | $45,818,139,682.64 | $89.01 | $1,269.57 | $27.40 |
| India | Japanese Encephalitis | $594,077,751.13 | $5,199,901,326.42 | $7.75 | $7,033,707,680.16 | $10.84 | $9,197.99 | $91.36 |
| India | Measles | $712,064,534.23 | $163,187,066,699.74 | $228.17 | $373,421,629,662.05 | $523.42 | $201.66 | $2.81 |
| India | Pneumococcal Conjugate Vaccine | $2,160,993,816.69 | $19,699,371,668.53 | $8.12 | $32,546,138,698.32 | $14.06 | $7,156.14 | $97.26 |
| India | Rotavirus | $1,599,462,641.78 | $5,506,580,899.11 | $2.44 | $12,265,646,624.26 | $6.67 | $13,800.48 | $215.40 |
| India | Rubella | $381,231,620.18 | $4,081,560,189.09 | $9.71 | $12,105,020,458.76 | $30.75 | $3,330.53 | $45.08 |
| India | Typhoid Conjugate Vaccine | $38,751,138.15 | $93,441,320.45 | $1.41 | $134,947,361.00 | $2.48 | $32,202.58 | $823.51 |
| Indonesia | DTP | $165,527,516.76 | $78,128,859,541.96 | $471.00 | $91,175,512,592.64 | $549.82 | $496.53 | $7.03 |
| Indonesia | Haemophilus influenzae type b | $51,808,002.06 | $4,042,012,397.63 | $77.02 | $10,385,396,135.11 | $199.46 | $1,364.41 | $18.32 |
| Indonesia | Hepatitis B | $53,475,302.33 | $116,417,212.21 | $1.18 | $110,527,566,200.65 | $2,065.89 | $132.17 | $3.92 |
| Indonesia | Hepatitis B Birth Dose | $53,259,410.92 | $665,875,772.11 | $11.50 | $12,805,571,370.50 | $239.44 | $1,136.72 | $41.77 |
| Indonesia | Human Papillomavirus | $91,166,064.98 | $1,188,113,417.71 | $12.03 | $56,372,416,378.31 | $617.35 | $451.43 | $11.99 |
| Indonesia | Japanese Encephalitis | $90,417,109.08 | $1,963,552,140.64 | $20.72 | $3,353,222,913.03 | $36.09 | $7,591.56 | $69.68 |
| Indonesia | Measles | $155,316,324.37 | $46,082,171,861.63 | $295.70 | $131,661,662,493.55 | $846.70 | $322.33 | $4.59 |
| Indonesia | Pneumococcal Conjugate Vaccine | $199,354,199.04 | $2,040,112,147.53 | $9.23 | $3,466,749,793.06 | $16.39 | $15,921.37 | $212.80 |
| Indonesia | Rotavirus | $202,645,893.61 | $1,139,478,478.59 | $4.62 | $3,221,738,886.39 | $14.90 | $17,626.29 | $274.93 |
| Indonesia | Rubella | $62,043,095.95 | $942,456,088.50 | $14.19 | $3,931,270,778.82 | $62.36 | $4,307.89 | $73.13 |
| Indonesia | Typhoid Conjugate Vaccine | $352,449,987.06 | $901,190,951.41 | $1.56 | $1,355,632,409.39 | $2.85 | $73,209.92 | $2,461.41 |
| Iran, Islamic Rep. | Cholera | $1,054,167.00 | $450.20 | -$1.00 | $9,863.78 | -$0.99 | $22,039,138.18 | $842,685.31 |
| Iran, Islamic Rep. | DTP | $115,874,569.18 | $2,985,469,242.60 | $24.76 | $2,858,923,393.44 | $23.67 | $8,351.16 | $108.36 |
| Iran, Islamic Rep. | Haemophilus influenzae type b | $38,564,200.79 | $798,159,986.57 | $19.70 | $1,652,057,518.98 | $41.84 | $4,809.54 | $59.50 |
| Iran, Islamic Rep. | Hepatitis B | $38,584,778.49 | $14,109,122.90 | -$0.63 | $6,599,528,528.69 | $170.04 | $1,204.60 | $35.01 |
| Iran, Islamic Rep. | Hepatitis B Birth Dose | $37,068,301.55 | $71,760,944.28 | $0.94 | $1,471,358,214.15 | $38.69 | $5,190.45 | $189.62 |
| Iran, Islamic Rep. | Human Papillomavirus | $47,499,905.03 | $74,528,441.45 | $0.57 | $1,720,284,378.73 | $35.22 | $5,441.97 | $84.75 |
| Iran, Islamic Rep. | Measles | $163,319,875.68 | $13,311,950,634.20 | $80.51 | $31,868,832,489.38 | $194.13 | $1,055.93 | $14.16 |
| Iran, Islamic Rep. | Pneumococcal Conjugate Vaccine | $124,519,067.34 | $1,094,040,836.85 | $7.79 | $879,704,527.01 | $6.06 | $28,692.36 | $355.77 |
| Iran, Islamic Rep. | Rotavirus | $82,312,319.30 | $106,453,378.24 | $0.29 | $84,265,045.10 | $0.02 | $198,052.00 | $2,388.71 |
| Iran, Islamic Rep. | Rubella | $31,223,604.21 | $123,608,661.84 | $2.96 | $406,953,880.70 | $12.03 | $15,810.42 | $210.32 |
| Iraq | Cholera | $21,166,247.50 | $9,012,210.85 | -$0.57 | $21,353,166.81 | $0.01 | $301,051.02 | $6,437.87 |
| Iraq | DTP | $111,414,119.78 | $10,197,935,263.10 | $90.53 | $11,113,466,839.70 | $98.75 | $3,184.21 | $44.41 |
| Iraq | Haemophilus influenzae type b | $33,130,080.87 | $1,071,084,745.24 | $31.33 | $2,664,803,696.18 | $79.43 | $3,967.99 | $54.20 |
| Iraq | Hepatitis B | $36,948,671.34 | $13,403,836.69 | -$0.64 | $11,889,347,459.85 | $320.78 | $986.94 | $29.21 |
| Iraq | Hepatitis B Birth Dose | $27,557,375.99 | $59,024,945.09 | $1.14 | $1,525,320,965.19 | $54.35 | $5,676.45 | $225.87 |
| Iraq | Human Papillomavirus | $101,550,219.35 | $456,638,958.26 | $3.50 | $12,210,428,861.54 | $119.24 | $2,527.00 | $36.96 |
| Iraq | Measles | $133,728,192.54 | $22,947,631,584.91 | $170.60 | $62,983,316,842.76 | $469.98 | $676.09 | $9.74 |
| Iraq | Pneumococcal Conjugate Vaccine | $178,666,591.15 | $991,635,606.89 | $4.55 | $1,374,715,306.95 | $6.69 | $39,768.38 | $542.42 |
| Iraq | Rotavirus | $90,118,228.16 | $134,787,019.61 | $0.50 | $350,804,291.18 | $2.89 | $80,605.18 | $1,124.75 |
| Iraq | Rubella | $32,709,586.39 | $365,470,113.61 | $10.17 | $1,316,571,946.33 | $39.25 | $7,888.53 | $112.07 |
| Jamaica | DTP | $5,664,618.59 | $201,782,068.92 | $34.62 | $294,701,730.72 | $51.02 | $8,199.21 | $115.10 |
| Jamaica | Haemophilus influenzae type b | $1,801,091.69 | $8,019,096.19 | $3.45 | $15,678,992.86 | $7.71 | $49,052.31 | $565.75 |
| Jamaica | Hepatitis B | $1,890,628.11 | $61,659.17 | -$0.97 | $31,687,911.44 | $15.76 | $25,458.64 | $716.31 |
| Jamaica | Hepatitis B Birth Dose | $503,512.45 | $24,386.34 | -$0.95 | $3,525,485.50 | $6.00 | $59,426.03 | $1,003.02 |
| Jamaica | Human Papillomavirus | $1,807,637.74 | $5,590,945.88 | $2.09 | $292,953,114.26 | $161.06 | $2,602.08 | $91.08 |
| Jamaica | Measles | $5,147,560.71 | $241,229,668.20 | $45.86 | $783,169,019.87 | $151.14 | $2,805.13 | $37.75 |
| Jamaica | Pneumococcal Conjugate Vaccine | $7,171,244.94 | $24,032,911.16 | $2.35 | $8,693,566.96 | $0.21 | $348,364.23 | $4,099.78 |
| Jamaica | Rotavirus | $5,970,369.62 | $2,145,783.96 | -$0.64 | $2,045,107.57 | -$0.66 | $1,232,883.56 | $13,352.20 |
| Jamaica | Rubella | $1,540,392.52 | $13,523,723.89 | $7.78 | $52,660,058.38 | $33.19 | $12,348.73 | $167.18 |
| Jordan | DTP | $26,508,988.06 | $803,990,027.46 | $29.33 | $884,018,407.84 | $32.35 | $6,794.10 | $87.82 |
| Jordan | Haemophilus influenzae type b | $10,097,589.55 | $101,193,157.60 | $9.02 | $223,092,234.19 | $21.09 | $10,257.62 | $130.53 |
| Jordan | Hepatitis B | $9,600,992.60 | $1,891,231.04 | -$0.80 | $998,086,392.66 | $102.96 | $2,181.32 | $71.75 |
| Jordan | Hepatitis B Birth Dose | $2,689,966.03 | $2,763,682.76 | $0.03 | $62,659,481.85 | $22.29 | $9,387.22 | $377.89 |
| Jordan | Human Papillomavirus | $13,302,181.06 | $6,683,760.39 | -$0.50 | $187,736,291.97 | $13.11 | $15,722.08 | $391.88 |
| Jordan | Measles | $34,948,028.70 | $1,937,463,612.26 | $54.44 | $5,150,166,355.81 | $146.37 | $1,537.73 | $20.47 |
| Jordan | Pneumococcal Conjugate Vaccine | $30,343,974.39 | $157,197,984.47 | $4.18 | $121,360,548.60 | $3.00 | $55,826.96 | $705.67 |
| Jordan | Rotavirus | $51,381,569.80 | $23,984,827.73 | -$0.53 | $22,470,436.44 | -$0.56 | $518,282.13 | $6,187.01 |
| Jordan | Rubella | $7,409,517.34 | $46,423,564.80 | $5.27 | $169,812,937.50 | $21.92 | $9,833.76 | $118.33 |
| Kenya | Cholera | $52,507,567.37 | $36,573,321.80 | -$0.30 | $58,700,532.22 | $0.12 | $65,378.65 | $1,747.59 |
| Kenya | DTP | $137,971,554.86 | $13,100,594,057.34 | $93.95 | $9,124,107,329.90 | $65.13 | $1,082.38 | $17.08 |
| Kenya | Haemophilus influenzae type b | $45,868,609.11 | $1,065,131,472.92 | $22.22 | $1,761,790,847.01 | $37.41 | $1,863.14 | $28.22 |
| Kenya | Hepatitis B | $45,868,609.11 | $10,781,307.91 | -$0.76 | $5,372,456,667.83 | $116.13 | $610.98 | $22.53 |
| Kenya | Hepatitis B Birth Dose | $9,520,494.94 | $28,197,758.84 | $1.96 | $319,517,692.02 | $32.56 | $2,186.65 | $97.44 |
| Kenya | Human Papillomavirus | $51,415,935.97 | $312,098,101.84 | $5.07 | $4,773,222,069.98 | $91.84 | $770.04 | $18.91 |
| Kenya | Measles | $118,354,834.73 | $6,255,777,488.96 | $51.86 | $10,180,208,757.77 | $85.01 | $832.36 | $13.28 |
| Kenya | Pneumococcal Conjugate Vaccine | $262,666,717.21 | $1,353,130,897.81 | $4.15 | $1,503,751,406.48 | $4.72 | $12,498.17 | $180.61 |
| Kenya | Rotavirus | $134,498,882.12 | $371,003,718.65 | $1.76 | $620,693,758.32 | $3.61 | $15,560.17 | $262.34 |
| Kenya | Rubella | $41,655,338.90 | $310,217,930.30 | $6.45 | $741,335,592.30 | $16.80 | $4,005.82 | $52.32 |
| Kenya | Typhoid Conjugate Vaccine | $51,685,308.72 | $757,796,485.34 | $13.66 | $1,284,062,849.92 | $23.84 | $2,938.31 | $74.29 |
| Kenya | Yellow Fever | $6,885,388.13 | $1,617,418.01 | -$0.77 | $412,266,372.42 | $58.88 | $1,200.96 | $42.11 |
| Kiribati | DTP | $857,505.79 | $40,878,480.72 | $46.67 | $37,261,621.27 | $42.45 | $1,731.02 | $26.25 |
| Kiribati | Haemophilus influenzae type b | $270,322.45 | $3,593,082.66 | $12.29 | $8,362,094.93 | $29.93 | $2,432.05 | $34.44 |
| Kiribati | Hepatitis B | $263,797.32 | $35,584.98 | -$0.87 | $41,401,703.54 | $155.95 | $479.36 | $14.09 |
| Kiribati | Hepatitis B Birth Dose | $284,478.02 | $242,687.04 | -$0.15 | $6,499,014.01 | $21.85 | $3,292.20 | $98.26 |
| Kiribati | Human Papillomavirus | $136,958.73 | $236,286.60 | $0.73 | $8,226,466.21 | $59.07 | $1,252.19 | $37.34 |
| Kiribati | Measles | $499,456.22 | $11,789,324.96 | $22.60 | $26,482,419.89 | $52.02 | $1,418.22 | $20.60 |
| Kiribati | Pneumococcal Conjugate Vaccine | $1,303,904.51 | $4,274,371.94 | $2.28 | $8,646,114.24 | $5.63 | $11,342.06 | $159.71 |
| Kiribati | Rotavirus | $1,350,094.16 | $424,366.12 | -$0.69 | $1,046,475.16 | -$0.22 | $97,014.16 | $1,580.67 |
| Kiribati | Rubella | $140,647.37 | $14,863.01 | -$0.89 | $115,957.23 | -$0.18 | $91,207.97 | $1,496.97 |
| Kiribati | Typhoid Conjugate Vaccine | $394,217.42 | $1,698,399.57 | $3.31 | $3,341,764.66 | $7.48 | $8,993.21 | $314.84 |
| Korea, DPR | DTP | $27,267,845.52 | $289,699,163.16 | $9.62 | $136,225,117.12 | $4.00 | $3,178.64 | $43.37 |
| Korea, DPR | Haemophilus influenzae type b | $10,211,148.92 | $54,753,481.47 | $4.36 | $57,435,451.06 | $4.62 | $2,864.56 | $38.16 |
| Korea, DPR | Hepatitis B | $10,211,148.92 | $4,342,656.68 | -$0.57 | $482,248,782.77 | $46.23 | $341.17 | $10.33 |
| Korea, DPR | Hepatitis B Birth Dose | $8,198,356.17 | $20,308,351.42 | $1.48 | $155,843,059.55 | $18.01 | $832.72 | $30.95 |
| Korea, DPR | Japanese Encephalitis | $17,259,758.82 | $26,943,632.06 | $0.56 | $15,789,490.78 | -$0.09 | $16,480.26 | $166.33 |
| Korea, DPR | Measles | $35,495,154.45 | $506,505,803.09 | $13.27 | $550,419,166.33 | $14.51 | $1,039.42 | $14.56 |
| Korea, DPR | Pneumococcal Conjugate Vaccine | $45,518,792.55 | $63,210,129.07 | $0.39 | $26,614,010.51 | -$0.42 | $26,127.46 | $345.71 |
| Korea, DPR | Rotavirus | $30,828,686.93 | $16,415,906.82 | -$0.47 | $4,314,575.91 | -$0.86 | $109,152.51 | $1,494.40 |
| Korea, DPR | Rubella | $9,120,244.69 | $48,301,898.38 | $4.30 | $81,208,512.79 | $7.90 | $1,809.73 | $23.67 |
| Kosovo | Haemophilus influenzae type b | $727,537.65 | $9,737,097.96 | $12.38 | $0.00 | -$1.00 | $7,566.77 | $98.79 |
| Kosovo | Hepatitis B | $717,354.03 | $156,231.04 | -$0.78 | $0.00 | -$1.00 | $1,607.21 | $46.11 |
| Kosovo | Hepatitis B Birth Dose | $756,625.55 | $1,963,018.04 | $1.59 | $0.00 | -$1.00 | $4,199.70 | $154.04 |
| Kosovo | Human Papillomavirus | $112,048.71 | $14,869,545.47 | $131.71 | $0.00 | -$1.00 | $38.15 | $0.52 |
| Kosovo | Measles | $3,338,310.70 | $141,217,952.02 | $41.30 | $0.00 | -$1.00 | $2,074.80 | $25.06 |
| Kosovo | Pneumococcal Conjugate Vaccine | $4,306,896.97 | $88,260,734.64 | $19.49 | $0.00 | -$1.00 | $61,889.07 | $794.87 |
| Kosovo | Rotavirus | $1,580,555.99 | $438,425.01 | -$0.72 | $0.00 | -$1.00 | $2,226,906.31 | $15,812.86 |
| Kosovo | Rubella | $534,227.89 | $1,251,809.65 | $1.34 | $0.00 | -$1.00 | $83,408.90 | $282.63 |
| Kyrgyzstan | DTP | $7,011,217.54 | $249,729,779.26 | $34.62 | $233,094,584.02 | $32.25 | $2,194.17 | $30.84 |
| Kyrgyzstan | Haemophilus influenzae type b | $2,235,859.26 | $62,725,994.15 | $27.05 | $154,308,519.25 | $68.02 | $1,057.12 | $14.55 |
| Kyrgyzstan | Hepatitis B | $2,241,051.82 | $1,045,884.55 | -$0.53 | $870,029,031.94 | $387.22 | $187.90 | $5.13 |
| Kyrgyzstan | Hepatitis B Birth Dose | $2,305,102.24 | $6,540,530.11 | $1.84 | $107,086,124.27 | $45.46 | $1,568.29 | $60.88 |
| Kyrgyzstan | Human Papillomavirus | $3,107,398.84 | $4,900,126.18 | $0.58 | $171,574,563.80 | $54.21 | $1,355.81 | $37.70 |
| Kyrgyzstan | Measles | $6,033,882.79 | $240,790,597.24 | $38.91 | $480,620,867.09 | $78.65 | $914.83 | $12.98 |
| Kyrgyzstan | Pneumococcal Conjugate Vaccine | $16,036,135.17 | $85,311,851.54 | $4.32 | $143,188,352.64 | $7.93 | $8,168.76 | $111.67 |
| Kyrgyzstan | Rotavirus | $7,577,216.92 | $7,325,804.53 | -$0.03 | $11,071,324.36 | $0.46 | $49,943.48 | $692.78 |
| Kyrgyzstan | Rubella | $2,536,616.61 | $17,258,488.10 | $5.80 | $41,905,463.81 | $15.52 | $4,418.61 | $55.66 |
| Lao PDR | DTP | $12,759,184.81 | $967,958,629.60 | $74.86 | $666,197,538.78 | $51.21 | $1,349.01 | $19.59 |
| Lao PDR | Haemophilus influenzae type b | $4,086,820.47 | $185,064,759.63 | $44.28 | $320,256,659.30 | $77.36 | $899.36 | $12.83 |
| Lao PDR | Hepatitis B | $4,086,820.47 | $1,373,470.74 | -$0.66 | $668,407,531.75 | $162.55 | $430.92 | $14.35 |
| Lao PDR | Hepatitis B Birth Dose | $3,222,448.58 | $14,156,333.77 | $3.39 | $188,527,909.76 | $57.50 | $1,204.81 | $45.81 |
| Lao PDR | Human Papillomavirus | $9,299,908.88 | $18,626,318.37 | $1.00 | $323,758,036.64 | $33.81 | $2,016.28 | $44.17 |
| Lao PDR | Japanese Encephalitis | $8,689,235.03 | $46,274,560.77 | $4.33 | $45,075,982.51 | $4.19 | $13,556.36 | $129.82 |
| Lao PDR | Measles | $10,981,474.63 | $1,244,719,120.08 | $112.35 | $2,155,461,353.68 | $195.28 | $359.17 | $5.30 |
| Lao PDR | Pneumococcal Conjugate Vaccine | $27,636,636.44 | $200,699,324.69 | $6.26 | $295,207,106.41 | $9.68 | $6,600.06 | $93.20 |
| Lao PDR | Rotavirus | $7,497,339.07 | $26,616,773.63 | $2.55 | $47,226,196.05 | $5.30 | $11,301.52 | $191.20 |
| Lao PDR | Rubella | $3,105,242.56 | $6,552,882.37 | $1.11 | $15,660,282.09 | $4.04 | $13,974.41 | $253.21 |
| Lao PDR | Typhoid Conjugate Vaccine | $12,653,081.88 | $56,008,944.47 | $3.43 | $59,444,107.61 | $3.70 | $15,046.13 | $316.31 |
| Lesotho | DTP | $4,438,959.14 | $273,978,054.05 | $60.72 | $139,996,945.45 | $30.54 | $859.93 | $14.97 |
| Lesotho | Haemophilus influenzae type b | $1,471,567.90 | $22,020,893.78 | $13.96 | $28,530,732.36 | $18.39 | $1,400.07 | $25.31 |
| Lesotho | Hepatitis B | $1,471,567.90 | $278,968.36 | -$0.81 | $118,443,035.23 | $79.49 | $337.25 | $9.92 |
| Lesotho | Hepatitis B Birth Dose | $679,598.89 | $1,151,796.55 | $0.69 | $7,752,998.70 | $10.41 | $2,320.29 | $104.46 |
| Lesotho | Human Papillomavirus | $4,503,048.44 | $12,199,860.08 | $1.71 | $166,149,112.63 | $35.90 | $743.53 | $15.35 |
| Lesotho | Measles | $4,012,310.11 | $111,408,376.96 | $26.77 | $139,714,895.37 | $33.82 | $778.12 | $14.34 |
| Lesotho | Pneumococcal Conjugate Vaccine | $9,005,892.03 | $26,023,873.80 | $1.89 | $25,763,268.83 | $1.86 | $9,484.94 | $163.93 |
| Lesotho | Rotavirus | $4,697,111.50 | $10,499,463.71 | $1.24 | $13,808,198.47 | $1.94 | $9,217.40 | $190.75 |
| Lesotho | Rubella | $1,382,470.37 | $2,414,212.50 | $0.75 | $3,693,684.29 | $1.67 | $10,203.26 | $100.42 |
| Liberia | Cholera | $2,072,836.42 | $3,216.88 | -$1.00 | $20,006.55 | -$0.99 | $2,148,489.05 | $59,986.71 |
| Liberia | DTP | $12,133,830.10 | $239,461,342.45 | $18.74 | $136,560,390.02 | $10.25 | $1,846.78 | $29.89 |
| Liberia | Haemophilus influenzae type b | $4,121,909.04 | $71,522,735.43 | $16.35 | $105,683,331.96 | $24.64 | $810.69 | $12.27 |
| Liberia | Hepatitis B | $4,121,909.04 | $195,462.09 | -$0.95 | $470,375,835.24 | $113.12 | $182.15 | $5.67 |
| Liberia | Hepatitis B Birth Dose | $1,756,184.88 | $7,259,817.05 | $3.13 | $63,266,938.65 | $35.03 | $549.02 | $28.47 |
| Liberia | Human Papillomavirus | $8,594,307.62 | $24,915,537.73 | $1.90 | $350,337,328.53 | $39.76 | $517.16 | $16.87 |
| Liberia | Measles | $22,244,232.04 | $866,963,994.08 | $37.97 | $1,276,112,484.55 | $56.37 | $361.32 | $5.65 |
| Liberia | Pneumococcal Conjugate Vaccine | $23,554,267.46 | $71,394,115.15 | $2.03 | $90,428,494.63 | $2.84 | $5,409.90 | $80.70 |
| Liberia | Rotavirus | $13,419,902.02 | $21,164,148.59 | $0.58 | $30,643,976.28 | $1.28 | $9,091.96 | $170.02 |
| Liberia | Rubella | $1,612,533.52 | $15,236,162.72 | $8.45 | $29,385,319.61 | $17.22 | $1,079.92 | $13.07 |
| Liberia | Typhoid Conjugate Vaccine | $15,852,721.63 | $132,129,913.90 | $7.33 | $187,668,507.72 | $10.84 | $1,812.61 | $47.77 |
| Liberia | Yellow Fever | $8,097,404.46 | $54,103.46 | -$0.99 | $166,887,362.61 | $19.61 | $1,007.56 | $27.42 |
| Madagascar | Cholera | $274,860,702.15 | $1,448,786.11 | -$0.99 | $1,892,483.41 | -$0.99 | $1,960,702.03 | $112,872.94 |
| Madagascar | DTP | $46,999,089.62 | $1,598,598,170.07 | $33.01 | $882,688,963.87 | $17.78 | $724.06 | $11.41 |
| Madagascar | Haemophilus influenzae type b | $14,945,300.13 | $181,007,881.96 | $11.11 | $260,191,377.14 | $16.41 | $780.30 | $11.36 |
| Madagascar | Hepatitis B | $14,945,300.13 | $1,331,993.06 | -$0.91 | $630,075,852.02 | $41.16 | $322.23 | $9.93 |
| Madagascar | Human Papillomavirus | $47,784,093.68 | $101,601,384.37 | $1.13 | $1,365,284,709.94 | $27.57 | $475.28 | $9.08 |
| Madagascar | Measles | $94,132,933.76 | $1,529,677,311.18 | $15.25 | $2,035,130,823.67 | $20.62 | $625.28 | $9.38 |
| Madagascar | Pneumococcal Conjugate Vaccine | $116,903,560.39 | $186,408,155.28 | $0.59 | $225,974,119.74 | $0.93 | $7,040.03 | $101.34 |
| Madagascar | Rotavirus | $43,761,450.37 | $72,260,447.88 | $0.65 | $101,776,304.54 | $1.33 | $5,854.73 | $103.76 |
| Madagascar | Rubella | $6,687,852.36 | $22,704,399.77 | $2.39 | $42,990,680.88 | $5.43 | $1,992.69 | $27.94 |
| Madagascar | Typhoid Conjugate Vaccine | $60,973,181.77 | $239,725,178.99 | $2.93 | $273,466,992.87 | $3.49 | $2,796.65 | $62.77 |
| Malawi | Cholera | $11,241,215.50 | $705,967.54 | -$0.94 | $811,592.89 | -$0.93 | $219,377.90 | $5,944.38 |
| Malawi | DTP | $38,312,830.73 | $1,335,081,987.32 | $33.85 | $694,536,639.62 | $17.13 | $892.54 | $13.34 |
| Malawi | Haemophilus influenzae type b | $12,326,424.24 | $167,724,215.79 | $12.61 | $213,816,577.19 | $16.35 | $932.85 | $15.21 |
| Malawi | Hepatitis B | $12,326,424.24 | $939,136.48 | -$0.92 | $603,186,311.82 | $47.93 | $330.68 | $10.18 |
| Malawi | Hepatitis B Birth Dose | $125,739.06 | $158,390.69 | $0.26 | $1,185,711.26 | $8.43 | $1,660.00 | $69.57 |
| Malawi | Human Papillomavirus | $23,864,129.69 | $124,262,155.57 | $4.21 | $1,375,661,367.41 | $56.65 | $273.61 | $7.30 |
| Malawi | Measles | $34,608,814.97 | $1,093,868,173.11 | $30.61 | $1,386,047,794.41 | $39.05 | $403.68 | $6.49 |
| Malawi | Pneumococcal Conjugate Vaccine | $87,366,540.95 | $183,764,902.15 | $1.10 | $173,563,221.14 | $0.99 | $8,145.82 | $121.30 |
| Malawi | Rotavirus | $39,214,940.33 | $53,624,715.23 | $0.37 | $71,137,203.86 | $0.81 | $8,929.30 | $156.43 |
| Malawi | Rubella | $12,710,284.31 | $35,024,663.33 | $1.76 | $65,866,740.92 | $4.18 | $3,106.98 | $38.84 |
| Malawi | Typhoid Conjugate Vaccine | $30,285,006.45 | $50,802,271.77 | $0.68 | $61,641,530.02 | $1.04 | $7,885.08 | $184.03 |
| Maldives | DTP | $2,037,890.05 | $24,199,165.60 | $10.87 | $62,525,911.53 | $29.68 | $44,444.61 | $551.21 |
| Maldives | Hepatitis B | $676,929.55 | $166,806.98 | -$0.75 | $204,232,006.42 | $300.70 | $4,533.42 | $122.97 |
| Maldives | Hepatitis B Birth Dose | $680,771.04 | $472,961.24 | -$0.31 | $30,991,859.71 | $44.52 | $30,016.77 | $684.31 |
| Maldives | Human Papillomavirus | $588,393.98 | $12,971,749.85 | $21.05 | $1,161,225,628.53 | $1,972.55 | $699.38 | $10.93 |
| Maldives | Measles | $3,211,472.01 | $167,630,425.49 | $51.20 | $971,344,593.05 | $301.46 | $4,518.59 | $56.72 |
| Maldives | Rubella | $448,751.75 | $3,201,110.97 | $6.13 | $18,230,959.23 | $39.63 | $33,659.18 | $547.76 |
| Mali | Cholera | $11,777,056.88 | $352,172.95 | -$0.97 | $530,203.10 | -$0.95 | $574,257.28 | $33,320.09 |
| Mali | DTP | $40,784,642.26 | $987,228,129.04 | $23.21 | $633,150,518.00 | $14.52 | $1,682.45 | $27.93 |
| Mali | Haemophilus influenzae type b | $13,216,238.35 | $666,626,893.07 | $49.44 | $1,128,194,303.90 | $84.36 | $305.93 | $4.92 |
| Mali | Hepatitis B | $13,216,238.35 | $4,051,926.70 | -$0.69 | $2,555,348,996.85 | $192.35 | $135.07 | $4.39 |
| Mali | Hepatitis B Birth Dose | $128,650.89 | $302,203.73 | $1.35 | $2,980,252.44 | $22.17 | $1,067.56 | $51.98 |
| Mali | Human Papillomavirus | $7,809,812.02 | $27,969,827.67 | $2.58 | $375,615,559.11 | $47.10 | $532.10 | $19.07 |
| Mali | Measles | $78,140,510.34 | $7,277,299,787.51 | $92.13 | $12,322,516,652.18 | $156.70 | $165.39 | $2.71 |
| Mali | Meningococcal A | $48,092,863.97 | $140,211,151.64 | $1.92 | $273,205,877.78 | $4.68 | $4,560.64 | $69.48 |
| Mali | Meningococcal C, W, Y, and X | $84,326,412.00 | $55,175,006.80 | -$0.35 | $105,756,697.99 | $0.25 | $20,514.18 | $317.21 |
| Mali | Pneumococcal Conjugate Vaccine | $87,785,603.71 | $677,609,622.18 | $6.72 | $1,029,547,434.03 | $10.73 | $2,229.73 | $35.47 |
| Mali | Rotavirus | $53,547,414.47 | $91,583,376.67 | $0.71 | $157,015,645.10 | $1.93 | $8,934.54 | $163.23 |
| Mali | Rubella | $10,054,103.28 | $134,653,944.91 | $12.39 | $305,323,325.94 | $29.37 | $845.10 | $10.26 |
| Mali | Typhoid Conjugate Vaccine | $58,740,339.99 | $262,531,324.69 | $3.47 | $389,726,555.43 | $5.63 | $3,849.28 | $99.40 |
| Mali | Yellow Fever | $20,917,486.46 | $2,575,707.05 | -$0.88 | $467,687,783.04 | $21.36 | $1,169.39 | $32.34 |
| Marshall Islands | DTP | $264,363.04 | $0.00 | -$1.00 | $0.00 | -$1.00 | . | . |
| Marshall Islands | Haemophilus influenzae type b | $78,974.42 | $1,959,081.16 | $23.81 | $3,510,348.09 | $43.45 | $10,392.84 | $151.84 |
| Marshall Islands | Hepatitis B | $89,714.18 | $21,000.94 | -$0.77 | $46,266,387.25 | $514.71 | $891.43 | $26.20 |
| Marshall Islands | Hepatitis B Birth Dose | $100,639.17 | $234,283.67 | $1.33 | $6,450,412.92 | $63.09 | $7,181.37 | $195.05 |
| Marshall Islands | Human Papillomavirus | $89,036.94 | $255,733.30 | $1.87 | $12,543,315.33 | $139.88 | $3,350.65 | $110.19 |
| Marshall Islands | Measles | $200,358.81 | $16,375,746.25 | $80.73 | $61,927,105.33 | $308.08 | $1,488.57 | $21.90 |
| Marshall Islands | Pneumococcal Conjugate Vaccine | $459,219.40 | $5,661,650.94 | $11.33 | $2,484,362.46 | $4.41 | $86,094.02 | $1,246.92 |
| Marshall Islands | Rotavirus | $341,608.07 | $35,263.51 | -$0.90 | $441,425.95 | $0.29 | $361,618.50 | $5,336.86 |
| Marshall Islands | Rubella | $59,787.05 | $201,011.70 | $2.36 | $845,503.78 | $13.14 | $33,942.23 | $450.29 |
| Mauritania | Cholera | $489,977.38 | $159.77 | -$1.00 | $4,483.52 | -$0.99 | $9,399,033.27 | $529,567.18 |
| Mauritania | DTP | $10,455,779.02 | $791,404,782.43 | $74.69 | $602,466,090.43 | $56.62 | $1,460.18 | $21.37 |
| Mauritania | Haemophilus influenzae type b | $3,599,390.27 | $213,664,051.90 | $58.36 | $422,167,615.71 | $116.29 | $716.15 | $10.61 |
| Mauritania | Hepatitis B | $3,599,390.27 | $7,512,986.98 | $1.09 | $1,991,121,266.10 | $552.18 | $151.84 | $4.00 |
| Mauritania | Hepatitis B Birth Dose | $2,368,584.35 | $17,246,132.78 | $6.28 | $227,607,916.46 | $95.09 | $903.34 | $37.50 |
| Mauritania | Human Papillomavirus | $4,137,670.67 | $33,434,774.43 | $7.08 | $610,541,724.74 | $146.56 | $567.89 | $12.82 |
| Mauritania | Measles | $8,860,193.47 | $1,906,382,854.94 | $214.16 | $3,791,881,707.71 | $426.97 | $196.83 | $2.96 |
| Mauritania | Meningococcal A | $5,523,710.02 | $43,770,864.87 | $6.92 | $97,267,276.50 | $16.61 | $4,963.33 | $72.42 |
| Mauritania | Pneumococcal Conjugate Vaccine | $21,803,923.94 | $256,479,041.45 | $10.76 | $398,131,616.97 | $17.26 | $4,600.27 | $67.82 |
| Mauritania | Rotavirus | $11,750,185.38 | $68,463,045.74 | $4.83 | $124,236,924.85 | $9.57 | $7,954.61 | $135.99 |
| Mauritania | Rubella | $3,257,125.62 | $22,447,700.45 | $5.89 | $66,227,244.14 | $19.33 | $4,169.20 | $58.12 |
| Mauritania | Typhoid Conjugate Vaccine | $12,306,586.61 | $153,666,726.65 | $11.49 | $271,844,191.70 | $21.09 | $3,883.81 | $98.24 |
| Mauritania | Yellow Fever | $3,777,757.01 | $4,347,258.46 | $0.15 | $293,725,510.83 | $76.75 | $1,119.84 | $31.34 |
| Micronesia | DTP | $338,810.52 | $24,423,463.80 | $71.09 | $28,607,055.58 | $83.43 | $2,534.83 | $37.95 |
| Micronesia | Haemophilus influenzae type b | $99,583.54 | $2,405,166.71 | $23.15 | $6,821,098.30 | $67.50 | $3,122.48 | $45.35 |
| Micronesia | Hepatitis B | $119,077.30 | $32,662.65 | -$0.73 | $71,975,909.21 | $603.45 | $354.82 | $10.99 |
| Micronesia | Hepatitis B Birth Dose | $115,592.95 | $264,172.97 | $1.29 | $8,434,119.38 | $71.96 | $2,934.07 | $68.85 |
| Micronesia | Human Papillomavirus | $145,958.09 | $325,137.42 | $1.23 | $13,317,799.66 | $90.24 | $2,298.62 | $64.90 |
| Micronesia | Measles | $282,464.80 | $14,875,213.75 | $51.66 | $41,763,952.74 | $146.86 | $1,446.78 | $19.70 |
| Micronesia | Pneumococcal Conjugate Vaccine | $735,724.07 | $4,697,032.16 | $5.38 | $8,198,729.21 | $10.14 | $19,239.33 | $277.01 |
| Micronesia | Rotavirus | $416,794.23 | $77,780.00 | -$0.81 | $460,388.43 | $0.10 | $192,772.46 | $2,769.64 |
| Micronesia | Rubella | $84,188.08 | $351,712.92 | $3.18 | $1,381,633.96 | $15.41 | $12,916.79 | $147.71 |
| Micronesia | Typhoid Conjugate Vaccine | $230,648.98 | $193,259.21 | -$0.16 | $219,835.14 | -$0.05 | $222,351.05 | $1,975.03 |
| Moldova | DTP | $3,237,189.31 | $167,450,948.98 | $50.73 | $240,943,496.80 | $73.43 | $5,212.94 | $73.61 |
| Moldova | Haemophilus influenzae type b | $1,046,969.49 | $10,500,177.99 | $9.03 | $34,295,759.82 | $31.76 | $11,853.20 | $155.37 |
| Moldova | Hepatitis B | $1,025,600.67 | $251,052.94 | -$0.76 | $488,162,706.74 | $474.98 | $815.69 | $25.20 |
| Moldova | Hepatitis B Birth Dose | $1,114,861.86 | $8,971,988.08 | $7.05 | $229,881,590.78 | $205.20 | $1,882.69 | $81.71 |
| Moldova | Human Papillomavirus | $2,162,661.15 | $3,682,400.70 | $0.70 | $235,506,369.90 | $107.90 | $3,559.70 | $82.82 |
| Moldova | Measles | $2,823,894.04 | $130,654,499.75 | $45.27 | $381,877,993.00 | $134.23 | $2,870.44 | $40.01 |
| Moldova | Pneumococcal Conjugate Vaccine | $5,773,062.46 | $23,682,966.10 | $3.10 | $33,162,446.87 | $4.74 | $67,564.72 | $887.16 |
| Moldova | Rotavirus | $2,612,635.02 | $1,155,054.43 | -$0.56 | $1,928,565.84 | -$0.26 | $525,578.76 | $5,430.62 |
| Moldova | Rubella | $869,947.73 | $7,285,493.01 | $7.37 | $28,168,276.92 | $31.38 | $11,984.26 | $189.54 |
| Mongolia | DTP | $5,630,241.65 | $664,979,079.45 | $117.11 | $963,124,633.01 | $170.06 | $2,054.57 | $28.74 |
| Mongolia | Haemophilus influenzae type b | $1,860,340.49 | $60,810,300.24 | $31.69 | $205,382,488.90 | $109.40 | $3,181.73 | $42.98 |
| Mongolia | Hepatitis B | $1,812,867.65 | $1,803,467.00 | -$0.01 | $4,041,233,689.21 | $2,228.19 | $157.57 | $4.55 |
| Mongolia | Hepatitis B Birth Dose | $1,869,642.10 | $22,972,981.01 | $11.29 | $627,921,569.77 | $334.85 | $1,045.89 | $36.37 |
| Mongolia | Human Papillomavirus | $2,009,275.55 | $9,420,118.56 | $3.69 | $607,267,193.48 | $301.23 | $1,205.79 | $29.75 |
| Mongolia | Measles | $4,700,931.39 | $755,261,149.09 | $159.66 | $2,712,718,337.00 | $576.06 | $608.76 | $8.62 |
| Mongolia | Pneumococcal Conjugate Vaccine | $10,957,299.67 | $90,273,138.55 | $7.24 | $172,767,654.93 | $14.77 | $22,279.96 | $296.68 |
| Mongolia | Rotavirus | $5,426,842.36 | $6,672,880.27 | $0.23 | $17,813,724.15 | $2.28 | $111,209.90 | $1,503.37 |
| Mongolia | Rubella | $1,618,130.51 | $27,596,727.71 | $16.05 | $106,545,858.59 | $64.85 | $5,335.20 | $68.27 |
| Mongolia | Typhoid Conjugate Vaccine | $5,170,709.90 | $20,905,058.73 | $3.04 | $45,634,933.35 | $7.83 | $41,264.18 | $911.52 |
| Morocco | DTP | $69,885,496.34 | $2,847,929,404.76 | $39.75 | $3,050,831,577.22 | $42.65 | $4,202.25 | $56.17 |
| Morocco | Haemophilus influenzae type b | $22,783,896.81 | $463,903,131.28 | $19.36 | $1,234,766,425.54 | $53.19 | $3,385.80 | $43.61 |
| Morocco | Hepatitis B | $23,138,651.44 | $3,732,448.35 | -$0.84 | $3,458,068,167.61 | $148.45 | $1,227.43 | $35.44 |
| Morocco | Hepatitis B Birth Dose | $18,507,329.39 | $20,342,701.07 | $0.10 | $425,492,990.32 | $21.99 | $7,961.15 | $298.17 |
| Morocco | Human Papillomavirus | $44,170,789.43 | $185,647,127.62 | $3.20 | $5,327,304,349.75 | $119.61 | $1,507.84 | $23.86 |
| Morocco | Measles | $55,565,694.56 | $10,584,975,035.45 | $189.49 | $29,157,981,294.20 | $523.75 | $349.60 | $4.78 |
| Morocco | Pneumococcal Conjugate Vaccine | $134,004,716.86 | $544,342,989.23 | $3.06 | $1,056,980,163.54 | $6.89 | $23,247.64 | $296.65 |
| Morocco | Rotavirus | $118,311,903.79 | $96,960,848.66 | -$0.18 | $242,728,827.65 | $1.05 | $89,424.15 | $1,217.01 |
| Morocco | Rubella | $18,507,270.87 | $78,745,395.29 | $3.25 | $266,425,833.43 | $13.40 | $12,742.73 | $166.26 |
| Morocco | Typhoid Conjugate Vaccine | $64,370,992.44 | $84,997,004.56 | $0.32 | $180,910,671.42 | $1.81 | $64,819.41 | $2,046.04 |
| Mozambique | Cholera | $59,069,032.57 | $7,289,376.73 | -$0.88 | $10,283,547.43 | -$0.83 | $94,807.35 | $2,516.04 |
| Mozambique | DTP | $34,108,693.16 | $1,521,144,666.82 | $43.60 | $969,932,026.65 | $27.44 | $588.20 | $9.29 |
| Mozambique | Haemophilus influenzae type b | $10,301,257.00 | $324,533,616.37 | $30.50 | $514,406,336.95 | $48.94 | $334.52 | $5.33 |
| Mozambique | Hepatitis B | $10,301,257.00 | $2,773,492.82 | -$0.73 | $1,426,980,917.99 | $137.52 | $120.59 | $3.50 |
| Mozambique | Hepatitis B Birth Dose | $6,212,261.22 | $16,709,467.03 | $1.69 | $158,690,008.03 | $24.54 | $643.70 | $29.30 |
| Mozambique | Human Papillomavirus | $35,864,579.27 | $147,827,396.72 | $3.12 | $1,913,917,652.33 | $52.37 | $311.01 | $8.57 |
| Mozambique | Measles | $29,401,663.21 | $3,086,068,583.97 | $103.96 | $5,078,359,927.56 | $171.72 | $96.82 | $1.59 |
| Mozambique | Pneumococcal Conjugate Vaccine | $82,206,725.13 | $311,827,026.42 | $2.79 | $398,310,456.08 | $3.85 | $3,448.36 | $53.70 |
| Mozambique | Rotavirus | $26,554,194.27 | $57,953,119.48 | $1.18 | $86,842,072.43 | $2.27 | $5,128.55 | $89.26 |
| Mozambique | Rubella | $12,588,045.44 | $41,325,580.56 | $2.28 | $95,910,251.27 | $6.62 | $2,193.63 | $29.05 |
| Mozambique | Typhoid Conjugate Vaccine | $82,167,792.29 | $175,260,651.41 | $1.13 | $246,639,974.77 | $2.00 | $5,486.26 | $136.47 |
| Myanmar | DTP | $47,042,763.23 | $2,693,940,616.98 | $56.27 | $1,932,935,739.47 | $40.09 | $937.86 | $14.04 |
| Myanmar | Haemophilus influenzae type b | $14,708,760.23 | $300,770,533.81 | $19.45 | $521,142,362.16 | $34.43 | $1,087.62 | $15.55 |
| Myanmar | Hepatitis B | $14,708,760.23 | $5,364,309.35 | -$0.64 | $2,715,341,616.70 | $183.61 | $208.74 | $6.79 |
| Myanmar | Hepatitis B Birth Dose | $2,730,743.46 | $11,319,697.57 | $3.15 | $129,454,733.18 | $46.41 | $810.69 | $31.35 |
| Myanmar | Human Papillomavirus | $48,078,772.91 | $151,690,016.54 | $2.16 | $4,345,065,225.44 | $89.37 | $420.89 | $7.55 |
| Myanmar | Japanese Encephalitis | $29,212,595.10 | $126,522,425.00 | $3.33 | $131,189,245.90 | $3.49 | $8,573.79 | $86.73 |
| Myanmar | Measles | $35,613,797.27 | $2,151,654,872.77 | $59.42 | $3,844,933,714.46 | $106.96 | $357.06 | $5.37 |
| Myanmar | Pneumococcal Conjugate Vaccine | $90,660,792.04 | $342,625,284.93 | $2.78 | $449,368,521.98 | $3.96 | $7,768.35 | $110.54 |
| Myanmar | Rotavirus | $62,892,166.78 | $73,000,737.35 | $0.16 | $126,904,756.61 | $1.02 | $19,091.98 | $304.73 |
| Myanmar | Rubella | $14,839,743.21 | $33,654,684.69 | $1.27 | $88,037,093.96 | $4.93 | $6,470.36 | $90.53 |
| Myanmar | Typhoid Conjugate Vaccine | $67,010,825.13 | $73,806,637.58 | $0.10 | $85,591,681.50 | $0.28 | $30,162.43 | $633.17 |
| Namibia | Cholera | $4,428,836.15 | $770,187.46 | -$0.83 | $1,703,351.98 | -$0.62 | $533,141.52 | $31,789.92 |
| Namibia | DTP | $8,986,307.63 | $1,302,071,655.00 | $143.90 | $1,102,165,122.09 | $121.65 | $1,680.25 | $25.34 |
| Namibia | Haemophilus influenzae type b | $2,985,575.81 | $71,477,554.86 | $22.94 | $127,938,261.24 | $41.85 | $4,810.43 | $71.42 |
| Namibia | Hepatitis B | $2,965,600.95 | $1,611,733.14 | -$0.46 | $535,390,475.31 | $179.53 | $1,141.81 | $43.17 |
| Namibia | Hepatitis B Birth Dose | $2,727,110.47 | $9,965,938.29 | $2.65 | $136,443,188.53 | $49.03 | $4,118.17 | $166.41 |
| Namibia | Human Papillomavirus | $3,814,365.94 | $35,985,298.62 | $8.43 | $715,482,270.90 | $186.58 | $1,081.45 | $21.22 |
| Namibia | Measles | $8,097,300.78 | $918,519,329.27 | $112.44 | $1,904,470,286.42 | $234.20 | $875.85 | $14.25 |
| Namibia | Pneumococcal Conjugate Vaccine | $19,770,697.50 | $134,690,029.46 | $5.81 | $125,601,767.21 | $5.35 | $32,441.64 | $480.46 |
| Namibia | Rotavirus | $14,329,341.91 | $28,644,553.08 | $1.00 | $58,237,512.17 | $3.06 | $50,591.37 | $914.52 |
| Namibia | Rubella | $2,244,068.04 | $8,058,323.76 | $2.59 | $12,288,182.14 | $4.48 | $37,885.83 | $728.52 |
| Namibia | Typhoid Conjugate Vaccine | $7,056,868.85 | $34,388,632.43 | $3.87 | $71,608,724.63 | $9.15 | $20,146.49 | $542.47 |
| Nepal | Cholera | $7,974,222.15 | $7,357.52 | -$1.00 | $20,070.39 | -$1.00 | $16,083,088.74 | $918,116.56 |
| Nepal | DTP | $39,400,059.65 | $1,316,520,557.86 | $32.41 | $809,354,305.07 | $19.54 | $1,919.83 | $27.37 |
| Nepal | Haemophilus influenzae type b | $12,917,076.00 | $273,599,476.96 | $20.18 | $426,916,951.51 | $32.05 | $1,192.56 | $16.41 |
| Nepal | Hepatitis B | $12,917,076.00 | $1,004,931.74 | -$0.92 | $1,158,960,759.98 | $88.72 | $439.29 | $12.37 |
| Nepal | Hepatitis B Birth Dose | $3,481,294.25 | $4,176,070.58 | $0.20 | $46,670,712.93 | $12.41 | $3,019.63 | $121.45 |
| Nepal | Human Papillomavirus | $22,924,810.64 | $84,378,141.89 | $2.68 | $1,422,082,351.49 | $61.03 | $648.02 | $13.11 |
| Nepal | Japanese Encephalitis | $26,722,940.68 | $120,505,037.49 | $3.51 | $119,091,422.24 | $3.46 | $8,845.83 | $88.75 |
| Nepal | Measles | $36,682,308.42 | $2,336,355,891.83 | $62.69 | $3,520,156,676.23 | $94.96 | $410.66 | $5.87 |
| Nepal | Pneumococcal Conjugate Vaccine | $76,044,086.00 | $276,623,260.20 | $2.64 | $364,062,271.74 | $3.79 | $8,233.02 | $112.23 |
| Nepal | Rotavirus | $65,946,751.77 | $21,715,015.12 | -$0.67 | $22,426,710.71 | -$0.66 | $116,057.40 | $1,671.65 |
| Nepal | Rubella | $13,131,398.58 | $20,045,356.73 | $0.53 | $39,908,038.09 | $2.04 | $12,966.93 | $216.53 |
| Nepal | Typhoid Conjugate Vaccine | $57,046,679.04 | $80,370,303.33 | $0.41 | $77,582,595.23 | $0.36 | $28,647.62 | $613.39 |
| Nicaragua | DTP | $14,126,988.91 | $205,985,679.58 | $13.58 | $190,104,623.89 | $12.46 | $7,467.90 | $100.55 |
| Nicaragua | Haemophilus influenzae type b | $2,894,322.32 | $28,698,055.80 | $8.92 | $64,831,256.41 | $21.40 | $4,453.88 | $59.67 |
| Nicaragua | Hepatitis B | $2,894,322.32 | $92,347.65 | -$0.97 | $71,683,490.24 | $23.77 | $4,028.13 | $114.92 |
| Nicaragua | Hepatitis B Birth Dose | $1,319,461.99 | $468,863.98 | -$0.64 | $11,548,210.58 | $7.75 | $11,156.11 | $408.90 |
| Nicaragua | Human Papillomavirus | $7,343,540.73 | $10,316,151.73 | $0.40 | $348,657,862.51 | $46.48 | $2,101.34 | $41.03 |
| Nicaragua | Measles | $13,374,994.39 | $566,485,002.78 | $41.35 | $1,280,526,819.07 | $94.74 | $1,042.32 | $14.29 |
| Nicaragua | Pneumococcal Conjugate Vaccine | $19,193,843.19 | $40,758,621.30 | $1.12 | $64,989,131.59 | $2.39 | $29,465.02 | $387.60 |
| Nicaragua | Rotavirus | $9,568,737.84 | $12,258,496.16 | $0.28 | $23,252,490.81 | $1.43 | $41,055.44 | $543.64 |
| Nicaragua | Rubella | $2,198,806.77 | $2,187,877.98 | $0.00 | $5,785,708.31 | $1.63 | $37,914.61 | $711.31 |
| Niger | Cholera | $24,365,549.02 | $1,178,286.98 | -$0.95 | $1,833,781.91 | -$0.92 | $232,325.24 | $7,635.02 |
| Niger | DTP | $44,930,567.69 | $688,704,849.82 | $14.33 | $468,806,866.81 | $9.43 | $1,663.54 | $27.30 |
| Niger | Haemophilus influenzae type b | $14,536,954.49 | $718,147,196.59 | $48.40 | $1,255,239,607.41 | $85.35 | $201.34 | $3.08 |
| Niger | Hepatitis B | $14,536,954.49 | $2,996,633.24 | -$0.79 | $2,271,419,012.87 | $155.25 | $111.27 | $3.08 |
| Niger | Hepatitis B Birth Dose | $91,179.11 | $207,911.82 | $1.28 | $2,144,525.09 | $22.52 | $674.82 | $32.63 |
| Niger | Measles | $88,369,650.07 | $4,947,601,064.02 | $54.99 | $8,664,227,246.07 | $97.05 | $177.24 | $2.72 |
| Niger | Meningococcal A | $52,557,182.60 | $98,448,433.64 | $0.87 | $209,689,709.76 | $2.99 | $4,512.15 | $66.08 |
| Niger | Meningococcal C, W, Y, and X | $104,926,746.81 | $42,471,584.54 | -$0.60 | $87,086,485.99 | -$0.17 | $21,478.87 | $321.47 |
| Niger | Pneumococcal Conjugate Vaccine | $116,688,657.15 | $700,495,285.24 | $5.00 | $1,093,625,102.46 | $8.37 | $1,854.98 | $27.93 |
| Niger | Rotavirus | $50,860,929.75 | $224,277,615.62 | $3.41 | $400,146,063.25 | $6.87 | $2,209.83 | $47.25 |
| Niger | Rubella | $6,157,990.99 | $71,564,709.22 | $10.62 | $162,648,879.29 | $25.41 | $620.09 | $7.45 |
| Niger | Typhoid Conjugate Vaccine | $74,688,971.18 | $241,810,503.78 | $2.24 | $388,572,954.86 | $4.20 | $3,408.66 | $86.19 |
| Niger | Yellow Fever | $69,876,393.09 | $2,984,828.40 | -$0.96 | $656,742,238.49 | $8.40 | $1,855.46 | $47.15 |
| Nigeria | Cholera | $130,683,482.63 | $153,275,501.98 | $0.17 | $175,457,126.23 | $0.34 | $36,325.32 | $1,242.70 |
| Nigeria | DTP | $418,928,405.79 | $39,048,119,767.16 | $92.21 | $17,715,178,337.36 | $41.29 | $1,174.57 | $21.70 |
| Nigeria | Haemophilus influenzae type b | $134,690,211.41 | $8,436,679,909.67 | $61.64 | $10,449,736,726.16 | $76.58 | $640.21 | $11.04 |
| Nigeria | Hepatitis B | $138,107,488.44 | $114,898,736.27 | -$0.17 | $32,024,543,625.93 | $230.88 | $214.20 | $6.77 |
| Nigeria | Hepatitis B Birth Dose | $95,498,709.96 | $561,398,064.25 | $4.88 | $4,094,453,394.74 | $41.87 | $1,161.73 | $60.06 |
| Nigeria | Human Papillomavirus | $203,186,940.86 | $1,216,743,927.81 | $4.99 | $13,115,409,394.02 | $63.55 | $768.38 | $14.87 |
| Nigeria | Measles | $920,473,540.67 | $88,157,222,090.42 | $94.77 | $106,381,621,132.11 | $114.57 | $429.58 | $7.57 |
| Nigeria | Meningococcal A | $248,941,157.82 | $568,957,338.31 | $1.29 | $667,739,009.82 | $1.68 | $18,596.78 | $339.66 |
| Nigeria | Pneumococcal Conjugate Vaccine | $873,110,347.35 | $7,759,820,946.78 | $7.89 | $8,462,727,162.02 | $8.69 | $5,123.14 | $88.13 |
| Nigeria | Rotavirus | $524,107,769.90 | $5,460,195,340.06 | $9.42 | $7,017,826,595.46 | $12.39 | $3,679.33 | $87.64 |
| Nigeria | Rubella | $93,425,154.62 | $3,655,479,455.33 | $38.13 | $5,900,384,613.35 | $62.16 | $775.74 | $9.07 |
| Nigeria | Typhoid Conjugate Vaccine | $1,314,381,004.03 | $15,176,132,186.37 | $10.55 | $16,335,894,422.62 | $11.43 | $3,909.69 | $117.20 |
| Nigeria | Yellow Fever | $374,904,274.42 | $144,801,874.05 | -$0.61 | $17,631,866,295.20 | $46.03 | $1,059.68 | $28.62 |
| North Macedonia | DTP | $2,884,803.85 | $42,961,477.00 | $13.89 | $76,705,767.26 | $25.59 | $21,802.80 | $284.08 |
| North Macedonia | Haemophilus influenzae type b | $955,529.24 | $3,301,823.43 | $2.46 | $10,211,515.78 | $9.69 | $54,204.27 | $586.63 |
| North Macedonia | Hepatitis B | $966,322.76 | $288,659.30 | -$0.70 | $298,229,243.79 | $307.62 | $1,877.02 | $59.74 |
| North Macedonia | Hepatitis B Birth Dose | $1,060,734.59 | $4,548,558.74 | $3.29 | $128,324,063.55 | $119.98 | $4,785.49 | $178.43 |
| North Macedonia | Human Papillomavirus | $2,217,676.88 | $8,428,792.76 | $2.80 | $920,237,292.27 | $413.96 | $1,403.44 | $20.66 |
| North Macedonia | Measles | $2,491,481.42 | $131,111,779.06 | $51.62 | $529,359,567.69 | $211.47 | $2,727.50 | $33.82 |
| North Macedonia | Pneumococcal Conjugate Vaccine | $4,550,085.59 | $19,195,588.22 | $3.22 | $9,091,048.39 | $1.00 | $290,727.25 | $3,298.87 |
| North Macedonia | Rotavirus | $4,491,630.29 | $1,464,488.89 | -$0.67 | $2,477,137.27 | -$0.45 | $1,051,948.99 | $10,923.38 |
| North Macedonia | Rubella | $686,444.37 | $2,267,454.06 | $2.30 | $4,118,290.32 | $5.00 | $92,972.98 | $498.69 |
| Pakistan | Cholera | $296,652,956.97 | $2,483,431.91 | -$0.99 | $2,964,465.58 | -$0.99 | $4,017,292.42 | $144,484.22 |
| Pakistan | DTP | $268,542,691.11 | $27,480,450,974.57 | $101.33 | $14,437,332,543.65 | $52.76 | $760.41 | $11.32 |
| Pakistan | Haemophilus influenzae type b | $87,292,516.34 | $5,315,608,094.39 | $59.89 | $6,602,462,866.18 | $74.64 | $540.57 | $7.65 |
| Pakistan | Hepatitis B | $87,292,516.34 | $19,589,382.17 | -$0.78 | $9,463,747,661.68 | $107.41 | $377.13 | $12.70 |
| Pakistan | Hepatitis B Birth Dose | $31,494,903.32 | $79,245,573.29 | $1.52 | $964,967,266.01 | $29.64 | $1,320.67 | $59.29 |
| Pakistan | Human Papillomavirus | $234,444,148.47 | $242,558,860.09 | $0.03 | $3,881,808,811.61 | $15.56 | $2,432.11 | $41.65 |
| Pakistan | Japanese Encephalitis | $162,425,140.67 | $61,277,839.77 | -$0.62 | $80,536,379.87 | -$0.50 | $83,230.44 | $1,124.10 |
| Pakistan | Measles | $386,767,975.71 | $51,250,682,078.44 | $131.51 | $68,656,491,491.30 | $176.51 | $230.55 | $3.39 |
| Pakistan | Pneumococcal Conjugate Vaccine | $578,843,075.86 | $6,155,956,249.65 | $9.63 | $5,827,642,710.07 | $9.07 | $4,061.82 | $57.23 |
| Pakistan | Rotavirus | $296,059,649.84 | $919,126,853.76 | $2.10 | $1,067,896,679.50 | $2.61 | $11,336.21 | $175.12 |
| Pakistan | Rubella | $93,983,800.70 | $542,748,497.93 | $4.77 | $1,022,448,465.29 | $9.88 | $3,734.93 | $69.63 |
| Pakistan | Typhoid Conjugate Vaccine | $292,221,862.21 | $343,117,051.58 | $0.17 | $148,233,146.06 | -$0.49 | $82,027.38 | $1,884.62 |
| Papua New Guinea | DTP | $6,727,759.23 | $1,174,905,938.07 | $173.64 | $923,383,735.88 | $136.25 | $831.59 | $12.66 |
| Papua New Guinea | Haemophilus influenzae type b | $1,724,062.17 | $141,363,937.78 | $80.99 | $275,002,051.17 | $158.51 | $719.12 | $10.78 |
| Papua New Guinea | Hepatitis B | $1,724,062.17 | $1,697,786.80 | -$0.02 | $1,527,078,402.71 | $884.74 | $129.50 | $4.32 |
| Papua New Guinea | Hepatitis B Birth Dose | $3,073,564.60 | $32,649,627.12 | $9.62 | $458,105,638.46 | $148.05 | $762.83 | $30.98 |
| Papua New Guinea | Human Papillomavirus | $9,811,580.31 | $49,149,121.33 | $4.01 | $918,367,443.64 | $92.60 | $1,207.57 | $42.00 |
| Papua New Guinea | Japanese Encephalitis | $2,042,748.23 | $16,793,229.23 | $7.22 | $17,127,788.07 | $7.38 | $13,224.88 | $126.85 |
| Papua New Guinea | Measles | $8,606,143.03 | $2,038,744,793.34 | $235.89 | $3,886,303,096.05 | $450.57 | $252.71 | $3.83 |
| Papua New Guinea | Pneumococcal Conjugate Vaccine | $13,037,195.34 | $149,744,896.37 | $10.49 | $219,691,589.59 | $15.85 | $6,816.65 | $101.04 |
| Papua New Guinea | Rotavirus | $4,231,092.35 | $19,339,184.32 | $3.57 | $36,038,520.02 | $7.52 | $13,018.59 | $254.10 |
| Papua New Guinea | Rubella | $2,671,719.33 | $81,739,271.07 | $29.59 | $209,563,222.19 | $77.44 | $1,444.18 | $18.65 |
| Papua New Guinea | Typhoid Conjugate Vaccine | $8,328,195.92 | $1,094,147,684.83 | $130.38 | $1,992,264,194.50 | $238.22 | $491.15 | $19.03 |
| Paraguay | DTP | $13,287,267.14 | $892,671,211.15 | $66.18 | $1,154,454,114.41 | $85.88 | $4,446.26 | $60.69 |
| Paraguay | Haemophilus influenzae type b | $4,852,477.37 | $66,527,345.79 | $12.71 | $204,768,537.02 | $41.20 | $9,156.99 | $115.92 |
| Paraguay | Hepatitis B | $4,484,321.77 | $291,856.67 | -$0.93 | $276,411,057.80 | $60.64 | $6,267.74 | $185.05 |
| Paraguay | Hepatitis B Birth Dose | $1,356,730.70 | $1,196,860.94 | -$0.12 | $46,708,633.79 | $33.43 | $11,130.26 | $422.75 |
| Paraguay | Human Papillomavirus | $7,564,607.94 | $52,324,527.65 | $5.92 | $1,983,632,960.71 | $261.23 | $1,473.44 | $35.17 |
| Paraguay | Measles | $14,741,222.42 | $1,612,036,703.85 | $108.36 | $4,937,977,260.45 | $333.98 | $1,153.62 | $15.85 |
| Paraguay | Pneumococcal Conjugate Vaccine | $54,703,727.18 | $123,576,482.70 | $1.26 | $237,279,024.15 | $3.34 | $89,065.26 | $1,133.21 |
| Paraguay | Rotavirus | $49,254,863.00 | $16,130,801.20 | -$0.67 | $35,225,377.12 | -$0.28 | $540,121.08 | $6,728.87 |
| Paraguay | Rubella | $4,460,094.37 | $37,045,968.68 | $7.31 | $133,246,406.82 | $28.88 | $12,926.59 | $190.26 |
| Paraguay | Typhoid Conjugate Vaccine | $19,733,266.27 | $30,451,951.21 | $0.54 | $68,163,136.52 | $2.45 | $112,022.76 | $3,317.82 |
| Peru | DTP | $46,649,322.58 | $4,444,888,644.67 | $94.28 | $6,774,661,127.34 | $144.23 | $3,675.29 | $47.65 |
| Peru | Haemophilus influenzae type b | $16,103,415.01 | $444,573,757.45 | $26.61 | $1,548,189,679.95 | $95.14 | $5,546.19 | $71.16 |
| Peru | Hepatitis B | $15,565,095.04 | $3,346,569.90 | -$0.78 | $4,109,316,840.75 | $263.01 | $2,021.47 | $64.25 |
| Peru | Hepatitis B Birth Dose | $15,160,283.38 | $22,854,789.28 | $0.51 | $1,029,745,373.87 | $66.92 | $7,851.47 | $264.16 |
| Peru | Human Papillomavirus | $42,226,637.09 | $325,418,200.65 | $6.71 | $19,241,632,315.73 | $454.68 | $1,163.77 | $21.20 |
| Peru | Measles | $55,804,055.11 | $11,203,558,587.35 | $199.77 | $42,277,506,389.45 | $756.61 | $703.33 | $9.31 |
| Peru | Pneumococcal Conjugate Vaccine | $206,201,152.33 | $1,100,239,661.00 | $4.34 | $1,549,915,292.57 | $6.52 | $70,832.31 | $897.29 |
| Peru | Rotavirus | $127,552,321.84 | $84,280,041.93 | -$0.34 | $156,096,223.02 | $0.22 | $435,800.35 | $5,398.11 |
| Peru | Rubella | $15,802,269.79 | $311,680,964.83 | $18.72 | $1,324,011,079.25 | $82.79 | $6,284.56 | $96.15 |
| Peru | Typhoid Conjugate Vaccine | $83,247,880.06 | $327,600,077.16 | $2.94 | $1,132,261,566.12 | $12.60 | $38,053.06 | $1,047.57 |
| Peru | Yellow Fever | $25,347,308.03 | $12,940,102.59 | -$0.49 | $2,860,930,468.84 | $111.87 | $4,701.59 | $105.89 |
| Philippines | Cholera | $81,713,489.09 | $739,272.14 | -$0.99 | $1,465,563.78 | -$0.98 | $11,075,386.38 | $290,897.29 |
| Philippines | DTP | $88,918,526.15 | $20,209,438,770.32 | $226.28 | $22,572,953,250.02 | $252.86 | $752.44 | $10.83 |
| Philippines | Haemophilus influenzae type b | $29,309,649.38 | $1,109,282,536.23 | $36.85 | $2,786,096,923.56 | $94.06 | $1,995.71 | $27.07 |
| Philippines | Hepatitis B | $31,009,016.01 | $39,958,626.89 | $0.29 | $30,149,347,150.55 | $971.28 | $195.72 | $6.25 |
| Philippines | Hepatitis B Birth Dose | $25,799,936.60 | $78,056,726.56 | $2.03 | $3,509,070,899.12 | $135.01 | $1,411.85 | $53.83 |
| Philippines | Human Papillomavirus | $55,419,851.97 | $88,522,597.84 | $0.60 | $3,298,820,364.24 | $58.52 | $3,308.54 | $86.69 |
| Philippines | Japanese Encephalitis | $18,148,762.80 | $357,911,700.93 | $18.72 | $584,340,941.67 | $31.20 | $6,137.07 | $54.55 |
| Philippines | Measles | $153,334,429.77 | $10,129,933,109.37 | $65.06 | $26,198,907,159.30 | $169.86 | $1,115.19 | $15.44 |
| Philippines | Pneumococcal Conjugate Vaccine | $312,611,708.27 | $1,455,768,429.25 | $3.66 | $2,579,889,128.06 | $7.25 | $22,990.38 | $312.26 |
| Philippines | Rotavirus | $67,543,883.73 | $284,633,653.21 | $3.21 | $755,220,665.09 | $10.18 | $17,640.17 | $376.47 |
| Philippines | Rubella | $34,877,374.22 | $671,783,548.57 | $18.26 | $2,466,496,683.13 | $69.72 | $2,678.57 | $32.93 |
| Philippines | Typhoid Conjugate Vaccine | $202,783,528.93 | $1,294,438,904.50 | $5.38 | $2,607,413,213.47 | $11.86 | $15,472.82 | $319.47 |
| Rwanda | Cholera | $127,241,512.27 | $3,548,992.82 | -$0.97 | $5,093,708.27 | -$0.96 | $740,768.70 | $17,989.16 |
| Rwanda | DTP | $20,729,465.16 | $1,221,683,503.47 | $57.93 | $755,660,131.72 | $35.45 | $794.44 | $11.74 |
| Rwanda | Haemophilus influenzae type b | $6,700,597.47 | $256,832,830.46 | $37.33 | $400,900,376.57 | $58.83 | $484.06 | $7.15 |
| Rwanda | Hepatitis B | $6,700,597.47 | $1,111,527.92 | -$0.83 | $630,885,589.93 | $93.15 | $307.60 | $9.53 |
| Rwanda | Hepatitis B Birth Dose | $3,224,511.62 | $7,804,934.63 | $1.42 | $76,141,574.45 | $22.61 | $1,245.62 | $50.52 |
| Rwanda | Human Papillomavirus | $17,131,461.61 | $34,481,519.55 | $1.01 | $509,475,923.02 | $28.74 | $975.78 | $26.83 |
| Rwanda | Measles | $18,389,727.40 | $1,127,181,611.18 | $60.29 | $1,728,153,003.00 | $92.97 | $308.26 | $4.68 |
| Rwanda | Pneumococcal Conjugate Vaccine | $46,474,370.62 | $253,290,281.11 | $4.45 | $276,211,791.07 | $4.94 | $4,872.44 | $68.28 |
| Rwanda | Rotavirus | $22,092,189.12 | $60,837,058.15 | $1.75 | $97,046,668.90 | $3.39 | $6,591.49 | $113.44 |
| Rwanda | Rubella | $6,918,854.89 | $29,743,429.24 | $3.30 | $68,027,661.99 | $8.83 | $2,955.29 | $36.09 |
| Rwanda | Typhoid Conjugate Vaccine | $28,704,942.19 | $84,110,325.43 | $1.93 | $119,815,168.88 | $3.17 | $7,025.69 | $158.56 |
| Rwanda | Yellow Fever | $3,799,369.51 | $95,843.38 | -$0.97 | $27,776,189.93 | $6.31 | $3,997.64 | $113.46 |
| Samoa | DTP | $283,901.84 | $34,839,654.80 | $121.72 | $46,990,541.20 | $164.52 | $1,515.14 | $21.24 |
| Samoa | Haemophilus influenzae type b | $89,784.03 | $2,343,521.33 | $25.10 | $6,005,293.72 | $65.89 | $3,736.85 | $45.33 |
| Samoa | Hepatitis B | $96,367.98 | $112,570.13 | $0.17 | $229,818,974.46 | $2,383.81 | $105.01 | $3.00 |
| Samoa | Hepatitis B Birth Dose | $111,226.53 | $951,795.60 | $7.56 | $39,125,024.59 | $350.76 | $711.99 | $23.23 |
| Samoa | Human Papillomavirus | $368,279.73 | $1,138,194.05 | $2.09 | $59,132,740.85 | $159.56 | $1,529.93 | $45.15 |
| Samoa | Measles | $239,529.06 | $23,059,477.11 | $95.27 | $70,295,136.77 | $292.47 | $854.46 | $11.60 |
| Samoa | Pneumococcal Conjugate Vaccine | $676,852.54 | $13,024,555.72 | $18.24 | $4,955,253.10 | $6.32 | $34,324.25 | $432.17 |
| Samoa | Rotavirus | $298,045.92 | $372,583.41 | $0.25 | $423,654.52 | $0.42 | $175,326.42 | $2,139.88 |
| Samoa | Rubella | $86,263.63 | $561,771.87 | $5.51 | $3,357,691.78 | $37.92 | $6,520.23 | $88.59 |
| Samoa | Typhoid Conjugate Vaccine | $150,835.99 | $162,009.48 | $0.07 | $755,401.32 | $4.01 | $50,304.94 | $1,142.71 |
| Sao Tome e Principe | DTP | $1,624,248.79 | $39,039,555.08 | $23.04 | $41,499,409.12 | $24.55 | $4,860.31 | $70.16 |
| Sao Tome e Principe | Haemophilus influenzae type b | $513,338.81 | $4,014,105.50 | $6.82 | $10,109,616.79 | $18.69 | $6,304.00 | $87.17 |
| Sao Tome e Principe | Hepatitis B | $513,338.81 | $108,988.74 | -$0.79 | $107,470,177.86 | $208.36 | $593.01 | $15.61 |
| Sao Tome e Principe | Hepatitis B Birth Dose | $473,014.84 | $526,596.74 | $0.11 | $13,882,045.44 | $28.35 | $4,209.96 | $170.01 |
| Sao Tome e Principe | Human Papillomavirus | $433,493.07 | $5,180,788.08 | $10.95 | $200,141,721.75 | $460.70 | $267.48 | $12.93 |
| Sao Tome e Principe | Measles | $1,252,233.75 | $84,921,451.79 | $66.82 | $231,673,072.12 | $184.01 | $668.70 | $9.85 |
| Sao Tome e Principe | Pneumococcal Conjugate Vaccine | $2,375,262.07 | $5,586,103.21 | $1.35 | $9,936,182.74 | $3.18 | $29,685.55 | $409.50 |
| Sao Tome e Principe | Rotavirus | $2,324,491.05 | $965,826.29 | -$0.58 | $1,870,979.55 | -$0.20 | $153,597.81 | $2,260.67 |
| Sao Tome e Principe | Rubella | $353,076.78 | $1,187,814.54 | $2.36 | $4,238,070.16 | $11.00 | $10,304.24 | $137.01 |
| Sao Tome e Principe | Typhoid Conjugate Vaccine | $861,837.70 | $13,761,283.57 | $14.97 | $33,026,297.93 | $37.32 | $3,132.15 | $103.34 |
| Senegal | Cholera | $161,738,166.70 | $69,770.35 | -$1.00 | $68,927.38 | -$1.00 | $136,955,731.42 | $7,114,738.55 |
| Senegal | DTP | $26,975,704.92 | $2,595,815,558.33 | $95.23 | $1,899,716,526.28 | $69.42 | $805.04 | $11.75 |
| Senegal | Haemophilus influenzae type b | $8,761,931.67 | $505,638,831.55 | $56.71 | $962,604,194.52 | $108.86 | $516.16 | $7.49 |
| Senegal | Hepatitis B | $8,761,931.67 | $3,546,112.47 | -$0.60 | $3,267,074,990.53 | $371.87 | $152.08 | $4.19 |
| Senegal | Hepatitis B Birth Dose | $7,198,709.80 | $42,277,285.78 | $4.87 | $518,336,761.27 | $71.00 | $787.61 | $28.26 |
| Senegal | Human Papillomavirus | $15,608,694.65 | $113,642,907.89 | $6.28 | $1,946,434,860.40 | $123.70 | $456.78 | $9.22 |
| Senegal | Measles | $20,283,584.45 | $5,896,595,525.48 | $289.71 | $11,228,948,473.92 | $552.60 | $102.46 | $1.49 |
| Senegal | Meningococcal A | $5,870,827.56 | $74,620,554.85 | $11.71 | $124,139,014.65 | $20.15 | $2,708.20 | $41.42 |
| Senegal | Meningococcal C, W, Y, and X | $12,813,727.87 | $20,459,794.10 | $0.60 | $33,809,373.92 | $1.64 | $21,703.41 | $360.26 |
| Senegal | Pneumococcal Conjugate Vaccine | $65,036,812.17 | $458,430,288.45 | $6.05 | $750,952,486.06 | $10.55 | $4,911.04 | $69.68 |
| Senegal | Rotavirus | $27,494,921.70 | $115,188,009.16 | $3.19 | $217,241,849.50 | $6.90 | $7,184.49 | $133.16 |
| Senegal | Rubella | $8,541,170.52 | $30,155,213.22 | $2.53 | $81,102,252.91 | $8.50 | $5,968.30 | $99.48 |
| Senegal | Typhoid Conjugate Vaccine | $42,454,010.29 | $293,256,669.68 | $5.91 | $505,135,571.96 | $10.90 | $4,934.70 | $130.38 |
| Senegal | Yellow Fever | $52,383,244.27 | $18,217,605.83 | -$0.65 | $3,072,819,467.60 | $57.66 | $967.78 | $24.08 |
| Serbia | DTP | $9,503,100.18 | $186,369,237.35 | $18.61 | $408,608,553.69 | $42.00 | $23,161.04 | $303.55 |
| Serbia | Haemophilus influenzae type b | $3,072,819.38 | $13,059,355.09 | $3.25 | $55,017,263.83 | $16.90 | $55,572.51 | $617.06 |
| Serbia | Hepatitis B | $3,163,963.38 | $1,137,740.39 | -$0.64 | $1,713,093,217.65 | $540.44 | $1,840.44 | $58.37 |
| Serbia | Hepatitis B Birth Dose | $3,339,836.32 | $15,871,889.26 | $3.75 | $629,488,042.33 | $187.48 | $5,282.99 | $189.82 |
| Serbia | Human Papillomavirus | $3,754,724.05 | $85,751,918.38 | $21.84 | $11,121,625,686.24 | $2,961.04 | $322.63 | $4.55 |
| Serbia | Measles | $8,061,489.26 | $532,267,926.65 | $65.03 | $2,467,241,167.36 | $305.05 | $3,262.21 | $41.22 |
| Serbia | Pneumococcal Conjugate Vaccine | $16,891,639.87 | $100,905,702.13 | $4.97 | $47,015,501.99 | $1.78 | $357,878.92 | $3,989.20 |
| Serbia | Rotavirus | $6,183,384.98 | $3,842,333.12 | -$0.38 | $1,799,031.51 | -$0.71 | $3,569,838.09 | $17,389.99 |
| Serbia | Rubella | $2,249,938.43 | $28,244,843.00 | $11.55 | $166,496,173.88 | $73.00 | $13,702.44 | $217.24 |
| Sierra Leone | Cholera | $51,667,275.92 | $12,425,973.00 | -$0.76 | $25,339,423.69 | -$0.51 | $40,633.62 | $2,382.65 |
| Sierra Leone | DTP | $7,876,302.24 | $268,573,379.49 | $33.10 | $233,605,043.78 | $28.66 | $675.77 | $11.01 |
| Sierra Leone | Haemophilus influenzae type b | $2,543,439.28 | $96,387,605.40 | $36.90 | $222,635,663.04 | $86.53 | $228.93 | $4.02 |
| Sierra Leone | Hepatitis B | $2,543,439.28 | $1,031,331.73 | -$0.59 | $663,553,169.97 | $259.89 | $76.81 | $2.40 |
| Sierra Leone | Hepatitis B Birth Dose | $1,333,983.43 | $4,545,574.36 | $2.41 | $56,089,764.01 | $41.05 | $463.49 | $22.66 |
| Sierra Leone | Human Papillomavirus | $6,076,430.85 | $13,627,157.76 | $1.24 | $230,500,459.59 | $36.93 | $533.57 | $12.71 |
| Sierra Leone | Measles | $7,677,226.75 | $779,527,684.07 | $100.54 | $1,826,663,526.63 | $236.93 | $84.21 | $1.40 |
| Sierra Leone | Pneumococcal Conjugate Vaccine | $23,217,161.79 | $99,102,779.12 | $3.27 | $195,610,193.43 | $7.43 | $2,379.90 | $40.99 |
| Sierra Leone | Rotavirus | $8,361,812.10 | $30,301,212.64 | $2.62 | $71,263,450.29 | $7.52 | $2,349.55 | $46.88 |
| Sierra Leone | Rubella | $3,267,113.72 | $7,734,449.78 | $1.37 | $25,588,371.80 | $6.83 | $2,558.50 | $31.78 |
| Sierra Leone | Typhoid Conjugate Vaccine | $17,333,349.60 | $91,797,818.03 | $4.30 | $191,440,445.30 | $10.04 | $1,795.30 | $46.63 |
| Sierra Leone | Yellow Fever | $4,727,487.72 | $2,109,895.84 | -$0.55 | $333,024,223.06 | $69.44 | $284.37 | $7.30 |
| Solomon Islands | DTP | $2,460,580.20 | $81,052,382.33 | $31.94 | $54,662,179.47 | $21.22 | $3,192.44 | $45.56 |
| Solomon Islands | Haemophilus influenzae type b | $784,971.52 | $11,967,696.47 | $14.25 | $19,788,083.74 | $24.21 | $2,810.03 | $37.64 |
| Solomon Islands | Hepatitis B | $784,971.52 | $444,590.48 | -$0.43 | $257,823,453.56 | $327.45 | $215.67 | $6.72 |
| Solomon Islands | Hepatitis B Birth Dose | $631,895.12 | $2,635,056.35 | $3.17 | $32,929,117.16 | $51.11 | $1,362.18 | $51.04 |
| Solomon Islands | Human Papillomavirus | $718,927.44 | $2,291,992.57 | $2.19 | $37,810,424.08 | $51.59 | $1,333.57 | $44.40 |
| Solomon Islands | Measles | $1,625,237.62 | $125,028,320.39 | $75.93 | $204,178,429.98 | $124.63 | $562.04 | $8.01 |
| Solomon Islands | Pneumococcal Conjugate Vaccine | $4,008,661.02 | $15,005,493.02 | $2.74 | $18,299,885.82 | $3.57 | $15,511.20 | $207.05 |
| Solomon Islands | Rotavirus | $2,519,970.42 | $2,257,048.52 | -$0.10 | $2,543,454.96 | $0.01 | $69,989.82 | $1,137.77 |
| Solomon Islands | Rubella | $547,899.81 | $2,432,461.63 | $3.44 | $5,111,487.22 | $8.33 | $7,313.26 | $99.14 |
| Solomon Islands | Typhoid Conjugate Vaccine | $1,599,818.14 | $31,391,745.58 | $18.62 | $43,270,246.95 | $26.05 | $2,600.06 | $95.70 |
| Somalia | Cholera | $23,203,456.19 | $20,824,680.95 | -$0.10 | $29,626,955.77 | $0.28 | $12,028.23 | $392.53 |
| Somalia | DTP | $11,234,341.84 | $239,870,059.79 | $20.35 | $166,272,911.99 | $13.80 | $1,124.65 | $19.42 |
| Somalia | Haemophilus influenzae type b | $4,484,859.05 | $275,006,540.29 | $60.32 | $535,947,699.25 | $118.50 | $141.13 | $2.34 |
| Somalia | Hepatitis B | $4,484,859.05 | $5,870,524.24 | $0.31 | $670,808,414.39 | $148.57 | $112.76 | $3.93 |
| Somalia | Hepatitis B Birth Dose | $52,364.41 | $178,550.77 | $2.41 | $2,088,218.52 | $38.88 | $378.59 | $19.26 |
| Somalia | Measles | $42,144,496.98 | $3,485,435,165.22 | $81.70 | $6,660,201,447.82 | $157.03 | $104.56 | $1.72 |
| Somalia | Pneumococcal Conjugate Vaccine | $28,406,347.59 | $162,911,241.63 | $4.74 | $272,481,919.28 | $8.59 | $1,659.75 | $26.98 |
| Somalia | Rotavirus | $8,975,066.08 | $35,701,978.29 | $2.98 | $68,981,042.11 | $6.69 | $2,071.56 | $40.73 |
| Somalia | Rubella | $3,585,966.97 | $17,779,513.88 | $3.96 | $46,697,568.49 | $12.02 | $1,196.56 | $13.61 |
| Somalia | Yellow Fever | $8,164,672.38 | $3,102,124.00 | -$0.62 | $157,240,576.69 | $18.26 | $820.31 | $24.05 |
| South Africa | Cholera | $415,393,628.29 | $311,521.54 | -$1.00 | $376,355.11 | -$1.00 | $365,597,487.25 | $19,856,723.30 |
| South Africa | DTP | $66,364,769.96 | $32,693,238,637.72 | $491.63 | $33,376,212,220.51 | $501.92 | $683.41 | $10.40 |
| South Africa | Haemophilus influenzae type b | $21,018,606.78 | $2,947,258,126.85 | $139.22 | $7,537,037,005.72 | $357.59 | $959.57 | $15.35 |
| South Africa | Hepatitis B | $21,744,170.12 | $47,669,674.19 | $1.19 | $22,609,992,544.70 | $1,038.82 | $330.26 | $13.07 |
| South Africa | Hepatitis B Birth Dose | $7,733,725.46 | $104,671,424.92 | $12.53 | $1,672,944,666.57 | $215.32 | $1,486.63 | $59.97 |
| South Africa | Human Papillomavirus | $50,877,869.28 | $643,651,939.55 | $11.65 | $14,306,157,543.74 | $280.19 | $1,224.69 | $32.03 |
| South Africa | Measles | $106,215,898.70 | $16,634,508,453.32 | $155.61 | $41,310,651,612.96 | $387.93 | $883.04 | $13.97 |
| South Africa | Pneumococcal Conjugate Vaccine | $166,430,729.34 | $4,207,264,758.29 | $24.28 | $7,453,138,797.04 | $43.78 | $7,688.49 | $116.80 |
| South Africa | Rotavirus | $77,456,807.30 | $710,675,243.76 | $8.18 | $1,756,206,345.84 | $21.67 | $15,173.01 | $254.19 |
| South Africa | Rubella | $11,138,929.10 | $366,560,686.45 | $31.91 | $1,255,602,620.74 | $111.72 | $2,885.38 | $42.94 |
| South Africa | Typhoid Conjugate Vaccine | $89,079,395.33 | $881,929,903.45 | $8.90 | $2,173,184,380.43 | $23.40 | $13,493.82 | $341.81 |
| Sri Lanka | DTP | $90,305,121.62 | $635,638,147.12 | $6.04 | $716,602,127.88 | $6.94 | $23,168.84 | $300.00 |
| Sri Lanka | Haemophilus influenzae type b | $31,491,339.52 | $64,481,090.94 | $1.05 | $116,333,261.47 | $2.69 | $49,763.06 | $586.94 |
| Sri Lanka | Hepatitis B | $31,491,339.52 | $5,602,673.67 | -$0.82 | $7,254,678,082.32 | $229.37 | $797.98 | $20.56 |
| Sri Lanka | Hepatitis B Birth Dose | $8,405,159.79 | $8,955,379.83 | $0.07 | $166,130,939.50 | $18.77 | $9,098.21 | $261.78 |
| Sri Lanka | Human Papillomavirus | $28,283,535.89 | $9,799,032.20 | -$0.65 | $605,754,726.29 | $20.42 | $8,653.22 | $184.24 |
| Sri Lanka | Japanese Encephalitis | $54,163,864.86 | $130,425,985.69 | $1.41 | $196,815,072.91 | $2.63 | $50,600.86 | $422.88 |
| Sri Lanka | Measles | $76,120,062.08 | $1,059,740,191.84 | $12.92 | $2,437,901,922.01 | $31.03 | $5,740.74 | $76.72 |
| Sri Lanka | Pneumococcal Conjugate Vaccine | $67,884,378.60 | $90,597,864.04 | $0.33 | $62,678,163.34 | -$0.08 | $195,538.60 | $2,328.62 |
| Sri Lanka | Rotavirus | $85,275,038.19 | $16,538,954.41 | -$0.81 | $5,294,320.22 | -$0.94 | $2,907,974.77 | $23,465.50 |
| Sri Lanka | Rubella | $21,906,415.02 | $40,047,074.46 | $0.83 | $119,659,970.32 | $4.46 | $33,622.53 | $457.82 |
| Sri Lanka | Typhoid Conjugate Vaccine | $39,259,670.97 | $77,258,219.24 | $0.97 | $107,908,163.32 | $1.75 | $65,795.08 | $1,422.01 |
| St Lucia | DTP | $593,813.73 | $19,308,358.59 | $31.52 | $45,195,490.04 | $75.11 | $15,737.29 | $217.58 |
| St Lucia | Hepatitis B | $201,943.38 | $5,045.49 | -$0.98 | $3,616,570.05 | $16.91 | $66,931.12 | $1,275.01 |
| St Lucia | Hepatitis B Birth Dose | $206,982.32 | $1,919.73 | -$0.99 | $2,648,068.54 | $11.79 | $93,371.30 | $1,129.27 |
| St Lucia | Human Papillomavirus | $321,569.98 | $1,656,290.92 | $4.15 | $130,949,481.29 | $406.22 | $2,954.42 | $84.13 |
| St Lucia | Measles | $530,429.30 | $17,663,933.91 | $32.30 | $81,418,407.36 | $152.50 | $7,810.55 | $87.46 |
| St Lucia | Rubella | $149,599.96 | $1,018,374.42 | $5.81 | $6,261,741.46 | $40.86 | $28,919.66 | $349.20 |
| St Vincent & the Grenadines | DTP | $476,228.22 | $11,587,958.36 | $23.33 | $25,605,680.35 | $52.77 | $15,969.05 | $225.81 |
| St Vincent & the Grenadines | Hepatitis B | $170,103.21 | $4,408.00 | -$0.97 | $1,757,670.60 | $9.33 | $82,969.53 | $1,047.89 |
| St Vincent & the Grenadines | Hepatitis B Birth Dose | $162,221.79 | $862.67 | -$0.99 | $1,232,649.18 | $6.60 | $112,746.37 | $2,609.49 |
| St Vincent & the Grenadines | Human Papillomavirus | $151,841.43 | $744,855.69 | $3.91 | $55,441,558.82 | $364.13 | $2,445.76 | $41.78 |
| St Vincent & the Grenadines | Measles | $765,934.00 | $19,302,239.93 | $24.20 | $88,124,806.48 | $114.06 | $7,449.50 | $94.67 |
| St Vincent & the Grenadines | Rubella | $116,201.10 | $125,252.04 | $0.08 | $1,323,080.21 | $10.39 | $75,281.37 | $988.10 |
| Sudan: North | DTP | $39,762,348.20 | $3,508,950,842.67 | $87.25 | $1,339,159,745.63 | $32.68 | $617.87 | $9.36 |
| Sudan: North | Haemophilus influenzae type b | $11,718,557.12 | $1,010,403,361.97 | $85.22 | $1,037,558,530.59 | $87.54 | $234.46 | $3.48 |
| Sudan: North | Hepatitis B | $11,718,557.12 | $5,880,976.56 | -$0.50 | $1,801,737,252.12 | $152.75 | $135.02 | $4.33 |
| Sudan: North | Hepatitis B Birth Dose | $6,905,030.77 | $47,538,325.67 | $5.88 | $311,873,423.36 | $44.17 | $388.00 | $18.53 |
| Sudan: North | Measles | $59,702,991.93 | $5,787,560,985.87 | $95.94 | $5,636,944,206.99 | $93.42 | $218.22 | $3.28 |
| Sudan: North | Meningococcal A | $21,786,456.45 | $102,061,891.62 | $3.68 | $89,449,437.70 | $3.11 | $5,056.07 | $83.57 |
| Sudan: North | Pneumococcal Conjugate Vaccine | $109,047,750.81 | $1,098,893,050.66 | $9.08 | $1,000,536,523.35 | $8.18 | $2,263.25 | $33.31 |
| Sudan: North | Rotavirus | $39,133,969.60 | $242,997,460.70 | $5.21 | $237,494,892.69 | $5.07 | $3,365.64 | $56.84 |
| Sudan: North | Rubella | $12,761,955.17 | $391,958,163.86 | $29.71 | $470,514,941.64 | $35.87 | $483.76 | $5.68 |
| Sudan: North | Typhoid Conjugate Vaccine | $94,065,846.87 | $261,559,872.05 | $1.78 | $201,412,975.61 | $1.14 | $8,323.71 | $205.34 |
| Sudan: North | Yellow Fever | $21,739,759.91 | $17,337,427.75 | -$0.20 | $1,920,659,412.93 | $87.35 | $222.42 | $6.70 |
| Sudan: South | Cholera | $17,708,769.84 | $8,407,927.79 | -$0.53 | $4,533,944.51 | -$0.74 | $48,527.46 | $1,697.37 |
| Sudan: South | DTP | $41,212,345.58 | $1,191,332,932.96 | $27.91 | $304,619,350.09 | $6.39 | $1,866.06 | $32.58 |
| Sudan: South | Haemophilus influenzae type b | $13,327,538.43 | $269,339,941.70 | $19.21 | $191,175,928.06 | $13.34 | $959.23 | $15.59 |
| Sudan: South | Hepatitis B | $13,327,538.43 | $6,279,971.19 | -$0.53 | $291,950,918.08 | $20.91 | $628.13 | $21.79 |
| Sudan: South | Hepatitis B Birth Dose | $66,430.16 | $59,057.03 | -$0.11 | $274,526.25 | $3.13 | $2,747.77 | $149.31 |
| Sudan: South | Measles | $60,585,312.04 | $3,241,339,068.31 | $52.50 | $2,120,849,577.23 | $34.01 | $382.89 | $5.58 |
| Sudan: South | Pneumococcal Conjugate Vaccine | $56,054,428.56 | $176,039,378.59 | $2.14 | $96,196,698.14 | $0.72 | $7,095.41 | $114.51 |
| Sudan: South | Rotavirus | $26,709,026.41 | $81,459,076.92 | $2.05 | $51,753,489.66 | $0.94 | $6,284.14 | $133.33 |
| Sudan: South | Rubella | $5,183,392.60 | $29,223,541.20 | $4.64 | $25,306,251.21 | $3.88 | $2,443.41 | $28.85 |
| Sudan: South | Yellow Fever | $26,564,583.23 | $6,647,471.29 | -$0.75 | $171,623,312.75 | $5.46 | $1,800.17 | $52.62 |
| Syria | DTP | $12,856,543.43 | $126,862,499.85 | $8.87 | $60,320,207.86 | $3.69 | $2,794.63 | $38.48 |
| Syria | Haemophilus influenzae type b | $5,064,536.61 | $17,663,594.27 | $2.49 | $14,764,532.57 | $1.92 | $4,531.32 | $59.36 |
| Syria | Hepatitis B | $5,052,907.84 | $3,738,192.46 | -$0.26 | $453,948,582.62 | $88.84 | $146.94 | $4.17 |
| Syria | Hepatitis B Birth Dose | $4,211,189.63 | $1,769,699.74 | -$0.58 | $18,560,681.37 | $3.41 | $2,797.28 | $110.44 |
| Syria | Measles | $19,628,790.71 | $619,261,274.20 | $30.55 | $692,508,043.64 | $34.28 | $376.71 | $5.23 |
| Syria | Pneumococcal Conjugate Vaccine | $18,508,116.08 | $153,331,481.53 | $7.28 | $3,666,027.98 | -$0.80 | $60,648.99 | $751.00 |
| Syria | Rotavirus | $7,639,843.39 | $3,324,285.89 | -$0.56 | $2,262,133.54 | -$0.70 | $40,933.41 | $489.57 |
| Syria | Rubella | $5,971,540.43 | $9,174,311.92 | $0.54 | $14,873,612.71 | $1.49 | $5,323.65 | $66.61 |
| Tajikistan | DTP | $8,187,016.36 | $370,440,660.02 | $44.25 | $229,579,318.25 | $27.04 | $1,137.48 | $15.97 |
| Tajikistan | Haemophilus influenzae type b | $2,656,687.75 | $123,369,444.95 | $45.44 | $199,547,869.86 | $74.11 | $424.73 | $5.81 |
| Tajikistan | Hepatitis B | $2,656,687.75 | $1,293,998.68 | -$0.51 | $418,292,701.27 | $156.45 | $202.62 | $5.52 |
| Tajikistan | Hepatitis B Birth Dose | $2,684,513.47 | $6,436,150.50 | $1.40 | $70,259,055.23 | $25.17 | $1,218.95 | $45.78 |
| Tajikistan | Human Papillomavirus | $14,109,619.72 | $54,334,556.78 | $2.85 | $994,550,986.69 | $69.49 | $464.22 | $6.79 |
| Tajikistan | Measles | $5,810,892.71 | $347,907,474.69 | $58.87 | $482,933,385.37 | $82.11 | $383.87 | $5.47 |
| Tajikistan | Pneumococcal Conjugate Vaccine | $16,174,416.56 | $118,692,041.50 | $6.34 | $112,753,065.97 | $5.97 | $4,616.16 | $62.13 |
| Tajikistan | Rotavirus | $9,102,201.04 | $34,313,896.82 | $2.77 | $52,688,598.85 | $4.79 | $5,511.47 | $88.01 |
| Tajikistan | Rubella | $3,557,259.01 | $19,020,807.25 | $4.35 | $35,554,590.05 | $8.99 | $3,191.84 | $39.05 |
| Tanzania | Cholera | $138,374,677.19 | $37,441,925.39 | -$0.73 | $47,666,991.08 | -$0.66 | $95,140.40 | $2,551.98 |
| Tanzania | DTP | $224,602,701.28 | $8,601,210,499.59 | $37.30 | $4,860,571,926.04 | $20.64 | $1,520.08 | $22.76 |
| Tanzania | Haemophilus influenzae type b | $72,150,614.22 | $1,140,431,852.15 | $14.81 | $1,547,116,988.09 | $20.44 | $1,534.03 | $22.57 |
| Tanzania | Hepatitis B | $72,150,614.22 | $8,363,979.10 | -$0.88 | $3,432,561,808.02 | $46.57 | $691.42 | $21.95 |
| Tanzania | Hepatitis B Birth Dose | $22,338,419.19 | $29,342,011.97 | $0.31 | $253,010,421.95 | $10.33 | $2,839.64 | $106.92 |
| Tanzania | Human Papillomavirus | $116,117,137.57 | $1,220,993,529.73 | $9.52 | $16,636,866,374.51 | $142.28 | $230.32 | $5.73 |
| Tanzania | Measles | $183,308,915.97 | $7,852,162,769.05 | $41.84 | $11,012,709,931.08 | $59.08 | $547.35 | $8.31 |
| Tanzania | Pneumococcal Conjugate Vaccine | $396,866,944.63 | $1,354,832,524.38 | $2.41 | $1,409,329,743.67 | $2.55 | $9,264.28 | $135.01 |
| Tanzania | Rotavirus | $221,904,541.14 | $184,663,092.02 | -$0.17 | $244,324,733.34 | $0.10 | $29,876.45 | $483.40 |
| Tanzania | Rubella | $64,604,599.70 | $236,747,655.28 | $2.66 | $465,311,145.88 | $6.20 | $4,559.99 | $58.13 |
| Tanzania | Typhoid Conjugate Vaccine | $221,237,266.42 | $1,107,347,395.64 | $4.01 | $1,443,415,454.96 | $5.52 | $5,014.86 | $112.18 |
| Tanzania | Yellow Fever | $67,565,301.05 | $2,629,654.83 | -$0.96 | $667,554,985.80 | $8.88 | $3,274.30 | $90.99 |
| Thailand | Cholera | $48,224,141.79 | $287,468.81 | -$0.99 | $809,034.33 | -$0.98 | $28,414,020.40 | $1,727,790.13 |
| Thailand | DTP | $70,506,882.31 | $3,094,670,490.43 | $42.89 | $4,387,087,488.66 | $61.22 | $7,608.80 | $99.83 |
| Thailand | Haemophilus influenzae type b | $22,229,997.94 | $220,116,606.13 | $8.90 | $395,150,260.66 | $16.78 | $26,632.69 | $294.22 |
| Thailand | Hepatitis B | $23,024,615.77 | $20,166,697.91 | -$0.12 | $19,383,696,830.89 | $840.87 | $562.35 | $17.04 |
| Thailand | Hepatitis B Birth Dose | $23,040,067.73 | $173,480,131.20 | $6.53 | $4,128,464,958.06 | $178.19 | $2,641.95 | $78.82 |
| Thailand | Human Papillomavirus | $42,036,951.46 | $236,002,869.27 | $4.61 | $10,620,681,332.69 | $251.65 | $1,882.29 | $42.46 |
| Thailand | Japanese Encephalitis | $32,791,244.26 | $615,751,231.46 | $17.78 | $1,225,611,260.76 | $36.38 | $12,664.92 | $117.36 |
| Thailand | Measles | $95,903,269.30 | $5,634,049,764.36 | $57.75 | $18,094,517,623.97 | $187.67 | $2,509.29 | $32.60 |
| Thailand | Pneumococcal Conjugate Vaccine | $73,387,890.29 | $595,938,312.09 | $7.12 | $250,434,683.17 | $2.41 | $138,499.76 | $1,563.99 |
| Thailand | Rotavirus | $117,066,459.99 | $119,659,935.77 | $0.02 | $172,653,584.26 | $0.47 | $320,955.04 | $3,947.14 |
| Thailand | Rubella | $15,029,529.06 | $177,355,228.67 | $10.80 | $746,033,176.92 | $48.64 | $9,532.62 | $141.30 |
| Thailand | Typhoid Conjugate Vaccine | $75,737,694.31 | $237,700,939.21 | $2.14 | $597,592,108.39 | $6.89 | $60,242.43 | $1,114.63 |
| Timor-Leste | DTP | $4,529,213.52 | $204,446,258.84 | $44.14 | $87,408,741.07 | $18.30 | $2,554.15 | $37.87 |
| Timor-Leste | Haemophilus influenzae type b | $1,428,924.29 | $43,765,574.41 | $29.63 | $47,810,240.20 | $32.46 | $1,490.30 | $20.71 |
| Timor-Leste | Hepatitis B | $1,396,696.29 | $297,413.96 | -$0.79 | $162,471,951.19 | $115.33 | $428.65 | $11.85 |
| Timor-Leste | Hepatitis B Birth Dose | $1,258,096.72 | $2,634,835.84 | $1.09 | $18,614,479.25 | $13.80 | $3,383.02 | $124.74 |
| Timor-Leste | Human Papillomavirus | $1,350,684.46 | $3,724,383.82 | $1.76 | $29,863,742.57 | $21.11 | $1,789.50 | $58.68 |
| Timor-Leste | Japanese Encephalitis | $1,897,156.96 | $4,571,014.05 | $1.41 | $2,049,380.76 | $0.08 | $36,558.70 | $292.78 |
| Timor-Leste | Measles | $3,291,229.14 | $183,610,317.87 | $54.79 | $187,938,255.03 | $56.10 | $857.37 | $12.41 |
| Timor-Leste | Pneumococcal Conjugate Vaccine | $6,069,583.00 | $27,395,565.81 | $3.51 | $19,908,368.42 | $2.28 | $12,205.99 | $168.12 |
| Timor-Leste | Rotavirus | $6,690,714.20 | $6,299,928.68 | -$0.06 | $6,054,634.67 | -$0.10 | $55,099.09 | $912.36 |
| Timor-Leste | Rubella | $1,064,372.33 | $1,924,577.83 | $0.81 | $3,339,540.97 | $2.14 | $15,866.79 | $315.42 |
| Togo | Cholera | $6,592,842.93 | $74,450.97 | -$0.99 | $100,563.80 | -$0.98 | $1,761,873.13 | $70,341.27 |
| Togo | DTP | $10,222,578.19 | $682,814,475.84 | $65.79 | $405,455,659.07 | $38.66 | $675.71 | $10.83 |
| Togo | Haemophilus influenzae type b | $3,378,130.08 | $102,308,821.27 | $29.29 | $160,055,191.42 | $46.38 | $565.96 | $8.91 |
| Togo | Hepatitis B | $3,378,130.08 | $824,991.40 | -$0.76 | $859,561,107.69 | $253.45 | $105.38 | $3.13 |
| Togo | Hepatitis B Birth Dose | $796,844.98 | $4,144,101.33 | $4.20 | $38,888,156.85 | $47.80 | $528.50 | $24.74 |
| Togo | Human Papillomavirus | $5,026,661.12 | $10,991,340.09 | $1.19 | $174,285,197.94 | $33.67 | $775.32 | $24.00 |
| Togo | Measles | $13,627,983.19 | $1,439,537,556.89 | $104.63 | $2,231,493,168.55 | $162.74 | $163.83 | $2.65 |
| Togo | Meningococcal A | $11,375,043.24 | $39,104,229.80 | $2.44 | $69,521,618.85 | $5.11 | $4,416.05 | $68.12 |
| Togo | Meningococcal C, W, Y, and X | $19,956,670.38 | $13,170,950.83 | -$0.34 | $21,826,136.72 | $0.09 | $24,492.39 | $382.16 |
| Togo | Pneumococcal Conjugate Vaccine | $26,609,195.17 | $111,823,896.15 | $3.20 | $150,854,116.40 | $4.67 | $4,731.13 | $73.53 |
| Togo | Rotavirus | $11,066,290.90 | $52,219,065.23 | $3.72 | $84,747,487.99 | $6.66 | $3,503.36 | $66.15 |
| Togo | Rubella | $3,814,308.61 | $24,843,923.57 | $5.51 | $60,478,795.92 | $14.86 | $1,696.10 | $24.88 |
| Togo | Typhoid Conjugate Vaccine | $19,124,252.72 | $99,121,539.58 | $4.18 | $142,950,710.72 | $6.47 | $3,578.39 | $92.09 |
| Togo | Yellow Fever | $5,948,929.11 | $1,248,781.34 | -$0.79 | $360,198,743.89 | $59.55 | $442.82 | $11.35 |
| Tonga | DTP | $573,689.47 | $22,510,514.21 | $38.24 | $29,676,269.78 | $50.73 | $5,315.63 | $73.28 |
| Tonga | Haemophilus influenzae type b | $191,229.82 | $1,474,387.66 | $6.71 | $3,870,957.93 | $19.24 | $13,589.64 | $162.20 |
| Tonga | Hepatitis B | $191,229.82 | $90,576.36 | -$0.53 | $129,140,071.21 | $674.31 | $407.35 | $11.45 |
| Tonga | Hepatitis B Birth Dose | $191,229.82 | $536,980.40 | $1.81 | $19,772,026.16 | $102.39 | $2,660.57 | $77.69 |
| Tonga | Human Papillomavirus | $188,203.84 | $3,108,289.60 | $15.52 | $133,917,719.16 | $710.56 | $385.30 | $6.23 |
| Tonga | Measles | $467,664.46 | $11,115,297.67 | $22.77 | $30,560,150.49 | $64.35 | $4,209.70 | $55.93 |
| Tonga | Pneumococcal Conjugate Vaccine | $944,433.92 | $7,923,082.69 | $7.39 | $3,730,313.70 | $2.95 | $69,543.14 | $883.71 |
| Tonga | Rotavirus | $531,325.51 | $174,439.99 | -$0.67 | $217,969.77 | -$0.59 | $666,939.99 | $8,376.32 |
| Tonga | Rubella | $141,848.06 | $141,531.90 | $0.00 | $1,604,137.83 | $10.31 | $24,324.95 | $387.01 |
| Tunisia | DTP | $22,966,188.56 | $247,607,346.53 | $9.78 | $261,654,533.13 | $10.39 | $16,871.82 | $221.45 |
| Tunisia | Haemophilus influenzae type b | $7,538,018.95 | $45,619,446.89 | $5.05 | $80,726,946.00 | $9.71 | $17,959.86 | $220.95 |
| Tunisia | Hepatitis B | $7,655,396.19 | $2,283,305.61 | -$0.70 | $857,952,698.23 | $111.07 | $1,715.30 | $45.50 |
| Tunisia | Hepatitis B Birth Dose | $6,166,082.02 | $3,858,456.80 | -$0.37 | $79,594,268.92 | $11.91 | $14,838.20 | $513.62 |
| Tunisia | Human Papillomavirus | $7,151,955.62 | $21,035,510.39 | $1.94 | $482,523,818.48 | $66.47 | $2,738.66 | $45.72 |
| Tunisia | Measles | $18,333,136.14 | $1,479,227,947.22 | $79.69 | $3,813,900,918.14 | $207.03 | $924.20 | $12.20 |
| Tunisia | Pneumococcal Conjugate Vaccine | $44,772,856.35 | $153,213,816.67 | $2.42 | $61,876,814.71 | $0.38 | $139,324.60 | $1,694.21 |
| Tunisia | Rotavirus | $15,023,659.31 | $7,203,583.39 | -$0.52 | $4,492,880.27 | -$0.70 | $618,136.07 | $6,376.83 |
| Tunisia | Rubella | $5,717,045.42 | $6,645,906.12 | $0.16 | $25,123,997.81 | $3.39 | $42,389.15 | $738.72 |
| Turkmenistan | DTP | $21,896,156.63 | $1,607,101,750.95 | $72.40 | $4,534,635,955.16 | $206.10 | $4,894.23 | $70.30 |
| Turkmenistan | Haemophilus influenzae type b | $7,026,975.75 | $356,458,671.62 | $49.73 | $2,662,887,692.77 | $377.95 | $2,673.90 | $38.00 |
| Turkmenistan | Hepatitis B | $7,306,288.34 | $5,254,784.15 | -$0.28 | $10,966,078,891.65 | $1,499.91 | $675.28 | $17.08 |
| Turkmenistan | Hepatitis B Birth Dose | $7,381,203.44 | $36,781,523.62 | $3.98 | $1,816,059,365.09 | $245.04 | $4,119.19 | $158.88 |
| Turkmenistan | Human Papillomavirus | $20,953,366.54 | $25,823,521.42 | $0.23 | $4,142,542,426.96 | $196.70 | $5,132.94 | $143.97 |
| Turkmenistan | Measles | $17,876,511.25 | $1,908,239,230.77 | $105.75 | $12,891,586,666.98 | $720.15 | $1,405.46 | $20.28 |
| Turkmenistan | Pneumococcal Conjugate Vaccine | $44,450,343.10 | $803,438,354.00 | $17.07 | $2,142,183,118.60 | $47.19 | $20,999.78 | $296.47 |
| Turkmenistan | Rotavirus | $23,301,105.11 | $41,947,132.64 | $0.80 | $217,523,678.00 | $8.34 | $108,518.11 | $1,535.46 |
| Turkmenistan | Rubella | $5,256,186.68 | $77,476,357.84 | $13.74 | $515,289,315.52 | $97.03 | $10,339.43 | $147.54 |
| Tuvalu | DTP | $108,240.84 | $0.00 | -$1.00 | $0.00 | -$1.00 | . | . |
| Tuvalu | Haemophilus influenzae type b | $36,971.65 | $178,469.22 | $3.83 | $375,467.03 | $9.16 | $42,880.34 | $469.27 |
| Tuvalu | Hepatitis B | $36,344.36 | $4,867.19 | -$0.87 | $2,483,743.49 | $67.34 | $6,368.90 | $46.56 |
| Tuvalu | Hepatitis B Birth Dose | $39,134.95 | $2,095.56 | -$0.95 | $978,194.49 | $24.00 | $17,417.33 | $295.16 |
| Tuvalu | Human Papillomavirus | $31,454.64 | $76,227.36 | $1.42 | $5,077,722.76 | $160.43 | $2,730.58 | $92.16 |
| Tuvalu | Measles | $91,075.95 | $2,710,541.87 | $28.76 | $12,529,577.02 | $136.57 | $3,163.24 | $47.99 |
| Tuvalu | Pneumococcal Conjugate Vaccine | $154,758.75 | $1,289,505.11 | $7.33 | $299,819.20 | $0.94 | $227,227.16 | $2,890.87 |
| Tuvalu | Rotavirus | $119,275.53 | $17,086.89 | -$0.86 | $57,137.26 | -$0.52 | $912,442.03 | $12,457.64 |
| Tuvalu | Rubella | $25,158.91 | $31,243.25 | $0.24 | $207,591.93 | $7.25 | $54,070.01 | $470.92 |
| Uganda | Cholera | $8,862,601.36 | $1,752,336.40 | -$0.80 | $2,745,186.20 | -$0.69 | $98,425.92 | $2,571.98 |
| Uganda | DTP | $202,632,844.72 | $4,536,562,756.56 | $21.39 | $2,930,461,010.58 | $13.46 | $2,101.33 | $30.91 |
| Uganda | Haemophilus influenzae type b | $65,584,633.06 | $715,895,845.94 | $9.92 | $1,127,607,442.57 | $16.19 | $1,767.54 | $27.54 |
| Uganda | Hepatitis B | $65,584,633.06 | $5,792,461.64 | -$0.91 | $2,717,435,794.81 | $40.43 | $733.45 | $27.72 |
| Uganda | Hepatitis B Birth Dose | $29,217,733.19 | $30,877,527.84 | $0.06 | $306,444,926.63 | $9.49 | $2,886.05 | $133.41 |
| Uganda | Human Papillomavirus | $64,571,149.90 | $264,951,084.05 | $3.10 | $3,663,391,387.26 | $55.73 | $535.18 | $19.70 |
| Uganda | Measles | $161,226,905.14 | $4,349,124,409.04 | $25.98 | $6,855,188,619.22 | $41.52 | $714.73 | $11.52 |
| Uganda | Pneumococcal Conjugate Vaccine | $353,244,363.16 | $810,877,749.99 | $1.30 | $929,820,442.17 | $1.63 | $11,546.28 | $171.49 |
| Uganda | Rotavirus | $197,770,414.43 | $166,444,827.44 | -$0.16 | $255,948,513.53 | $0.29 | $23,483.31 | $432.63 |
| Uganda | Rubella | $55,356,203.64 | $86,301,196.88 | $0.56 | $216,038,949.76 | $2.90 | $7,789.05 | $112.60 |
| Uganda | Typhoid Conjugate Vaccine | $235,209,066.57 | $490,329,384.40 | $1.08 | $730,718,458.41 | $2.11 | $9,744.01 | $227.67 |
| Uganda | Yellow Fever | $138,714,445.00 | $5,707,505.56 | -$0.96 | $1,165,740,518.95 | $7.40 | $3,609.54 | $103.21 |
| Ukraine | DTP | $14,591,768.20 | $613,391,092.98 | $41.04 | $731,618,244.30 | $49.14 | $5,218.39 | $70.65 |
| Ukraine | Haemophilus influenzae type b | $5,077,608.22 | $66,885,623.07 | $12.17 | $124,699,094.98 | $23.56 | $10,733.54 | $125.45 |
| Ukraine | Hepatitis B | $4,944,372.15 | $1,495,449.49 | -$0.70 | $1,759,669,772.14 | $354.89 | $738.27 | $21.92 |
| Ukraine | Hepatitis B Birth Dose | $3,609,719.37 | $15,934,580.18 | $3.41 | $328,616,805.95 | $90.04 | $2,886.27 | $104.95 |
| Ukraine | Human Papillomavirus | $11,046,304.38 | $151,382.51 | -$0.99 | $644,505,390.39 | $57.35 | $4,218.03 | $85.57 |
| Ukraine | Measles | $14,907,736.13 | $1,327,162,856.35 | $88.03 | $3,325,168,252.59 | $222.05 | $1,178.43 | $15.86 |
| Ukraine | Pneumococcal Conjugate Vaccine | $19,835,705.25 | $110,643,610.70 | $4.58 | $33,892,086.33 | $0.71 | $142,956.15 | $1,590.73 |
| Ukraine | Rotavirus | $12,581,199.61 | $1,777,117.97 | -$0.86 | $3,760,165.33 | -$0.70 | $827,145.21 | $6,755.67 |
| Ukraine | Rubella | $6,305,599.60 | $58,716,054.72 | $8.31 | $158,283,466.78 | $24.10 | $10,434.47 | $144.33 |
| Uzbekistan | DTP | $29,761,048.43 | $2,079,576,998.10 | $68.88 | $2,239,131,883.83 | $74.24 | $1,566.68 | $21.79 |
| Uzbekistan | Haemophilus influenzae type b | $9,896,195.51 | $450,222,797.26 | $44.49 | $1,247,433,929.47 | $125.05 | $936.71 | $12.74 |
| Uzbekistan | Hepatitis B | $9,876,071.69 | $6,810,890.84 | -$0.31 | $5,476,721,041.32 | $553.54 | $212.91 | $4.81 |
| Uzbekistan | Hepatitis B Birth Dose | $9,739,873.92 | $37,031,576.49 | $2.80 | $712,166,450.89 | $72.12 | $1,614.95 | $59.90 |
| Uzbekistan | Human Papillomavirus | $43,130,947.99 | $67,432,479.23 | $0.56 | $2,762,847,470.69 | $63.06 | $1,846.08 | $35.30 |
| Uzbekistan | Measles | $30,759,414.01 | $2,214,114,399.23 | $70.98 | $5,267,238,729.49 | $170.24 | $689.42 | $9.80 |
| Uzbekistan | Pneumococcal Conjugate Vaccine | $72,681,138.17 | $729,593,863.48 | $9.04 | $1,057,111,599.33 | $13.54 | $8,118.58 | $109.73 |
| Uzbekistan | Rotavirus | $28,350,673.36 | $45,481,592.82 | $0.60 | $88,839,343.64 | $2.13 | $37,860.24 | $498.56 |
| Uzbekistan | Rubella | $11,141,346.73 | $182,219,092.44 | $15.36 | $529,120,733.28 | $46.49 | $2,478.74 | $29.86 |
| Uzbekistan | Typhoid Conjugate Vaccine | $45,981,500.92 | $101,194,889.51 | $1.20 | $186,366,826.66 | $3.05 | $29,438.27 | $685.35 |
| Vanuatu | DTP | $1,027,000.92 | $79,910,434.73 | $76.81 | $84,631,355.32 | $81.41 | $1,860.78 | $26.12 |
| Vanuatu | Haemophilus influenzae type b | $364,471.32 | $3,661,016.91 | $9.04 | $8,077,621.34 | $21.16 | $6,906.10 | $93.86 |
| Vanuatu | Hepatitis B | $341,424.60 | $154,902.59 | -$0.55 | $165,498,733.33 | $483.73 | $316.57 | $10.24 |
| Vanuatu | Hepatitis B Birth Dose | $350,357.68 | $1,715,960.69 | $3.90 | $35,146,558.52 | $99.32 | $1,532.04 | $57.87 |
| Vanuatu | Human Papillomavirus | $285,318.00 | $604,646.45 | $1.12 | $22,046,069.79 | $76.27 | $1,948.75 | $44.63 |
| Vanuatu | Measles | $697,223.99 | $53,533,021.01 | $75.78 | $132,643,261.30 | $189.24 | $800.95 | $11.15 |
| Vanuatu | Pneumococcal Conjugate Vaccine | $1,810,701.94 | $18,997,337.38 | $9.49 | $6,321,945.35 | $2.49 | $43,416.44 | $589.17 |
| Vanuatu | Rotavirus | $1,202,516.20 | $1,252,343.28 | $0.04 | $2,787,093.64 | $1.32 | $65,477.77 | $1,057.54 |
| Vanuatu | Rubella | $250,060.89 | $2,292,931.64 | $8.17 | $7,898,682.07 | $30.59 | $4,647.08 | $59.99 |
| Vanuatu | Typhoid Conjugate Vaccine | $717,626.04 | $2,453,290.35 | $2.42 | $5,452,224.96 | $6.60 | $19,490.87 | $684.87 |
| Venezuela, RB | DTP | $25,252,706.51 | $3,394,970,503.49 | $133.44 | $1,370,732,896.84 | $53.28 | $5,689.20 | $78.57 |
| Venezuela, RB | Haemophilus influenzae type b | $8,031,849.04 | $389,116,500.81 | $47.45 | $325,301,523.83 | $39.50 | $7,648.34 | $100.06 |
| Venezuela, RB | Hepatitis B | $8,536,733.16 | $2,767,350.83 | -$0.68 | $1,425,203,677.63 | $165.95 | $1,850.18 | $71.49 |
| Venezuela, RB | Hepatitis B Birth Dose | $7,068,877.44 | $20,406,337.55 | $1.89 | $241,763,362.11 | $33.20 | $8,973.50 | $362.07 |
| Venezuela, RB | Human Papillomavirus | $33,216,617.38 | $389,351,003.80 | $10.72 | $5,987,505,534.10 | $179.26 | $1,685.43 | $26.93 |
| Venezuela, RB | Measles | $32,993,743.21 | $20,025,433,777.88 | $605.95 | $19,918,492,369.91 | $602.71 | $513.29 | $7.09 |
| Venezuela, RB | Pneumococcal Conjugate Vaccine | $64,428,344.26 | $572,675,691.43 | $7.89 | $162,431,953.70 | $1.52 | $116,490.89 | $1,529.52 |
| Venezuela, RB | Rotavirus | $41,182,412.45 | $148,979,083.13 | $2.62 | $115,388,347.68 | $1.80 | $106,747.62 | $1,491.41 |
| Venezuela, RB | Rubella | $12,433,054.85 | $394,059,929.22 | $30.69 | $439,937,101.30 | $34.38 | $8,838.36 | $131.51 |
| Venezuela, RB | Typhoid Conjugate Vaccine | $81,050,149.19 | $131,684,886.21 | $0.62 | $124,444,768.26 | $0.54 | $199,171.31 | $6,317.65 |
| Venezuela, RB | Yellow Fever | $34,440,133.39 | $10,460,726.34 | -$0.70 | $5,205,032,920.13 | $150.13 | $2,037.62 | $50.15 |
| Vietnam | DTP | $177,891,538.39 | $5,971,411,228.35 | $32.57 | $6,996,766,545.86 | $38.33 | $5,980.99 | $80.36 |
| Vietnam | Haemophilus influenzae type b | $58,714,907.14 | $401,243,710.41 | $5.83 | $990,411,776.14 | $15.87 | $13,959.83 | $175.61 |
| Vietnam | Hepatitis B | $58,309,347.83 | $14,487,541.85 | -$0.75 | $30,638,982,931.71 | $524.46 | $448.14 | $12.86 |
| Vietnam | Hepatitis B Birth Dose | $52,285,575.34 | $312,153,837.69 | $4.97 | $7,380,090,470.09 | $140.15 | $1,665.25 | $55.45 |
| Vietnam | Human Papillomavirus | $73,518,496.26 | $50,542,162.77 | -$0.31 | $2,792,057,875.81 | $36.98 | $6,538.76 | $127.00 |
| Vietnam | Japanese Encephalitis | $101,960,341.64 | $1,092,043,661.48 | $9.71 | $1,871,185,276.68 | $17.35 | $12,800.22 | $125.87 |
| Vietnam | Measles | $209,725,662.11 | $7,179,364,870.03 | $33.23 | $19,016,897,888.88 | $89.68 | $2,587.86 | $34.72 |
| Vietnam | Pneumococcal Conjugate Vaccine | $157,844,785.57 | $437,145,929.43 | $1.77 | $667,253,045.37 | $3.23 | $58,673.06 | $738.10 |
| Vietnam | Rotavirus | $177,878,370.74 | $92,844,322.01 | -$0.48 | $209,699,839.08 | $0.18 | $210,389.51 | $2,638.72 |
| Vietnam | Rubella | $45,061,764.23 | $250,005,879.89 | $4.55 | $886,793,642.26 | $18.68 | $11,929.61 | $156.59 |
| West Bank and Gaza | Haemophilus influenzae type b | $4,445,037.67 | $36,991,722.17 | $7.32 | $16,936,174.82 | $2.81 | $29,536.33 | $373.14 |
| West Bank and Gaza | Hepatitis B | $4,667,912.26 | $715,442.51 | -$0.85 | $412,618,885.43 | $87.39 | $1,265.72 | $36.85 |
| West Bank and Gaza | Hepatitis B Birth Dose | $4,476,009.68 | $6,320,065.12 | $0.41 | $91,665,618.05 | $19.48 | $5,482.50 | $216.75 |
| West Bank and Gaza | Human Papillomavirus | $1,361,938.26 | $4,256,709.53 | $2.13 | $53,946,041.41 | $38.61 | $2,382.20 | $44.37 |
| West Bank and Gaza | Measles | $10,669,165.30 | $850,789,944.07 | $78.74 | $1,192,715,419.22 | $110.79 | $1,003.36 | $13.41 |
| West Bank and Gaza | Pneumococcal Conjugate Vaccine | $31,912,874.35 | $650,927,893.12 | $19.40 | $21,602,953.84 | -$0.32 | $166,311.92 | $2,137.75 |
| West Bank and Gaza | Rotavirus | $16,216,440.49 | $10,793,921.05 | -$0.33 | $5,992,794.40 | -$0.63 | $302,469.83 | $3,436.41 |
| West Bank and Gaza | Rubella | $3,558,237.63 | $15,068,560.14 | $3.23 | $32,374,519.97 | $8.10 | $12,314.04 | $178.91 |
| Yemen | Cholera | $54,182,255.36 | $161,457,242.94 | $1.98 | $36,337,590.64 | -$0.33 | $15,243.76 | $366.42 |
| Yemen | DTP | $47,902,338.58 | $922,049,240.84 | $18.25 | $299,609,487.39 | $5.25 | $1,783.68 | $26.04 |
| Yemen | Haemophilus influenzae type b | $13,186,948.45 | $346,912,223.25 | $25.31 | $272,638,165.58 | $19.67 | $532.51 | $7.75 |
| Yemen | Hepatitis B | $13,186,948.45 | $3,373,285.92 | -$0.74 | $354,614,533.67 | $25.89 | $409.41 | $13.47 |
| Yemen | Hepatitis B Birth Dose | $2,950,362.71 | $3,861,554.29 | $0.31 | $24,097,890.38 | $7.17 | $1,219.96 | $57.62 |
| Yemen | Measles | $41,124,612.44 | $3,623,736,363.08 | $87.12 | $2,960,975,959.02 | $71.00 | $152.21 | $2.26 |
| Yemen | Pneumococcal Conjugate Vaccine | $90,201,092.54 | $392,323,265.21 | $3.35 | $221,836,102.00 | $1.46 | $4,521.85 | $65.61 |
| Yemen | Rotavirus | $37,499,365.12 | $131,644,762.96 | $2.51 | $98,871,907.08 | $1.64 | $4,233.98 | $73.08 |
| Yemen | Rubella | $11,481,820.96 | $16,022,303.51 | $0.40 | $19,928,800.41 | $0.74 | $6,386.51 | $113.17 |
| Yemen | Typhoid Conjugate Vaccine | $54,303,950.79 | $495,234,166.87 | $8.12 | $243,146,068.94 | $3.48 | $2,280.73 | $55.51 |
| Zambia | Cholera | $20,097,424.70 | $10,167,593.82 | -$0.49 | $12,281,144.86 | -$0.39 | $63,220.69 | $1,794.32 |
| Zambia | DTP | $70,981,001.92 | $4,039,625,086.45 | $55.91 | $2,115,785,223.77 | $28.81 | $1,292.93 | $19.67 |
| Zambia | Haemophilus influenzae type b | $23,331,049.64 | $531,294,622.32 | $21.77 | $676,616,920.61 | $28.00 | $1,329.20 | $20.93 |
| Zambia | Hepatitis B | $23,331,049.64 | $5,169,364.94 | -$0.78 | $1,531,937,221.10 | $64.66 | $587.07 | $21.12 |
| Zambia | Hepatitis B Birth Dose | $5,569,189.74 | $18,298,616.08 | $2.29 | $132,269,312.41 | $22.75 | $1,601.10 | $74.47 |
| Zambia | Human Papillomavirus | $22,686,536.30 | $556,242,785.19 | $23.52 | $5,649,826,754.02 | $248.04 | $156.19 | $2.92 |
| Zambia | Measles | $58,113,359.88 | $2,642,832,358.11 | $44.48 | $3,428,664,395.72 | $58.00 | $653.13 | $10.65 |
| Zambia | Pneumococcal Conjugate Vaccine | $126,929,866.50 | $612,244,923.65 | $3.82 | $574,226,307.19 | $3.52 | $8,519.91 | $127.09 |
| Zambia | Rotavirus | $66,802,015.99 | $155,581,687.06 | $1.33 | $196,112,475.77 | $1.94 | $13,108.24 | $230.22 |
| Zambia | Rubella | $20,901,495.08 | $129,756,550.26 | $5.21 | $234,811,224.80 | $10.23 | $3,420.52 | $41.86 |
| Zambia | Typhoid Conjugate Vaccine | $61,766,409.08 | $263,221,761.07 | $3.26 | $304,725,344.20 | $3.93 | $7,798.49 | $190.30 |
| Zambia | Yellow Fever | $21,740,299.88 | $821,621.75 | -$0.96 | $106,495,927.43 | $3.90 | $7,798.86 | $228.88 |
| Zimbabwe | Cholera | $9,430,471.71 | $5,814,647.91 | -$0.38 | $11,116,370.56 | $0.18 | $43,343.64 | $1,181.82 |
| Zimbabwe | DTP | $17,119,714.85 | $2,896,033,539.91 | $168.16 | $2,427,083,742.42 | $140.77 | $364.44 | $5.81 |
| Zimbabwe | Haemophilus influenzae type b | $5,560,780.15 | $187,918,804.37 | $32.79 | $399,918,871.92 | $70.92 | $718.42 | $11.80 |
| Zimbabwe | Hepatitis B | $5,560,780.15 | $2,057,872.94 | -$0.63 | $2,111,348,062.33 | $378.69 | $136.08 | $4.16 |
| Zimbabwe | Hepatitis B Birth Dose | $1,190,990.59 | $6,162,383.58 | $4.17 | $65,208,844.84 | $53.75 | $932.16 | $40.52 |
| Zimbabwe | Human Papillomavirus | $15,538,502.48 | $132,385,350.94 | $7.52 | $2,597,647,358.64 | $166.17 | $308.10 | $6.67 |
| Zimbabwe | Measles | $18,987,537.47 | $1,135,681,395.95 | $58.81 | $2,248,649,044.27 | $117.43 | $436.36 | $7.55 |
| Zimbabwe | Pneumococcal Conjugate Vaccine | $48,682,561.54 | $229,375,365.94 | $3.71 | $401,248,183.69 | $7.24 | $6,268.97 | $99.46 |
| Zimbabwe | Rotavirus | $17,477,785.55 | $86,655,154.60 | $3.96 | $190,287,191.85 | $9.89 | $4,739.15 | $90.35 |
| Zimbabwe | Rubella | $7,899,780.61 | $30,443,077.26 | $2.85 | $89,920,323.52 | $10.38 | $4,547.87 | $62.54 |
| Zimbabwe | Typhoid Conjugate Vaccine | $32,318,019.89 | $96,242,204.15 | $1.98 | $188,684,181.57 | $4.84 | $8,763.71 | $212.95 |

**Table 13.3 Total Cost, COI, VSL, ROI, and Unit Costs among 117 LMICs from 2021 to 2030 by Vaccine by WHO region**

| Region | Antigen | Total_Cost | Total_COI | ROI_COI | Total_VSL | ROI_VSL | CostperDeath | CostperDALY |
| --- | --- | --- | --- | --- | --- | --- | --- | --- |
| AFRO | Cholera | $2,052,392,750.00 | $431,607,780.18 | -$0.79 | $588,976,934.94 | -$0.71 | $120,099.09 | $4,078.70 |
| AFRO | DTP | $2,082,208,519.17 | $176,117,532,548.48 | $83.58 | $123,287,006,797.25 | $58.21 | $990.44 | $15.83 |
| AFRO | Haemophilus influenzae type b | $678,196,790.26 | $31,628,464,297.44 | $45.64 | $53,934,412,831.73 | $78.53 | $584.85 | $9.25 |
| AFRO | Hepatitis B | $680,549,427.91 | $321,952,206.68 | -$0.53 | $156,428,008,484.26 | $228.86 | $226.87 | $7.16 |
| AFRO | Hepatitis B Birth Dose | $313,227,430.27 | $1,722,649,040.72 | $4.50 | $19,696,498,264.97 | $61.88 | $1,062.92 | $48.16 |
| AFRO | Human Papillomavirus | $1,203,334,546.82 | $6,918,130,703.74 | $4.75 | $104,007,701,657.85 | $85.43 | $533.07 | $12.80 |
| AFRO | Malaria | $1,989,758,718.86 | $6,780,066,050.21 | $2.41 | $5,859,821,685.06 | $1.94 | $11,785.71 | $148.10 |
| AFRO | Measles | $2,983,938,934.98 | $282,972,822,811.06 | $93.83 | $481,983,718,494.57 | $160.53 | $293.21 | $4.74 |
| AFRO | Meningococcal A | $567,929,308.50 | $1,582,339,968.35 | $1.79 | $2,559,654,258.56 | $3.51 | $7,752.92 | $123.75 |
| AFRO | Meningococcal C, W, Y, and X | $396,127,838.13 | $257,096,562.57 | -$0.35 | $472,507,870.24 | $0.19 | $20,965.86 | $328.24 |
| AFRO | Pneumococcal Conjugate Vaccine | $4,575,113,184.11 | $32,346,244,015.86 | $6.07 | $45,058,353,948.70 | $8.85 | $4,784.82 | $74.27 |
| AFRO | Rotavirus | $2,271,155,805.87 | $12,018,658,812.33 | $4.29 | $19,064,106,320.21 | $7.39 | $5,289.98 | $108.05 |
| AFRO | Rubella | $535,557,754.15 | $7,077,751,535.85 | $12.22 | $15,492,368,103.06 | $27.93 | $1,736.96 | $21.03 |
| AFRO | Typhoid Conjugate Vaccine | $3,224,395,726.03 | $31,088,514,882.15 | $8.64 | $43,202,895,623.63 | $12.40 | $3,559.32 | $97.84 |
| AFRO | Yellow Fever | $1,722,055,574.50 | $336,263,594.28 | -$0.80 | $60,030,498,182.33 | $33.86 | $1,294.90 | $33.49 |
| AMRO | Cholera | $13,250,395.77 | $39,351,167.12 | $1.97 | $38,939,227.13 | $1.94 | $13,906.29 | $660.39 |
| AMRO | DTP | $319,690,137.69 | $21,785,988,167.59 | $67.15 | $29,740,099,113.21 | $92.03 | $3,982.14 | $55.29 |
| AMRO | Haemophilus influenzae type b | $104,627,322.62 | $2,695,686,185.88 | $24.76 | $7,730,878,180.55 | $72.89 | $4,123.72 | $55.40 |
| AMRO | Hepatitis B | $102,960,207.88 | $16,039,532.60 | -$0.84 | $17,315,835,764.46 | $167.18 | $2,719.79 | $89.41 |
| AMRO | Hepatitis B Birth Dose | $85,385,645.14 | $97,731,023.02 | $0.14 | $4,267,865,236.45 | $48.98 | $10,203.97 | $360.67 |
| AMRO | Human Papillomavirus | $243,256,863.63 | $1,294,702,783.22 | $4.32 | $60,383,729,425.72 | $247.23 | $1,725.85 | $33.48 |
| AMRO | Measles | $373,840,146.16 | $65,896,007,179.29 | $175.27 | $202,201,088,006.79 | $539.88 | $749.99 | $10.37 |
| AMRO | Pneumococcal Conjugate Vaccine | $1,082,440,597.42 | $5,316,870,842.23 | $3.91 | $7,478,424,690.64 | $5.91 | $42,403.37 | $561.22 |
| AMRO | Rotavirus | $660,015,793.29 | $802,586,030.64 | $0.22 | $1,703,981,046.10 | $1.58 | $116,785.43 | $1,728.58 |
| AMRO | Rubella | $105,893,369.41 | $1,297,514,008.30 | $11.25 | $4,704,706,375.37 | $43.43 | $11,109.57 | $167.38 |
| AMRO | Typhoid Conjugate Vaccine | $315,637,186.09 | $969,404,449.42 | $2.07 | $2,364,374,093.78 | $6.49 | $43,078.78 | $1,297.84 |
| AMRO | Yellow Fever | $114,375,634.11 | $64,714,327.09 | -$0.43 | $15,492,119,505.16 | $134.45 | $2,884.04 | $67.08 |
| EMRO | Cholera | $650,499,540.44 | $207,276,683.72 | -$0.68 | $107,233,396.89 | -$0.84 | $88,341.60 | $2,297.20 |
| EMRO | DTP | $968,562,682.49 | $70,397,631,329.62 | $71.68 | $49,192,455,727.88 | $49.79 | $1,381.11 | $20.29 |
| EMRO | Haemophilus influenzae type b | $316,174,381.57 | $11,357,643,136.91 | $34.92 | $17,509,944,490.54 | $54.38 | $888.73 | $12.79 |
| EMRO | Hepatitis B | $320,806,933.28 | $92,867,867.16 | -$0.71 | $56,944,894,574.09 | $176.51 | $433.00 | $14.39 |
| EMRO | Hepatitis B Birth Dose | $214,628,112.95 | $515,864,097.03 | $1.40 | $8,018,009,672.68 | $36.36 | $2,125.29 | $94.39 |
| EMRO | Human Papillomavirus | $545,485,065.70 | $1,177,312,300.76 | $1.16 | $27,045,102,466.76 | $48.58 | $2,729.94 | $44.22 |
| EMRO | Japanese Encephalitis | $162,425,140.67 | $61,277,839.77 | -$0.62 | $80,536,379.87 | -$0.50 | $83,230.44 | $1,124.10 |
| EMRO | Malaria | $104,542,552.12 | $511,137,718.69 | $3.89 | $137,290,507.55 | $0.31 | $13,337.76 | $199.86 |
| EMRO | Measles | $1,233,241,426.69 | $135,393,875,729.90 | $108.79 | $250,845,445,952.39 | $202.40 | $312.95 | $4.62 |
| EMRO | Meningococcal A | $21,786,456.45 | $102,061,891.62 | $3.68 | $89,449,437.70 | $3.11 | $5,056.07 | $83.57 |
| EMRO | Pneumococcal Conjugate Vaccine | $1,710,468,446.02 | $16,090,648,281.69 | $8.41 | $12,722,191,980.63 | $6.44 | $5,939.08 | $84.82 |
| EMRO | Rotavirus | $947,449,258.99 | $2,227,355,937.30 | $1.35 | $3,026,338,230.94 | $2.19 | $14,208.59 | $228.95 |
| EMRO | Rubella | $286,558,011.03 | $2,032,999,515.38 | $6.09 | $4,705,613,505.69 | $15.42 | $3,686.62 | $50.51 |
| EMRO | Typhoid Conjugate Vaccine | $580,699,366.53 | $1,292,120,211.95 | $1.23 | $877,741,775.28 | $0.51 | $12,079.98 | $289.69 |
| EMRO | Yellow Fever | $29,904,432.30 | $20,439,551.75 | -$0.32 | $2,077,899,989.62 | $68.48 | $277.67 | $8.35 |
| EURO | DTP | $127,418,182.87 | $7,461,113,856.46 | $57.56 | $11,659,548,034.72 | $90.51 | $2,918.10 | $40.54 |
| EURO | Haemophilus influenzae type b | $42,346,249.40 | $1,373,559,623.20 | $31.44 | $5,447,207,218.51 | $127.63 | $1,749.21 | $23.81 |
| EURO | Hepatitis B | $42,570,106.92 | $22,549,827.96 | -$0.47 | $28,478,449,579.11 | $667.98 | $406.23 | $10.21 |
| EURO | Hepatitis B Birth Dose | $42,022,036.93 | $204,368,081.93 | $3.86 | $5,846,927,236.51 | $138.14 | $2,346.56 | $88.04 |
| EURO | Human Papillomavirus | $122,271,296.47 | $311,442,069.41 | $1.55 | $25,342,083,561.35 | $206.26 | $1,406.26 | $23.20 |
| EURO | Measles | $117,425,343.00 | $9,943,737,469.88 | $83.68 | $35,828,092,208.72 | $304.11 | $1,009.76 | $14.10 |
| EURO | Pneumococcal Conjugate Vaccine | $246,483,493.61 | $2,590,244,596.58 | $9.51 | $4,459,355,529.19 | $17.09 | $13,207.62 | $178.60 |
| EURO | Rotavirus | $122,012,166.28 | $162,632,103.26 | $0.33 | $420,529,520.77 | $2.45 | $42,430.09 | $620.37 |
| EURO | Rubella | $41,558,073.70 | $502,582,570.24 | $11.09 | $1,899,244,942.37 | $44.70 | $4,997.81 | $63.31 |
| EURO | Typhoid Conjugate Vaccine | $65,416,491.42 | $111,022,919.28 | $0.70 | $204,307,037.03 | $2.12 | $40,958.21 | $938.08 |
| SEARO | Cholera | $3,590,505,993.25 | $3,857,996,567.87 | $0.07 | $7,612,743,005.94 | $1.12 | $50,991.81 | $1,133.60 |
| SEARO | DTP | $1,572,326,340.66 | $289,627,130,048.49 | $183.20 | $281,247,591,216.49 | $177.87 | $729.18 | $10.18 |
| SEARO | Haemophilus influenzae type b | $517,917,654.30 | $29,797,576,092.66 | $56.53 | $63,332,192,170.30 | $121.28 | $923.19 | $12.56 |
| SEARO | Hepatitis B | $521,013,803.09 | $270,222,080.53 | -$0.48 | $261,043,825,837.96 | $500.03 | $295.67 | $8.46 |
| SEARO | Hepatitis B Birth Dose | $319,095,735.59 | $1,652,437,936.36 | $4.18 | $29,858,280,435.06 | $92.57 | $1,696.47 | $58.58 |
| SEARO | Human Papillomavirus | $840,464,360.89 | $4,042,823,415.51 | $3.81 | $132,848,051,552.54 | $157.07 | $926.73 | $19.57 |
| SEARO | Japanese Encephalitis | $1,011,851,421.70 | $9,694,608,733.27 | $8.58 | $13,647,229,791.16 | $12.49 | $9,755.45 | $96.94 |
| SEARO | Measles | $1,278,964,179.69 | $246,360,614,738.20 | $191.63 | $580,352,150,867.00 | $452.77 | $268.24 | $3.75 |
| SEARO | Pneumococcal Conjugate Vaccine | $3,062,982,812.59 | $27,830,871,705.81 | $8.09 | $44,133,922,909.54 | $13.41 | $7,448.28 | $100.63 |
| SEARO | Rotavirus | $2,307,484,991.96 | $7,143,890,585.91 | $2.10 | $16,253,154,134.85 | $6.04 | $16,914.44 | $263.58 |
| SEARO | Rubella | $573,397,616.07 | $6,071,509,006.22 | $9.59 | $18,664,209,155.26 | $31.55 | $3,686.96 | $50.44 |
| SEARO | Typhoid Conjugate Vaccine | $902,486,622.58 | $2,785,577,134.62 | $2.09 | $3,879,111,042.85 | $3.30 | $32,681.92 | $949.98 |
| WPRO | Cholera | $81,713,489.09 | $739,272.14 | -$0.99 | $1,465,563.78 | -$0.98 | $11,075,386.38 | $290,897.29 |
| WPRO | DTP | $1,158,428,870.63 | $91,802,516,237.16 | $78.25 | $152,694,326,672.04 | $130.81 | $4,085.64 | $56.08 |
| WPRO | Haemophilus influenzae type b | $273,287,812.09 | $12,725,013,413.03 | $45.56 | $57,695,107,685.88 | $210.11 | $3,661.30 | $46.77 |
| WPRO | Hepatitis B | $384,023,409.41 | $544,326,820.46 | $0.42 | $1,680,122,572,538.19 | $4,374.05 | $225.64 | $6.09 |
| WPRO | Hepatitis B Birth Dose | $361,307,022.85 | $7,721,777,335.41 | $20.37 | $295,839,023,216.29 | $817.80 | $1,182.89 | $39.12 |
| WPRO | Human Papillomavirus | $1,384,221,377.96 | $7,342,171,984.18 | $4.30 | $483,845,844,593.91 | $348.54 | $3,136.92 | $56.79 |
| WPRO | Japanese Encephalitis | $542,336,893.40 | $22,946,350,726.55 | $41.31 | $61,931,497,942.41 | $113.19 | $8,545.28 | $75.69 |
| WPRO | Measles | $1,061,870,449.77 | $232,800,883,824.26 | $218.24 | $1,021,109,089,062.63 | $960.61 | $924.31 | $12.35 |
| WPRO | Pneumococcal Conjugate Vaccine | $1,599,363,835.67 | $25,972,422,357.43 | $15.24 | $55,202,631,770.11 | $33.52 | $23,240.63 | $297.75 |
| WPRO | Rotavirus | $912,075,362.51 | $1,699,451,722.99 | $0.86 | $3,890,976,087.19 | $3.27 | $109,051.36 | $1,702.93 |
| WPRO | Rubella | $354,063,561.02 | $2,108,760,684.43 | $4.96 | $10,936,086,200.74 | $29.89 | $13,314.36 | $187.92 |
| WPRO | Typhoid Conjugate Vaccine | $260,352,063.42 | $2,596,685,826.00 | $8.97 | $4,940,189,743.42 | $17.98 | $7,774.19 | $213.84 |

**Table 13.4 Total Cost, COI, VSL, ROI, and Unit Costs among 117 LMICs from 2021 to 2030 by Vaccine by Support (Ever Gavi-Eligible Countries, PAHO, Non-Gavi Non PAHO)**

| Group | Antigen | Total_Cost | Total_COI | ROI_COI | Total_VSL | ROI_VSL | CostperDeath | CostperDALY |
| --- | --- | --- | --- | --- | --- | --- | --- | --- |
| Ever Gavi-Eligible | Cholera | $5,784,643,288.87 | $4,525,610,818.27 | -$0.22 | $8,322,777,291.41 | $0.44 | $60,423.90 | $1,457.02 |
| Ever Gavi-Eligible | DTP | $4,249,698,569.19 | $479,923,825,390.83 | $111.93 | $406,112,537,284.55 | $94.56 | $884.47 | $13.16 |
| Ever Gavi-Eligible | Haemophilus influenzae type b | $1,381,464,450.79 | $67,575,786,941.86 | $47.92 | $123,908,854,129.56 | $88.69 | $671.74 | $10.02 |
| Ever Gavi-Eligible | Hepatitis B | $1,385,847,585.60 | $583,058,792.02 | -$0.58 | $433,493,492,085.16 | $311.80 | $256.23 | $7.81 |
| Ever Gavi-Eligible | Hepatitis B Birth Dose | $733,762,080.52 | $3,626,391,057.48 | $3.94 | $54,993,176,330.01 | $73.95 | $1,251.65 | $51.08 |
| Ever Gavi-Eligible | Human Papillomavirus | $2,379,088,778.99 | $10,716,709,657.53 | $3.50 | $244,739,996,008.60 | $101.87 | $711.76 | $16.06 |
| Ever Gavi-Eligible | Japanese Encephalitis | $1,264,461,790.16 | $10,428,320,790.32 | $7.25 | $14,656,908,294.64 | $10.59 | $11,085.20 | $110.74 |
| Ever Gavi-Eligible | Malaria | $2,094,301,270.98 | $7,291,203,768.90 | $2.48 | $5,997,112,192.61 | $1.86 | $11,854.56 | $150.04 |
| Ever Gavi-Eligible | Measles | $5,043,969,854.20 | $590,420,751,057.55 | $116.05 | $1,154,308,978,513.69 | $227.85 | $276.08 | $4.23 |
| Ever Gavi-Eligible | Meningococcal A | $589,715,764.94 | $1,684,401,859.97 | $1.86 | $2,649,103,696.26 | $3.49 | $7,603.09 | $121.59 |
| Ever Gavi-Eligible | Meningococcal C, W, Y, and X | $396,127,838.13 | $257,096,562.57 | -$0.35 | $472,507,870.24 | $0.19 | $20,965.86 | $328.24 |
| Ever Gavi-Eligible | Pneumococcal Conjugate Vaccine | $8,691,883,929.35 | $66,074,497,716.50 | $6.60 | $94,016,815,265.91 | $9.82 | $5,279.44 | $77.89 |
| Ever Gavi-Eligible | Rotavirus | $5,110,039,460.90 | $20,047,652,834.86 | $2.92 | $35,733,217,914.80 | $5.99 | $8,174.39 | $152.77 |
| Ever Gavi-Eligible | Rubella | $1,299,809,292.41 | $13,903,105,803.65 | $9.70 | $34,876,389,971.11 | $25.83 | $2,457.17 | $31.30 |
| Ever Gavi-Eligible | Typhoid Conjugate Vaccine | $4,638,707,751.60 | $35,559,820,637.44 | $6.67 | $47,934,428,090.39 | $9.33 | $4,652.28 | $127.90 |
| Ever Gavi-Eligible | Yellow Fever | $1,751,960,006.79 | $356,703,146.03 | -$0.80 | $62,108,398,171.95 | $34.45 | $1,218.69 | $31.86 |
| Non-Gavi Non-PAHO | Cholera | $603,718,879.66 | $11,360,652.75 | -$0.98 | $26,580,837.26 | -$0.96 | $6,571,463.64 | $155,222.06 |
| Non-Gavi Non-PAHO | DTP | $1,753,545,036.86 | $161,165,245,350.46 | $90.91 | $222,796,982,689.80 | $126.06 | $3,389.73 | $47.38 |
| Non-Gavi Non-PAHO | Haemophilus influenzae type b | $473,359,173.35 | $19,961,801,472.27 | $41.17 | $76,338,295,224.57 | $160.27 | $3,621.02 | $47.98 |
| Non-Gavi Non-PAHO | Hepatitis B | $590,127,008.42 | $669,884,384.58 | $0.14 | $1,754,825,772,410.84 | $2,972.64 | $309.02 | $8.55 |
| Non-Gavi Non-PAHO | Hepatitis B Birth Dose | $536,022,281.50 | $8,203,946,445.87 | $14.31 | $305,745,217,056.82 | $569.40 | $1,661.20 | $55.72 |
| Non-Gavi Non-PAHO | Human Papillomavirus | $1,767,168,690.62 | $9,260,800,756.26 | $4.24 | $547,217,184,387.23 | $308.66 | $2,986.07 | $53.59 |
| Non-Gavi Non-PAHO | Japanese Encephalitis | $452,151,665.61 | $22,273,916,509.27 | $48.26 | $61,002,355,818.81 | $133.92 | $8,210.21 | $71.44 |
| Non-Gavi Non-PAHO | Measles | $1,710,783,923.00 | $325,548,963,063.42 | $189.29 | $1,272,127,067,268.41 | $742.59 | $847.69 | $11.52 |
| Non-Gavi Non-PAHO | Pneumococcal Conjugate Vaccine | $2,657,225,008.20 | $39,728,927,557.81 | $13.95 | $69,809,453,226.12 | $25.27 | $24,310.89 | $320.45 |
| Non-Gavi Non-PAHO | Rotavirus | $1,540,938,601.26 | $3,349,353,421.73 | $1.17 | $7,353,573,170.78 | $3.77 | $74,379.79 | $1,149.64 |
| Non-Gavi Non-PAHO | Rubella | $514,410,147.34 | $3,971,691,098.50 | $6.72 | $17,935,391,704.41 | $33.87 | $10,613.53 | $143.46 |
| Non-Gavi Non-PAHO | Typhoid Conjugate Vaccine | $449,677,735.86 | $2,567,322,117.12 | $4.71 | $5,717,447,350.98 | $11.71 | $19,826.90 | $439.35 |
| PAHO | DTP | $225,391,127.46 | $16,102,841,446.53 | $70.44 | $18,911,507,587.25 | $82.91 | $4,978.40 | $66.34 |
| PAHO | Haemophilus influenzae type b | $77,726,586.09 | $2,040,354,334.99 | $25.25 | $5,402,593,223.37 | $68.51 | $5,829.44 | $74.71 |
| PAHO | Hepatitis B | $75,949,294.45 | $15,015,158.80 | -$0.80 | $12,014,322,282.08 | $157.19 | $2,614.98 | $86.17 |
| PAHO | Hepatitis B Birth Dose | $65,881,621.70 | $84,490,011.12 | $0.28 | $2,788,210,675.13 | $41.32 | $10,011.60 | $346.73 |
| PAHO | Human Papillomavirus | $192,776,041.86 | $1,109,072,843.02 | $4.75 | $41,515,332,862.29 | $214.36 | $1,949.19 | $37.83 |
| PAHO | Measles | $294,526,703.09 | $57,398,227,631.63 | $193.88 | $145,883,538,810.00 | $494.32 | $815.83 | $11.03 |
| PAHO | Pneumococcal Conjugate Vaccine | $927,743,431.86 | $4,343,876,525.30 | $3.68 | $5,228,612,336.79 | $4.64 | $72,765.54 | $922.72 |
| PAHO | Rotavirus | $569,215,316.73 | $657,568,935.82 | $0.16 | $1,272,294,254.47 | $1.24 | $163,564.79 | $2,412.40 |
| PAHO | Rubella | $82,808,945.63 | $1,216,320,418.27 | $13.69 | $3,590,446,606.98 | $42.36 | $9,666.79 | $144.69 |
| PAHO | Typhoid Conjugate Vaccine | $260,601,968.61 | $716,182,668.86 | $1.75 | $1,816,743,874.62 | $5.97 | $61,509.28 | $1,754.49 |
| PAHO | Yellow Fever | $114,375,634.11 | $64,714,327.09 | -$0.43 | $15,492,119,505.16 | $134.45 | $2,884.04 | $67.08 |

1. Ding D, Kilgore PE, Clemens JD, Wei L, Zhi-Yi X (2003) Cost-effectiveness of routine immunization to control Japanese encephalitis in Shanghai, China. Bull World Health Organ 81: 334-342.
2. Liu W, Clemens JD, Kari K, Xu ZY (2008) Cost-effectiveness of Japanese encephalitis (JE) immunization in Bali, Indonesia. Vaccine 26: 4456-4460.
3. Touch S, Suraratdecha C, Samnang C, Heng S, Gazley L, et al. (2010) A cost-effectiveness analysis of Japanese encephalitis vaccine in Cambodia. Vaccine 28: 4593-4599.
4. Yin Z, Beeler Asay GR, Zhang L, Li Y, Zuo S, et al. (2012) An economic evaluation of the use of Japanese encephalitis vaccine in the expanded program of immunization of Guizhou province, China. Vaccine 30: 5569-5577.
5. Buchanan R, Bonthius DJ (2012) Measles virus and associated central nervous system sequelae. Semin Pediatr Neurol 19: 107-114.
6. [15]	Ramakrishnan M, Ulland AJ, Steinhardt LC, Moisi JC, Were F, et al. (2009) Sequelae due to bacterial meningitis among African children: a systematic literature review. BMC Med 7: 47.
7. [16]	Edmond K, Clark A, Korczak VS, Sanderson C, Griffiths UK, et al. (2010) Global and regional risk of disabling sequelae from bacterial meningitis: a systematic review and meta-analysis. Lancet Infect Dis 10: 317-328.
8. Edmond K, Scott S, Korczak V, Ward C, Sanderson C, et al. (2012) Long term sequelae from childhood pneumonia; systematic review and meta-analysis. PLoS One 7: e31239.
9. ICAN, 2018
10. Portnoy A, Vaughan K, Clarke-Deelder E, et al. Producing Standardized Country-Level Immunization Delivery Unit Cost Estimates. Pharmacoeconomics. 2020;38(9):995-1005. doi:10.1007/S40273-020-00930-6
11. Sim SY, Watts E, Constenla D, Brenzel L, Patenaud BN. Return on investment from immunization against 10 pathogens in 94 low-and middle-income countries, 2011–30. *Health Aff*. Published online 2020. doi:10.1377/hlthaff.2020.00103
12. Sim SY, Watts E, Constenla D, Huang S, Brenzel L, Patenaude BN. Costs of Immunization Programs for 10 Vaccines in 94 Low- and Middle-Income Countries From 2011 to 2030. Value in Health. 2021;24(1):70-77. doi:10.1016/J.JVAL.2020.07.010
13. (Gandhi et al. 2013)
14. https://www.who.int/data/gho/data/themes/topics/topic-details/GHO/healthy-life-expectancy-(hale)
15. https://www.healthdata.org/research-analysis/library/global-burden-disease-2021-findings-gbd-2021-study
16. <https://www.healthdata.org/gbd/methods-appendices-2021>
17. Truelove SA, Keegan LT, Moss WJ, Chaisson LH, Macher E, Azman AS, Lessler J. Clinical and Epidemiological Aspects of Diphtheria: A Systematic Review and Pooled Analysis. Clin Infect Dis. 2020 Jun 24;71(1):89-97. doi: 10.1093/cid/ciz808. PMID: 31425581; PMCID: PMC7312233.
